# Heritability enrichment testing for individual regulatory elements and small SNP sets

**DOI:** 10.64898/2026.12.08.26370002

**Authors:** Kipper Fletez-Brant, Jihoon Choi, Jason Xu, Tushar Bhangale

## Abstract

Heritability (*h*^2^) enrichment analyses are a staple of modern complex trait genetics. Despite the success of these approaches in genome-wide analyses, small annotations pose challenges to standard tools such as stratified linkage disequilibrium (LD) score regression (S-LDSC) and related variance-component methods: their standard errors become unreliable when an annotation contains few variants, and their variance components are not identifiable from one or a few SNPs. While per-SNP *h*^2^ can be computed from causal effect size estimates produced by genome-wide Bayesian fine-mapping methods such as SBayesRC, assessing its significance remains unexplored. Here we introduce THETA (Testing Heritability Enrichment in Targeted Annotations) to address these challenges. From SNPs that fine-mapping identifies as confidently null, THETA uses machine learning to learn the null distribution of per-SNP *h*^2^ conditional on each SNP’s genomic features; each SNP is then tested against its own feature-matched null, and SNP-level *p*-values are combined to test arbitrary SNP sets. THETA exhibits excellent calibration and power under a variety of simulated genetic architectures and polygenicities. We demonstrate the versatility of THETA by studying the cell type- and locus-specific heritability of multiple sclerosis (MS). Across 76 epigenomic datasets, we discover 728 individual, cell type-specific single-cell assay for transposase-accessible chromatin with sequencing (scATAC-seq) peak intervals with significant heritability enrichment in MS, resolving canonical loci such as *IL2RA* to specific regulatory elements in CD4 T-cell and regulatory T-cell subsets. Applied to gene programs, THETA identifies MS-relevant immune and central nervous system programs, including an immature oligodendrocyte program not detected by S-LDSC or MAGMA, with driver genes enriched for independent International Multiple Sclerosis Genetics Consortium (IMSGC)-prioritized MS genes.

## Introduction

The understanding of complex trait genetics has been greatly accelerated by summary-statistics-based heritability methods, exemplified by stratified linkage disequilibrium (LD) score regression (S-LDSC; Bulik-Sullivan et al. [1] and Finucane et al. [2]). S-LDSC models the *χ*^2^ statistics obtained from marginal association testing in genome-wide association studies (GWAS) as a linear function of the overall LD between a given variant and its neighbors, conditional on the genomic features (or ‘annotations’) that variant overlaps. This powerful framework enables hypothesis testing of the enrichment of *h*^2^ in arbitrary annotations, yielding insights across a variety of domains (e.g., [3, 4, 5, 6, 7, 8, 9, 10]). Extensions to cell-type-specific expression and chromatin accessibility have further enabled tissue- and cell-type prioritization at scale [11, 12]. Despite these successes, Tashman et al. [13] show that S-LDSC’s standard jackknife *p*-values are miscalibrated for annotations with fewer than 0.5% of GWAS variants, inflating type I error due to noisy standard errors. S-LDSC estimates standard errors with a block jackknife over contiguous genomic blocks; when an annotation contains few SNPs, most blocks contain none of them, so the variance estimate is driven by a handful of blocks, is itself highly variable, and is frequently too small, producing test statistics with heavier tails than the reference distribution assumes. Recently, Xue and Zhao [14] have demonstrated that this behavior is theoretically expected as well.

As functional genomics data enable progressively finer-scale hypotheses, the limitations of genome-wide methods have become more pronounced, motivating approaches that directly model local SNP heritability. Classical approaches based on linear mixed models and restricted maximum likelihood (REML), as implemented in tools such as GCTA, estimate variance components using individual-level genotype data and have been applied to chromosomes or smaller regions [15, 16]. However, REML requires access to raw genotypes and becomes computationally burdensome when applied genome-wide across many loci [17]. These limitations are ameliorated by methods that estimate heritability from GWAS summary statistics, enabling broader applicability and reuse of publicly available data.

More localized estimators, such as Heritability Estimator from Summary Statistics (HESS), compute local heritability using GWAS summary statistics and a region-specific LD matrix [18], while likelihood-based approaches such as HEELS approximate REML using only summary data and LD, achieving near-optimal efficiency under the infinitesimal model [19]. Despite methodological advances, these approaches remain variance-component estimators: they treat the SNP effects within a region as draws from a distribution whose variance is the quantity of interest, and estimating that variance stably requires many SNPs and an LD matrix of sufficient rank. When a region contains only one or a few SNPs, the variance component is not well identified and the large-sample approximations underlying its standard errors no longer hold. These methods are therefore not designed to test enrichment in individual variants or in small sets of a few SNPs.

These limitations are particularly relevant in the context of single-cell assay for transposase-accessible chromatin with sequencing (scATAC-seq), where regulatory elements are often narrow and cell-type-specific, frequently overlapping only a handful of common variants. Testing whether a single ATAC-seq peak is enriched for GWAS signal is therefore better posed as a set-based or annotation-based hypothesis test, rather than as an attempt to estimate a local variance component. Existing enrichment frameworks operate at the level of whole annotations rather than individual elements. Permutation- or matching-based methods such as GWAS Analysis of Regulatory or Functional Information Enrichment with LD correction (GARFIELD) and Genomic Regulatory Elements and Gwas Overlap algoRithm (GREGOR) [20, 21] test whether the GWAS hits overlapping a given annotation are enriched relative to matched control SNPs. Hierarchical Bayesian models such as fgwas, PAINTOR, and TORUS [22, 23, 24] learn annotation effects on causal priors across the genome. Set-based association tests such as Multi-marker Analysis of GenoMic Annotation (MAGMA) [25] aggregate marginal association statistics within predefined gene sets. Each of these frameworks requires the annotation to span many variants to achieve stable inference, and none is designed to assign a significance statement to an individual regulatory element such as a single ATAC-seq peak. These considerations call for a new approach specifically designed to test enrichment at the resolution of individual regulatory elements, enabling principled integration of GWAS summary statistics with single-cell epigenomic maps.

To meet this need, we developed THETA (Testing Heritability Enrichment in Targeted Annotations), which tests heritability enrichment in individual regulatory elements and other small SNP sets by comparing the observed heritability of each SNP with a learned, SNP-specific null distribution: the distribution of per-SNP heritability among genome-wide null SNPs with the same genomic features. Unlike variance-component methods, whose null hypothesis concerns an annotation’s share of a jointly estimated *h*^2^, THETA’s null is defined SNP by SNP, so it does not require the tested annotation to contain enough SNPs to identify a variance component. We show that THETA is well calibrated and well powered in simulations of ultra-sparse annotations and, applied to multiple sclerosis, resolves heritability enrichment to individual cell-type-specific regulatory elements and sparse gene programs.

## Results

### Overview of THETA

THETA formulates enrichment as a comparison against a learned, SNP-specific null distribution rather than as estimation of a local variance component (Fig. 1). Starting from GWAS summary statistics, THETA first uses genome-wide fine-mapping to estimate each SNP’s causal effect size and its posterior probability of being causal. From variants that are confidently null, it then learns a data-driven background distribution of per-SNP heritability, conditional on functional priors such as minor allele frequency and fine-mapping annotations. This conditional background model has two components: a neural network that predicts the expected per-SNP signal, and a normalizing flow that models the residual variation, allowing THETA to capture heteroskedasticity without simple parametric assumptions. This learned background distribution is THETA’s null distribution. Formally, let *S* be a target set of one or more SNPs with features {*x_j_*}*_j_*_∈_*_S_*, and let *p*(*h*^2^ | *x*) denote the null distribution learned by THETA. THETA tests the null hypothesis

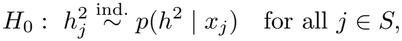

that is, that the SNPs in *S* are no more heritable than genome-wide null SNPs with the same features, against the one-sided alternative that their heritability is enriched. For each SNP, THETA computes an upper-tail 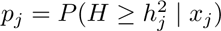 with *H* ∼ *p*(*h*^2^ | *x_j_*), exactly from the conditional distribution function of the learned null (Methods). The set-level *p*-value is obtained by combining the *p_j_*. We evaluate two combination rules: the Cauchy combination test (CCT), which remains valid under dependence among *p*-values and is driven by the smallest *p*-values, and the MinP–CCT–MinP (MCM) rule, which protects against CCT’s sensitivity to large *p*-values [26] (Methods). Because each SNP is tested once against its own null, SNP-level *p*-values can be reused across any number of overlapping annotations, and the cost of testing a set grows only with the inexpensive combination step. THETA can alternatively test an aggregate statistic such as 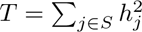 against its joint null by Monte Carlo sampling (Methods), but all results here use the combined SNP-level test. Because the null is modeled genome-wide and conditioned on each SNP’s features, THETA is intended to remain well calibrated for the ultra-sparse annotations that LD-based variance decomposition and annotation-level enrichment tests are not designed to address.

### Calibration and power

We first evaluated THETA’s null calibration in very small SNP sets, as well as its power under different degrees of enrichment. We trained THETA separately on three GWAS spanning a range of genome-wide SNP heritability (GH)—rheumatoid arthritis (RA; low GH, SBayesRC 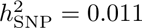 on the observed scale), coronary artery disease (CAD; intermediate GH, 0.047), and lipoprotein(a) (LipoA; high GH, 0.40)—with two independent model replicates per trait (Methods). For each trait we separately evaluated null and enriched simulations. Null target sets were drawn from a held-out partition of real null SNPs not used in training. In enriched simulations, every SNP in a set gained the same amount of heritability Δ, from 10^−12^ to 10^−4^, identical across traits, so that a given Δ is a fixed absolute effect measured against each trait’s own per-SNP background. We evaluated the THETA test in sets of 1 and 10 SNPs, combining the SNP-level *p*-values of 10-SNP sets with both CCT and MCM (Fig. 2a–c), and both combinations in mixtures of 10, 100, and 1,000 SNPs with null fractions ranging from 0 to 1 (Fig. 2d). Under the null, single-SNP *p*-values and CCT-combined 10-SNP *p*-values closely followed the expected uniform distribution across model replicates (Fig. 2a), and empirical rejection rates were near the nominal significance thresholds (5.0–6.2% of single SNPs and 4.3–5.8% of 10-SNP sets at *α* = 0.05; Fig. 2b), indicating that the learned SNP-specific background distribution does not systematically inflate false positives for targeted annotations. MCM was conservative, rejecting 2.3–3.5% of null 10-SNP sets at *α* = 0.05. In larger null sets, CCT became moderately anticonservative (6.1–7.3% at 500 SNPs and 8.0–9.1% at 1,000 SNPs), whereas MCM stayed at 3.4–5.0% and 5.0–6.5%; this motivated our use of MCM for the MS analyses below.

**Fig 1.**
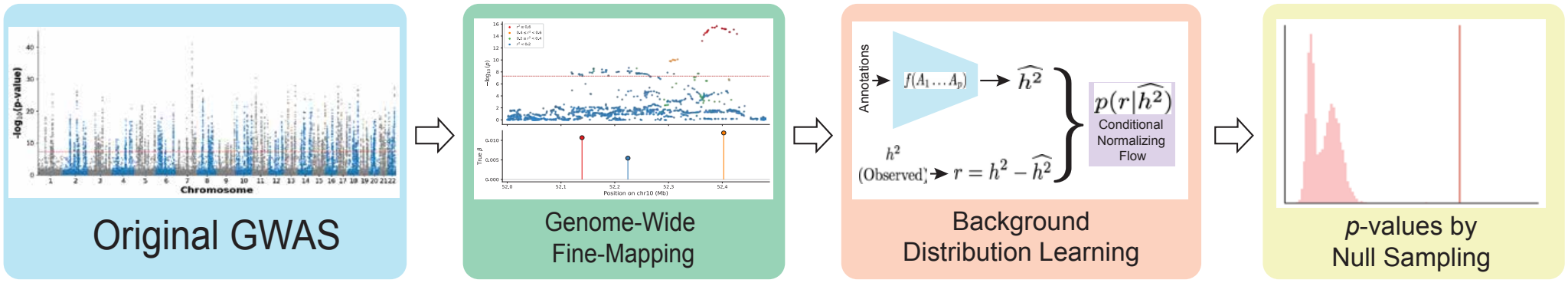
Overview of the THETA workflow. The pipeline begins with GWAS summary statistics (left), which are genome-wide fine-mapped to estimate, for each SNP, its causal effect size and the posterior probability that it is causal. Confidently null SNPs from the fine-mapped results are then used to train a neural network and conditional normalizing flow that model the null distribution of per-SNP heritability, conditional on each SNP’s annotations. Each SNP’s observed heritability is compared with its own learned null to give an exact SNP-level *p*-value, and SNP-level *p*-values are combined to test arbitrary SNP sets.

Power increased with Δ in every trait, and the same added heritability was easier to detect in traits of lower GH: power for single SNPs reached about 50% near Δ = 2 × 10^−9^, 4 × 10^−9^, and 2 × 10^−8^ in the low, intermediate, and high GH traits, respectively (Fig. 2c). With CCT, sets of 10 SNPs reached 50% power at the same or lower Δ than single SNPs; MCM required a similar or up to 1.6-fold larger Δ. THETA can therefore detect small shifts in heritability even when the tested annotations contain only a handful of variants. Furthermore, THETA maintained power across a variety of mixtures of null and non-null SNPs (Fig. 2d), even when only a minority of SNPs are non-null. The two combination rules differed for weak, diffuse signals: for example, at Δ = 10^−9^ in the low GH trait, CCT rejected 81% of all-enriched 1,000-SNP mixtures and MCM 9%, whereas at Δ ≥ 10^−7^ both rules reached full power until nearly all SNPs were null. MCM thus trades sensitivity to diffuse enrichment for calibration in large sets. Together, these simulations support the intended operating regime of THETA: well-calibrated upper-tail tests for ultra-sparse annotations, with increasing sensitivity as either the per-SNP enrichment or the number of informative SNPs increases. Power summaries across combination sizes and per-phenotype power under a range of null–signal mixtures and significance thresholds are provided in Supplementary Figs. S1–S10 (CCT) and S11–S20 (MCM).

**Fig 2.**
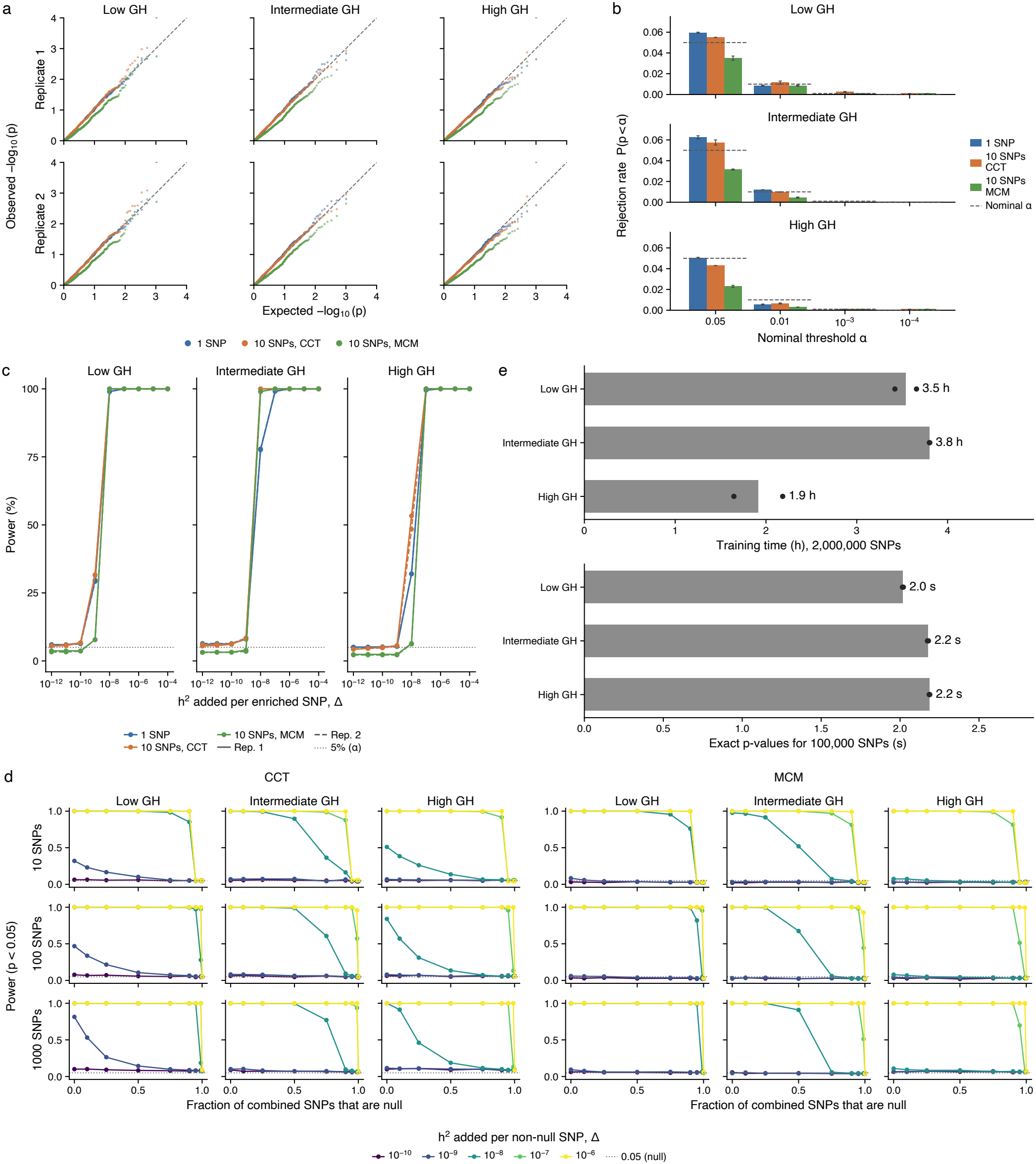
Calibration and power of THETA in simulated sparse annotations. **a–b.** Null simulations were used to demonstrate appropriate calibration of THETA *p*-values across model replicates and varying genome-wide heritability (GH). **a.** Plots of observed versus expected *p*-values. Columns represent simulated traits ordered by GH (RA, CAD, LipoA), rows represent replicates. Colors are single SNPs and 10-SNP sets combined with CCT or MCM. **b.** Fractions of tests (color bars, colored as in a) rejected at different target rejection rates (dashed lines). Standard errors assessed from replicates. Rows represent different simulated traits. **c–d.** Enrichment simulations, in which every non-null SNP gains the same heritability Δ in all traits, highlight THETA’s sensitivity to detect deviations from the null background. **c.** Power, the percentage of simulated annotations with THETA *p <* 0.05, against Δ (log scale). Columns are traits as in (a); colors are as in (a); line styles are model replicates. **d.** Power of the CCT (left) and MCM (right) combinations in mixtures of null SNPs and non-null SNPs; both rules are applied to the same mixtures. Columns: traits ordered by GH. Rows: numbers of SNPs in the mixture. y-axes are fraction of tests rejected, while x-axes reflect the fraction of SNPs which are null. Colors indicate Δ. Every mixture is made of distinct held-out SNPs. **e.** Computational cost on one NVIDIA L40S GPU: wall-clock time to train each THETA model on 2,000,000 SNPs (left) and to compute exact *p*-values for 100,000 SNPs (right; median of three timed runs). Bars are means of the two model replicates; points are replicates. See also Methods and Supplementary Figs. S1–S10.

THETA is also inexpensive to apply: training a model on 2,000,000 SNPs took 1.6–3.8 h on a single NVIDIA L40S GPU, and exact *p*-values for 100,000 SNPs took 2.0–2.2 s (Fig. 2e).

### Aggregated THETA results recapitulate S-LDSC genome-wide findings

As a benchmark for broad cell-type signal, we first analyzed cell-type ATAC-seq annotations with S-LDSC, using cell types from the *cis*-element Atlas (CATLAS; [27]) and a large multiple sclerosis (MS) GWAS [28]. We selected known MS-associated cell types—memory B cells [29], CD4 T lymphocytes [30], and microglia [31]—as well as neuronal and non-MS-associated cell types, and evaluated *h*^2^ enrichment via the S-LDSC joint model. The strongest joint-model enrichments were observed in immune and neuroimmune annotations, including memory B cells, CD4 T lymphocytes, microglia, and additional cell types with more modest enrichment (Fig. 3a). Notably, S-LDSC also declared some biologically implausible annotations significant, including luteal cells and alveolar cap endothelial cells, which have no obvious relationship to MS.

**Fig 3.**
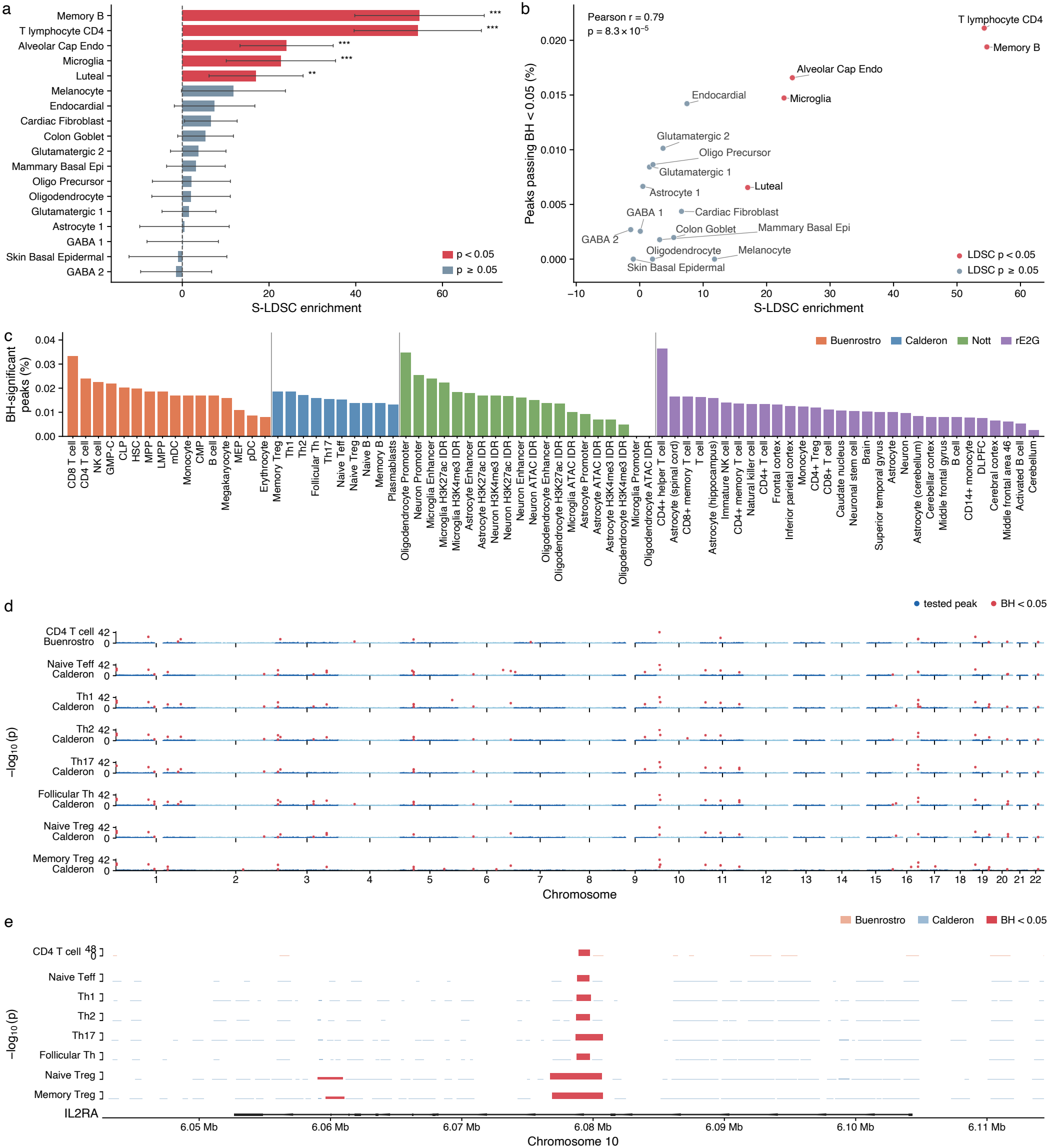
THETA enables genome-wide testing of individual regulatory peaks in MS. Peak *p*-values combine SNP-level *p*-values with MCM; BH correction is applied within each peak set. **a.** S-LDSC enrichment of MS heritability in cell-type ATAC-seq annotations under the joint model, including both MS-relevant immune/neuroimmune annotations and biologically less plausible significant annotations such as luteal cells. **b.** Relationship between S-LDSC enrichment and the proportion of peaks passing THETA BH correction within each cell type. **c.** THETA BH pass rates across 76 external immune and brain epigenomic peak sets from four independent atlases. **d.** Genome-wide peak-level THETA significance tracks for the CD4 T-cell and Treg peak sets with a BH-significant peak at the *IL2RA* locus (all 12 CD4/Treg tracks in Supplementary Fig. S21). **e.** Browser-style view of peak-level THETA signal at the *IL2RA* locus across CD4 and Treg peak sets.

We fine-mapped the MS GWAS using SBayesRC [32] and trained THETA using the resulting causal effects. THETA peak tests in these annotations also identified individually significant peaks (Fig. 3b; 51 of 704,731 peak tests across the 18 cell types passed BH correction within their cell type), indicating that THETA resolves the signal present in the fine-mapped GWAS and annotation set. However, like S-LDSC, THETA does not by itself determine whether an enriched annotation is biologically causal or reflects correlated regulatory architecture or shared genomic features. Across cell types, the proportion of peaks passing Benjamini–Hochberg (BH) false discovery rate (FDR) correction was positively correlated with S-LDSC enrichment in the joint model (Pearson *r* = 0.79, *p* = 8.4 × 10^−5^; Fig. 3b; genome-wide tracks for all 18 cell types in Supplementary Fig. S22), showing that aggregate annotation enrichment as measured by S-LDSC is reflected in fine-scale peak-level signals. With 0–6 significant peaks per cell type, the nearest genes of CATLAS hits were too few to test for enrichment of IMSGC-prioritized MS genes with useful power (Supplementary Fig. S31).

### THETA enables enrichment testing of individual regulatory elements

To further interrogate the cell-type specificity of per-peak *h*^2^ enrichment, we applied the THETA MS model to individual cell-type-specific ATAC-seq peaks from multiple immune and brain cell atlases [33, 34, 35], together with a high-confidence set of putatively gene-linked enhancers from the Encyclopedia of DNA Elements (ENCODE) regulatory element-to-gene (rE2G) models [36], treating each peak as a targeted SNP set. The combined panel comprises 76 external peak sets from four complementary atlases. Sixteen hematopoietic ATAC-seq populations from Buenrostro et al. trace signal along the progenitor-to-mature differentiation hierarchy. Ten stimulation-matched immune subsets from Calderon et al. refine the CATLAS lymphoid lineages into canonical T helper (Th1, Th2, Th17, follicular Th [Tfh]), regulatory T (Treg; naive and memory), B-cell, and plasmablast populations. Twenty brain-cell epigenomic peak sets from Nott et al. comprise ATAC, H3K27ac, H3K4me3, enhancer, and promoter calls across PU1^+^ microglia, NeuN^+^ neurons, Olig2^+^ oligodendrocytes, and LHX2^+^ astrocytes. Finally, 30 ENCODE rE2G biosamples (13 immune, 17 brain) provide candidate enhancers pre-linked to specific target genes.

Across 4,823,520 tested peaks, 728 (0.015%) passed BH correction at 5% FDR within their peak set (a median of 5 per set; range 0–35). THETA identified significant peaks in both immune and brain-related annotations (Fig. 3c), with mean BH pass rates of 0.016% for immune peak sets (*n* = 39) and 0.012% for brain peak sets (*n* = 37). Among brain annotations, within-set pass rates were highest for Oligodendrocyte Promoter (0.035%), Neuron Promoter (0.025%), and Microglia Enhancer and H3K27ac (0.024% and 0.022%). Among immune annotations, pass rates were highest in rE2G CD4^+^ helper T cells (0.036%), Buenrostro CD8 and CD4 T cells (0.033% and 0.024%), and Buenrostro NK cells (0.023%). Merging overlapping significant peaks across all 94 peak sets (the 76 external sets and the 18 CATLAS cell types) gave 94 loci (Supplementary Table S1; every significant peak is listed in Supplementary Data 1). The most widely shared loci, nearest to *VWCE* on chromosome 11 (63 peak sets), *TTC33* on chromosome 5 (43), *CDC14A* (42), and *NCOA3* (32), were called in all five atlases, and 60% of significant peaks lay within a protein-coding gene body. Genome-wide tracks for every peak set of each atlas are shown in Supplementary Figs. S23–S26.

To illustrate the cross-atlas consistency of peak-level enrichment, we focused on CD4 T-cell and Treg-related annotations—the immune lineages most consistently implicated by both S-LDSC and THETA. Significant associations were widespread across CD4^+^ T cell subsets, including naive, effector (Th1, Th2, Th17), Tfh, Treg, and memory subsets from the Calderon, Buenrostro, and rE2G atlases, demonstrating that independent atlases generated by different laboratories and protocols converge on the same regulatory loci. All 12 CD4/Treg tracks are shown genome-wide in Supplementary Fig. S21, and the subset of tracks with significant signal at the *IL2RA* locus is shown in Fig. 3d.

A detailed examination of *IL2RA*, a canonical MS immune locus on chromosome 10, further illustrated how THETA resolves association signal into specific peak tracks (Fig. 3e). Of 251 peaks tested across the *IL2RA* locus in the 12 CD4/Treg tracks, 10 passed BH correction, in 8 tracks: two each in Calderon naive and memory Treg, and one each in Calderon naive effector T, Th1, Th2, Th17, and Tfh cells and Buenrostro CD4 T cells. Together, these results demonstrate that THETA resolves MS heritability enrichment to individual cell-type-specific regulatory elements, reproducing the same regulatory loci independently across epigenomic atlases. Locus browsers across all 76 external peak sets are shown for the MS locus *IL7R*, where two peaks passed BH correction (Buenrostro CLP and Calderon naive effector T cells), and for the two most widely shared hit loci inside a gene body: a single peak in *VWCE* that was BH-significant in 61 of the 76 peak sets, and *TNFSF14*, significant in 26 peak sets across the immune atlases (Supplementary Figs. S27–S29).

### THETA enables enrichment testing in sparse gene sets

To test whether the sparse-enrichment framework generalizes beyond regulatory peaks, we assembled 30 curated MS-relevant gene programs from five published single-cell and spatial transcriptomic studies of MS lesions and

peripheral immune populations (Methods). These programs include cell-identity gene sets (genes marking a given cell type), disease-state sets (genes up-regulated in MS relative to controls), and lesion-state sets. All programs were defined from expression data, independently of the MS GWAS. To test each program, we linked its genes to SNPs using the combined SNP-to-gene (cS2G) strategy, computed single-SNP THETA *p*-values from the MS model, and aggregated them hierarchically, first to genes and then to gene sets, using MCM (Methods). Seventeen of 30 gene sets passed BH correction at 5% FDR, spanning both immune and central nervous system (CNS)-derived programs (Fig. 4a). The most significant were the Schafflick Treg identity (*p* = 1.1 × 10^−27^) and cerebrospinal fluid (CSF) CD4 MS-up (*p* = 1.4 × 10^−24^) programs, the Lerma-Martin chronic-active astrocyte program (*p* = 1.4 × 10^−21^), and the Schafflick CD8a identity program (*p* = 9.9 × 10^−18^); significant CNS-derived programs also included the Jakel immature oligodendrocyte (*p* = 3.1 × 10^−15^), oligodendrocyte precursor (OPC) and committed oligodendrocyte precursor (COP) identity programs (*p* ≈ 3 × 10^−7^), and Schirmer microglia identity (*p* = 2.1 × 10^−5^). Immune and CNS-derived sets were enriched to a similar extent (9 of 15 and 8 of 15 sets significant; median gene-set *p* = 4.8 × 10^−3^ vs. 2.1 × 10^−5^).

**Fig 4.**
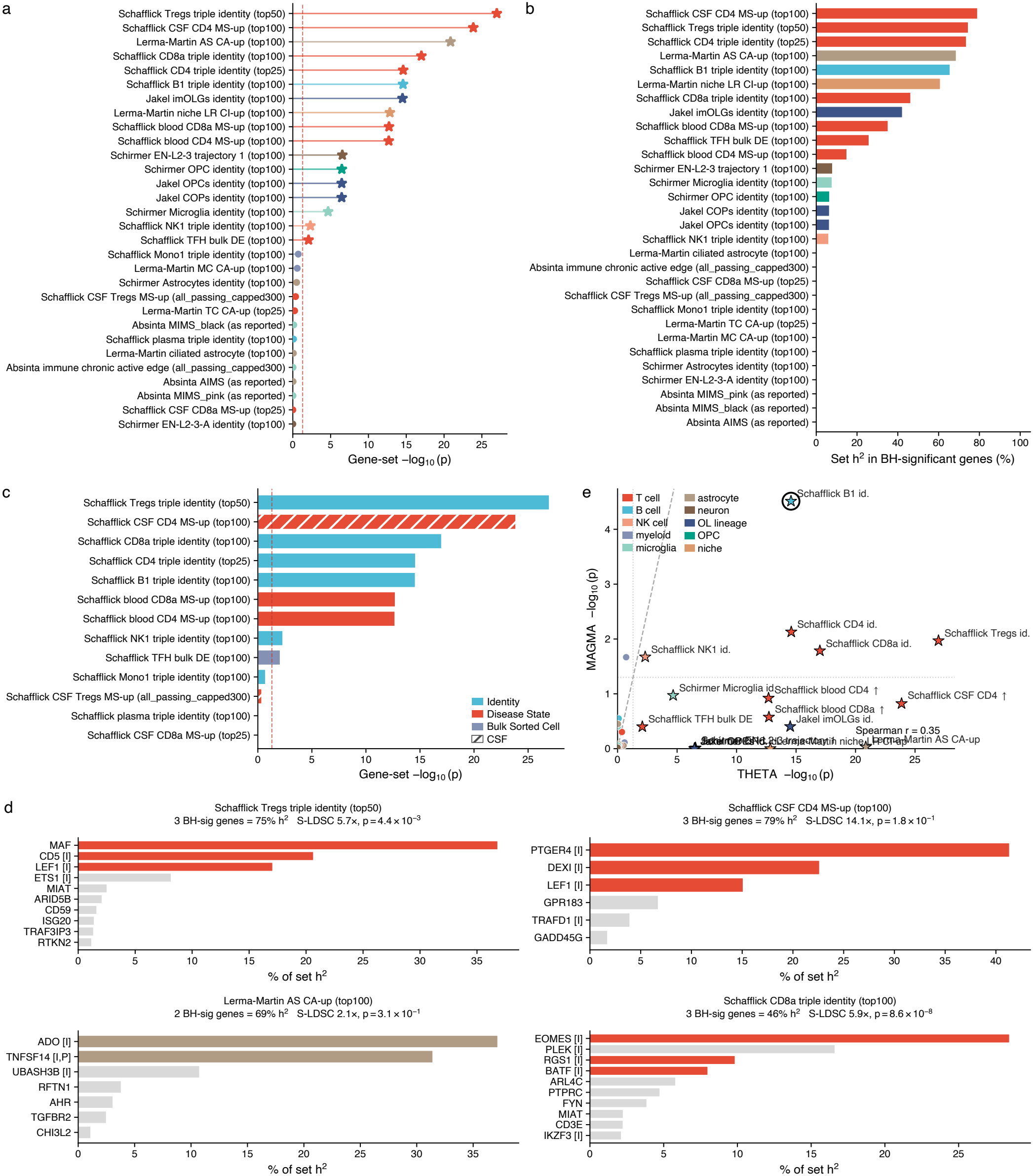
THETA enables enrichment analysis of sparse gene sets in MS. **a.** Lollipop plot of THETA enrichment − log_10_(*p*) for 30 curated MS-relevant gene sets, sorted by significance and colored by broad cell class; stars denote sets passing BH correction at 5% FDR. **b.** Percentage of total set-level *h*^2^ concentrated in within-set BH-significant genes, for each of the 30 gene sets, sorted by concentration and colored by broad class. **c.** THETA enrichment for the 13 Schafflick gene sets, colored by program category (identity, disease-state, or bulk-sorted) and hatched to indicate CSF-derived programs; the dashed line marks *p* = 0.05. **d.** Per-gene heritability waterfall for the four most enriched gene sets, displaying genes accounting for more than 1% of total set *h*^2^; colored bars indicate within-set BH-significant genes and gray bars non-significant genes; [I] marks IMSGC-prioritized MS genes and [P] marks genes with peak-level THETA enrichment replicated across three or more epigenomic datasets; panel titles include the corresponding S-LDSC enrichment for comparison. **e.** Scatter plot of THETA versus MAGMA − log_10_(*p*) across all 30 gene sets, colored by broad cell class; gene sets significant by THETA (BH *<* 0.05) are highlighted.

A key feature of the hierarchical design is that set-level significance can be traced to individual driver genes. Across 1,919 gene-level tests, 34 gene–gene-set pairs passed within-set BH correction at 5% FDR, implicating 25 unique genes across 17 of 30 tested sets. Strikingly, in the most enriched programs, set-level *h*^2^ was attributable to a small minority of genes: 3 of 85 genes in the Schafflick CSF CD4 MS-up set accounted for 79.0% of set *h*^2^, 3 of 38 genes in Schafflick Treg identity for 74.5%, and 3 of 20 genes in Schafflick CD4 identity for 73.6% (Fig. 4b).

Among the 13 Schafflick gene sets—drawn from matched blood and CSF compartments across multiple immune cell types—both identity and disease-state (MS-up) programs contributed to the enrichment signal: nine of the 13 sets passed BH correction, comprising five identity sets (Treg, CD8a, CD4, B1, and NK1), three disease-state sets (CSF CD4, blood CD8a, and blood CD4 MS-up), and the bulk-sorted Tfh set (Fig. 4c). Identity programs and the CSF CD4 MS-up program led the ranking, whereas the CSF Treg and CSF CD8a MS-up programs were not significant.

To validate gene-level calls against orthogonal resources, we tested whether BH-significant THETA genes were enriched for International Multiple Sclerosis Genetics Consortium (IMSGC)-prioritized MS genes [28]. THETA genes were significantly enriched for IMSGC genes in 9 of 30 sets by one-sided Fisher exact test, with the strongest enrichment in the Schafflick B1 identity set (all 6 BH-significant genes IMSGC-prioritized; *p* = 5.9 × 10^−6^), followed by CSF CD4 MS-up (3 of 3; *p* = 3.5 × 10^−4^), Jakel immature oligodendrocyte identity (2 of 2; *p* = 7.3 × 10^−4^), and CD8a identity and astrocyte lesion-state programs (Supplementary Fig. S30). Within the four most enriched gene sets, driver genes concentrating the majority of set-level heritability were frequently IMSGC-prioritized MS genes [I], for example *CD5*, *LEF1*, and *ETS1* in the Treg identity set and *EOMES* and *BATF* in the CD8a identity set; *TNFSF14* also had peak-level THETA enrichment replicated across three or more epigenomic datasets [P] (Fig. 4d). Notably, the Jakel immature oligodendrocyte set was significant by THETA (*p* = 3.1 × 10^−15^; BH *q* = 1.3 × 10^−14^) despite yielding no signal by S-LDSC (enrichment 1.5×, *p* = 0.36), illustrating that THETA can detect enrichment in small annotations, here the SNPs linked to 90 genes, that S-LDSC does not. Comparison of gene-set-level − log_10_(*p*) between THETA and MAGMA across all 30 programs showed modest concordance (Spearman *ρ* = 0.33, *p* = 0.07); one set passed BH correction by MAGMA, against 17 by THETA, including the Jakel immature oligodendrocyte program (MAGMA *p* = 0.39; Fig. 4e). The concordance between THETA gene-level calls, IMSGC-prioritized MS genes, and peak-level enrichment demonstrates that THETA recovers biologically meaningful signal across sparse gene sets.

## Discussion

Here we introduced THETA, a machine learning approach to heritability enrichment testing that operates at the resolution of individual genomic annotations—single ATAC-seq peaks, individual genes, or arbitrary small SNP sets—where existing methods are underpowered or miscalibrated. The core statistical innovation is to reframe enrichment as a comparison against a learned, SNP-specific background distribution *p*(*h*^2^ | *x*) rather than as estimation of a local variance component. By training a conditional normalizing flow on genome-wide null variants identified through fine-mapping posterior probabilities, THETA sidesteps the LD-rank requirements that limit local heritability estimators such as HESS and HEELS, and the annotation-size constraints that cause S-LDSC’s jackknife standard errors to break down for small annotations [13, 14].

Applied to multiple sclerosis, THETA identified 728 individual peaks with significant heritability enrichment across 76 epigenomic datasets, merging into recurrent loci shared across atlases, a resolution inaccessible to S-LDSC-based approaches. The cell-type landscape recovered by THETA—dominated by memory B cells, CD4 T lymphocytes, and microglia—was broadly concordant with S-LDSC enrichment in the joint model (Pearson *r* = 0.79, *p* = 8.4 × 10^−5^), confirming that peak-level signals aggregate in a manner consistent with established bulk enrichment patterns. The *IL2RA* locus illustrates how THETA translates aggregate association signal into specific peak-level tracks across CD4 and Treg annotations, providing a starting point for experimental prioritization of candidate regulatory elements. At the gene-set level, THETA recovered 17 of 30 tested MS-relevant programs at 5% FDR, including immune identity programs (Schafflick Treg, CD8a, CD4, B1) and CNS programs (Jakel immature oligodendrocyte, OPC, and COP identity; Schirmer microglia identity), with BH-significant THETA genes enriched for IMSGC-prioritized MS genes in 9 sets.

THETA has several characteristics that merit discussion. First, inference is conditional on the fine-mapping model: THETA tests whether a focal annotation concentrates more *h*^2^ than is expected for variants with similar genomic properties under SBayesRC posteriors. This is a meaningful and well-defined estimand, and is robust to systematic regional variation in fine-mapping behavior to the extent that such variation is captured by the conditioning features *x*. Users should nonetheless verify SBayesRC convergence for their trait of interest, particularly in regions of complex LD, before interpreting THETA results. We used SBayesRC throughout; THETA requires only per-SNP effect estimates and causal probabilities, so other genome-wide fine-mapping methods could be substituted, and the sensitivity of THETA results to this choice remains to be evaluated. Second, THETA currently requires per-trait retraining, as the background distribution is learned from trait-specific fine-mapping posteriors. Reducing this training cost is a natural direction for future work. Third, THETA is validated here for the ultra-sparse regime of 1–10 SNPs; in random null sets of 500–1,000 SNPs, CCT became moderately anticonservative while MCM remained close to nominal, which is why the MS analyses use MCM. The calibration of THETA in real intermediate-sized annotations (50–500 SNPs), whose SNPs share LD and local architecture, remains to be systematically characterized. Finally, the gene-set application relies on cS2G [37] to assign SNPs to genes; the completeness and specificity of this linking strategy will influence both power and interpretation at the gene level.

Looking ahead, THETA’s flexible architecture is well suited to extensions beyond the analyses presented here. As single-cell epigenomic atlases continue to expand in resolution and diversity, the ability to test enrichment at the level of individual regulatory elements will become increasingly valuable for translating GWAS signals into mechanistic hypotheses.

## Materials and methods

### GWAS data

MS summary statistics were obtained from the IMSGC 2019 GWAS [28], comprising 115,803 individuals of European ancestry (47,429 cases, 68,374 controls). Simulations were performed using publicly available UK Biobank GWAS summary statistics (SAIGE) for coronary artery disease (CAD; 27,244 cases and 333,466 controls), lipoprotein(a) (LipoA; *N* = 275,456), and rheumatoid arthritis (RA; 3,806 cases and 353,465 controls) released by Kanai et al. [38]. All summary statistics were filtered to HapMap3 SNPs with INFO ≥ 0.9 and minor allele frequency ≥ 0.01 prior to fine-mapping.

### Fine-mapping

All GWAS were fine-mapped with SBayesRC [32], with all default parameters except tuneStep=c(0.995, 0.99, 0.9, 0.8, 0.7, 0.6, 0.5). Annotations were the baseline-LD v2.2 annotation set from Márquez-Luna et al. [39]. Fine-mapping used SBayesRC v0.2.6 and a European-ancestry LD reference panel derived from the UK Biobank.

SBayesRC reports per-allele posterior effects. Per-SNP heritability was defined as the posterior second moment of the effect on the standardized scale,

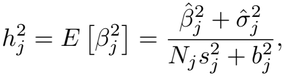

where *β̂_j_* and *σ̂_j_* are the SBayesRC posterior mean and standard deviation of the per-allele effect and *b_j_*, *s_j_*, and *N_j_* are the marginal GWAS effect, its standard error, and the sample size; the denominator is the inverse of the genotype variance on the standardized-phenotype scale.

### Transformation of per-SNP heritability

Null *h*^2^ values (defined below) are first logit-transformed and then Box-Cox transformed [40] before training THETA, with the Box-Cox parameter *λ* estimated by maximum likelihood. The fitted *λ̂* is then used to transform data points for prediction and sampling.

### THETA architecture

#### Overview

THETA is a hybrid neural network combining a multilayer perceptron (MLP) with a conditional normalizing flow (cNF) to model the conditional distribution of SNP heritability *h*^2^ given genomic annotations *x*. Our architecture enables flexible, non-parametric modeling of the distribution *p*(*h*^2^ | *x*).

#### Multilayer perceptron

The MLP learns a mapping *µ* : *x* → *h*^2^ from genomic features *x* to SNP heritability *h*^2^. As such, the MLP acts as a context predictor, giving an estimated *h*^2^ for a specific configuration of *x*. The network architecture consists of *L* fully connected layers with ReLU [41] activation functions and layer normalization:

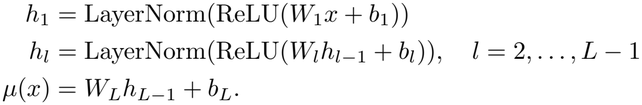

By default, THETA sets *L* = 5, with the number of nodes per layer set as decreasing powers of 2 beginning with 512 and ending at 32.

#### Conditional normalizing flow

The cNF models the residual distribution *ɛ* = *h*^2^ − *µ*(*x*) using neural spline flows [42, 43], which use rational quadratic splines with learned knot positions and derivatives. The flow transformation is defined as:

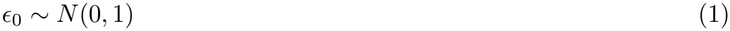

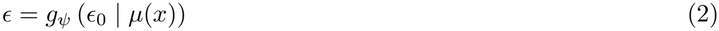

*g_ψ_* is a user-defined sequence of invertible neural transformations parameterized by *ψ* and *µ*(*x*) is the conditional context estimated by the MLP.

### Model training

The full conditional log-likelihood for THETA is:

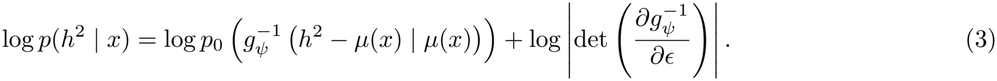

#### MLP pretraining

THETA first pretrains the MLP for a fixed number of epochs (10 in all experiments in this manuscript). For robustness, we pretrain the MLP using quantile (median) loss:

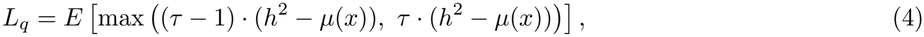

where *τ* = 0.5 for median regression. We use the AdamW optimizer with a learning rate of 10^−3^ and weight decay of 5 × 10^−4^.

#### Joint MLP and cNF training

After pretraining, we use the AdamW optimizer and minimize the negative log-likelihood of Eq. (3) as:

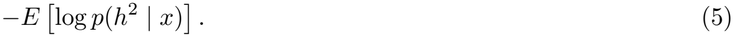

We reduce the MLP learning rate to 10^−7^ and set a separate learning rate of 10^−5^ for the cNF. The weight decay is set to 10^−4^ for both the MLP and the cNF. Null SNPs were split into training, validation, and test partitions. All experiments used early stopping with a patience of 10 epochs on the validation loss, and a maximum of 50 epochs; the test partition was reserved for calibration analyses.

### Definition of null SNPs

THETA learns the conditional distribution *p*(*h*^2^ | *x*) for genomic variants under the null hypothesis of no enrichment. Inference is therefore explicitly conditional on the fine-mapping model: THETA tests whether the observed aggregate *h*^2^ in a focal annotation exceeds what is expected for variants with similar genomic properties *x* under that model.

This conditioning is a strength rather than a limitation: by learning *p*(*h*^2^ | *x*) separately for each trait and fine-mapping run, THETA automatically accounts for systematic regional variation in fine-mapping behavior that is reflected in the feature vector *x*.

To identify a high-confidence set of null variants for training, we implement a rejection sampling algorithm based directly on the fine-mapping posterior inclusion probability (PIP) values. We remove from training all variants with *h*^2^ *<* 10^−25^. Next, we sample 2,000,000 random variants from the remaining set according to the rule:

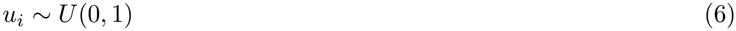

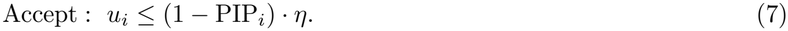

Here *η* is a scale factor defined as 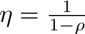, where *ρ* is the total fraction of variants estimated to have a non-zero PIP. Let *Z* be an indicator variable for a variant being causal (*Z* = 1). The marginal probability of a variant being causal is then *ρ* = *P* (*Z* = 1), implying 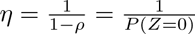.

For notational simplicity, define the random variable *Y* = 1 − PIP. Then our sampling scheme seeks to draw samples from the distribution *q*(*y*) = *p*(*Y* | *Z* = 0), using the proposal distribution *r*(*y*) = *p*(*Y*) (i.e., the marginal distribution of *Y* regardless of causal status). We have the marginal probability of acceptance as:

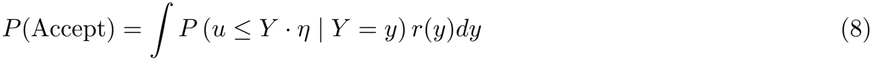

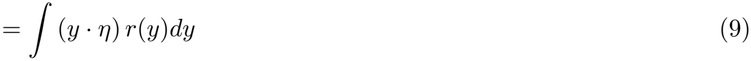

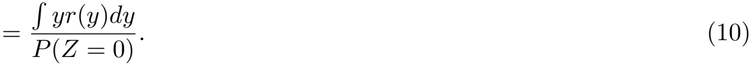

When *P* (*Z* = 0) ≈ 1 (i.e., nearly all variants have PIP ≈ 0),

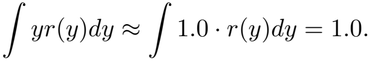

When *ρ >* 0, then

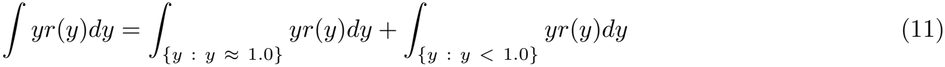

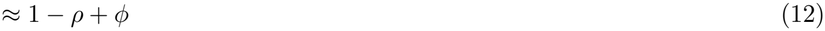

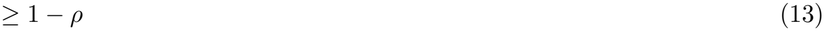

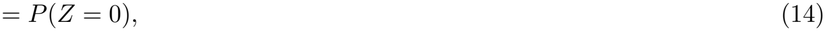

where *ϕ* denotes the second integral, with *ϕ* ≤ *ρ*, and so *η* conservatively corrects the acceptance rate.

#### *p*-value computation

For a target SNP set *S* with feature matrix *X* = {*x_j_*}*_j_*_∈*S*_, THETA tests the null hypothesis

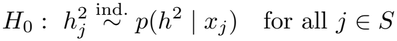

against the one-sided alternative that heritability in *S* is enriched relative to *H*_0_, using a test statistic *T* computed from the 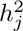. Independence across SNPs follows from the fine-mapping step: because SBayesRC estimates joint effect sizes conditional on LD, the resulting per-SNP effects, and hence the per-SNP *h*^2^ values, are approximately decorrelated across neighboring variants. Accordingly, SNP-level *p*-values within *S* are treated as independent under *H*_0_, although the combination rule below does not require it. Because the true background distribution is unknown, THETA substitutes the fitted model for *p*(*h*^2^ | *x*). The resulting *p*-values are therefore plug-in estimates, and we assess their calibration empirically in simulations (Fig. 2).

##### SNP-level p-values

Each transformation in *g_ψ_* is a monotone increasing rational-quadratic spline, so the conditional distribution of the residual is available in closed form, 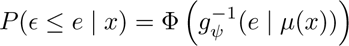, where Φ is the standard normal distribution function. The logit and Box-Cox transformations of *h*^2^ are also monotone increasing, so the upper-tail *p*-value of SNP *j* is computed exactly, without sampling:

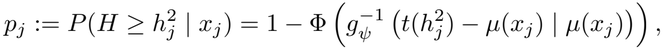

where *t*(·) is the fitted logit–Box-Cox transformation. The tail is evaluated on the log scale so that very small *p*-values do not underflow. For a trained model, the exact *p*-values agreed with Monte Carlo estimates within sampling error, and in the held-out null partitions of the simulation models (2.3–4.1 million SNPs each) they were uniform (Kolmogorov–Smirnov *D* ≤ 0.004; 5.0–5.1% below 0.05).

##### Set-level p-values

For a set with more than one valid SNP, SNP-level *p*-values are combined with the Cauchy combination test (CCT; Liu and Xie [44]),

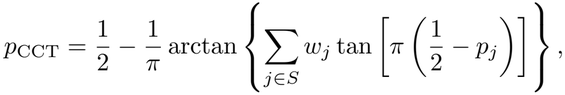

with equal weights *w_j_*= 1*/*|*S*|, or with the MinP–CCT–MinP (MCM) rule [26],

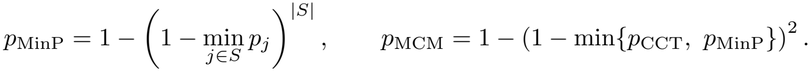

CCT remains accurate at small significance levels under arbitrary dependence among the *p_j_*, as arises for SNPs in LD within a peak or gene, but it is sensitive to large *p*-values: a SNP with *p_j_* close to 1 contributes a large negative term to the CCT statistic and can mask enrichment elsewhere in the set [26]. MCM bounds this effect by also considering the minimum *p*-value, at the cost of conservativeness (Fig. 2). A set with a single valid SNP is not combined; its *p*-value is that SNP’s *p_j_*. Because SNP-level *p*-values are computed once, they can be reused across any number of overlapping sets. Simulations report both rules; all MS analyses use MCM.

##### Monte Carlo alternative

THETA also supports a Monte Carlo test of an arbitrary set statistic *T*, such as the aggregate 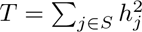, using *B* null draws from the flow:

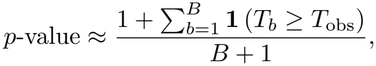

where *T_b_* is the statistic computed from the *b*-th null draw. This estimator is valid for any statistic, but its resolution is limited to 1*/*(*B* + 1) and its cost grows with *B* and the number of sets. All results in this manuscript use the exact SNP-level *p*-values combined with CCT or MCM.

### Simulations

For the simulations summarized in Fig. 2, THETA was trained separately for each GWAS phenotype using SBayesRC fine-mapping output and baseline SNP annotations. Per-SNP *h*^2^ was defined as the posterior second moment of the standardized effect (Fine-mapping), and model features were the processed baseline annotations. Training SNPs were selected from putative null variants after excluding variants in signal regions, filtering extremely small *h*^2^ values, and applying the PIP-weighted rejection sampling scheme described above. For each phenotype and model replicate, THETA used a five-layer MLP with hidden dimensions 512, 256, 128, 64, and 32, followed by a conditional neural spline flow with four hidden layers of 256 units.

Target SNP sets of 1, 10, 100, 500, and 1,000 SNPs were drawn without replacement from a held-out partition of real null SNPs: those retained by the PIP-weighted rejection sampling, excluding the SNPs used for training and validation. In enriched simulations, the observed *h*^2^ of every SNP in a set was increased by a fixed amount Δ ∈ {10^−12^, 10^−11^*, …,* 10^−4^}, the same for all traits, and the SNP-level *p*-values were evaluated at the shifted values. We used an absolute rather than a trait-scaled effect so that a given Δ represents the same added heritability in every trait; an effect proportional to each trait’s mean null *h*^2^ cancels the trait’s scale and conceals how detectability depends on the per-SNP background. For each phenotype, model replicate, set size, and Δ (including Δ = 0), 1,000 sets were simulated. Results were recorded for each phenotype, model replicate, Δ, simulated locus size, and simulation replicate, and comprised the observed *h*^2^ sum, the number of valid SNPs, the smallest SNP-level *p*-value, and the THETA *p*-value. Calibration was evaluated using simulations with Δ = 0, for which target SNP sets were drawn from the held-out partition of real null SNPs that were not used to train THETA. Because these SNPs are real null variants rather than samples from the fitted model, these simulations assess the calibration of the plug-in null distribution. We assessed calibration using quantile-quantile plots of observed versus expected − log_10_(*p*) values and by computing empirical rejection rates at nominal thresholds *α* ∈ {0.05, 0.01, 0.001, 0.0001}.

Each set was combined with CCT and, separately, with MCM. For mixture simulations, we computed exact *p*-values for every SNP of the held-out partition (2.3–4.1 million SNPs per model), both at its observed *h*^2^ and at *h*^2^ +Δ. Each mixture of *n* ∈ {10, 100, 1000} SNPs comprised *n* distinct held-out SNPs, a given fraction at their observed *h*^2^ and the remainder at *h*^2^ +Δ, and their *p*-values were combined using CCT and, separately, MCM. No SNP appeared in more than one mixture of a given configuration, and 2,000 mixtures were drawn per configuration, split evenly between the model replicates. Mixtures built this way agreed with the end-to-end set-level test within 3.3 percentage points of power. This step evaluates the combined mixture-level test rather than only the individual THETA *p*-values. Power was evaluated using simulations with Δ *>* 0. For each phenotype, model replicate, locus size, and Δ, power was computed as the proportion of simulation replicates with THETA *p*-value (or combined mixture *p*-value) below the specified significance threshold, reported as a percentage in Fig. 2c and as a fraction in Fig. 2d and Supplementary Figs. S1–S10. The displayed sparse-annotation power panels focus on loci with at most 10 SNPs, matching the intended use case of testing targeted regulatory elements and other small annotations.

### MS ATAC-seq peak-level analyses

For the MS regulatory-element analyses summarized in Fig. 3, we applied a trained THETA model to MS GWAS fine-mapping output and tested ATAC-seq peaks as predefined SNP sets. Peaks were tested separately within each cell type. Each SNP in a peak was tested individually, and SNP-level *p*-values were combined across the SNPs in the peak with MCM, yielding an observed *h*^2^ sum and a THETA *p*-value for each peak. The primary MS ATAC-seq analysis comprised 704,731 peak tests across 18 cell-type peak annotations.

To compare peak-level THETA results with aggregate annotation enrichment, we used S-LDSC results computed for the same MS GWAS and cell-type ATAC-seq annotations. S-LDSC annotations were evaluated under single-annotation and joint models; Fig. 3 uses the joint-model enrichment *p*-values unless otherwise noted. A cell type was treated as S-LDSC-significant when its enrichment *p*-value was less than 0.05.

Multiple testing correction for THETA peak tests was performed separately within each cell type using the Benjamini–Hochberg procedure. For each cell type, the BH pass rate was defined as the fraction of tested peaks with adjusted *p*-value less than 0.05. We compared S-LDSC enrichment with THETA peak-level signal by correlating S-LDSC enrichment against the BH pass rate across cell types. We also summarized genome-wide peak-level results with Manhattan-style plots, using − log_10_(*p*) for each tested peak and highlighting peaks that pass BH correction within their peak set; in the supplementary plots the axis is capped at − log_10_(*p*) = 10, with stronger peaks drawn at the cap. BH-significant peaks from all 94 peak sets were merged into loci by interval overlap (PyRanges) and annotated with the nearest protein-coding gene (Supplementary Table S1 and Supplementary Data 1).

To characterize peak sharing across cell types, peak intervals were clustered with PyRanges and annotated by the number of distinct cell types represented in each overlapping interval cluster. Peaks represented in exactly one cell type were labeled cell-type-specific, while peaks represented in two or more cell types were labeled shared. In the primary MS peak analysis, 129,722 peak tests were cell-type-specific and 575,009 were shared across cell types.

### Gene annotation and cross-dataset epigenomic peak analyses

Significant peak intervals were annotated to nearby genes using GENCODE v47lift37, which is on GRCh37, the build of the peak and SNP coordinates. We first collapsed BH-significant peak-cell-type pairs into unique genomic intervals and then used nearest-gene queries with overlap allowed. Peak-gene relationships were classified as intragenic/overlapping, proximal within 2 kb, proximal 2–10 kb, or distal greater than 10 kb according to distance from the nearest gene. For gene-level summaries, protein-coding genes nearest to BH-significant peaks were expanded by 10 kb on either side, all adequately powered peaks overlapping those windows were collected, and peak *p*-values were combined per gene and cell type using the MCM *p*-value combination rule described above.

For cross-dataset replication, we applied the same THETA peak-level workflow to external epigenomic peak collections spanning hematopoietic ATAC-seq, immune-cell ATAC-seq, brain-cell epigenomic marks, and ENCODE rE2G enhancer predictions. The analysis included 76 peak sets: 16 Buenrostro hematopoietic peak sets [34], 10 Calderon immune-cell peak sets [33], 20 Nott brain-cell epigenomic peak sets [35], and 30 rE2G enhancer sets [36]. For each peak set, we computed the number of tested peaks, the number and proportion passing BH correction, the median *p*-value, total observed *h*^2^, *h*^2^ in BH-significant peaks, and the genomic inflation factor *λ*_GC_.

For gene-set validation, each peak set was annotated to its nearest protein-coding gene and BH-significant peak genes were compared with the curated list of IMSGC-prioritized MS genes using one-sided Fisher exact tests.

Cross-dataset overlap was assessed by intersecting nearest-gene sets from BH-significant peaks across matched immune cell classes, including B-cell and CD4 T-cell/Treg annotations. Locus-level panels were generated by plotting all peaks nearest to the target gene within a fixed flank around the gene body, with peak heights given by − log_10_(*p*) and tracks colored according to whether the corresponding cell type was significant in the S-LDSC joint model.

### MS gene-set analyses

For the MS gene-set panels in Fig. 4, we tested a curated panel of 30 MS-relevant gene sets assembled from single-cell and spatial transcriptomic studies of immune cells, CNS cell types, lesion states, and cell-state programs [45, 46].

After mapping genes to SNPs, the panel comprised 1,919 gene–gene-set pairs representing 1,413 unique genes. Each gene set was annotated with its source study, broad cell class, set category, and number of retained genes.

Genes were mapped to SNPs using cS2G links [37]. For each gene and chromosome, we retained SNPs that were included in the trained MS THETA model (7,172,947 SNPs in total) and had baseline annotations available. We then applied the trained MS THETA model to each retained SNP as a single-SNP target set and computed its exact SNP-level *p*-value.

SNP-level *p*-values were aggregated in two stages using MCM as described above. First, all SNP *p*-values assigned to a given gene within a gene set were combined to produce a gene-level *p*-value; for single-SNP genes, the SNP *p*-value was retained directly. Second, all gene-level *p*-values within a gene set were combined to produce the gene-set *p*-value. Observed gene-level *h*^2^ was computed as the sum of observed SNP *h*^2^ values, and observed gene-set *h*^2^ was computed as the sum across genes. Gene-set *p*-values were adjusted across the 30 tested gene sets using the Benjamini–Hochberg procedure for the gene-set enrichment panel. Gene-level *p*-values were adjusted within each gene set for the gene-level BH and *h*^2^-concentration panels.

For the IMSGC validation panel, we compared within-set BH-significant genes with a curated IMSGC 2019 prioritized MS gene list [28] constructed from exonic genes, expression quantitative trait locus (eQTL) genes, regulatory-network genes, and genes prioritized by Data-driven Expression-Prioritized Integration for Complex Traits (DEPICT). For each gene set, enrichment of IMSGC genes among BH-significant genes was evaluated with a one-sided Fisher exact test using the tested genes in that set as the background.

## Data Availability

All data produced in the present study are available upon reasonable request to the authors

---

**Fig S1.**
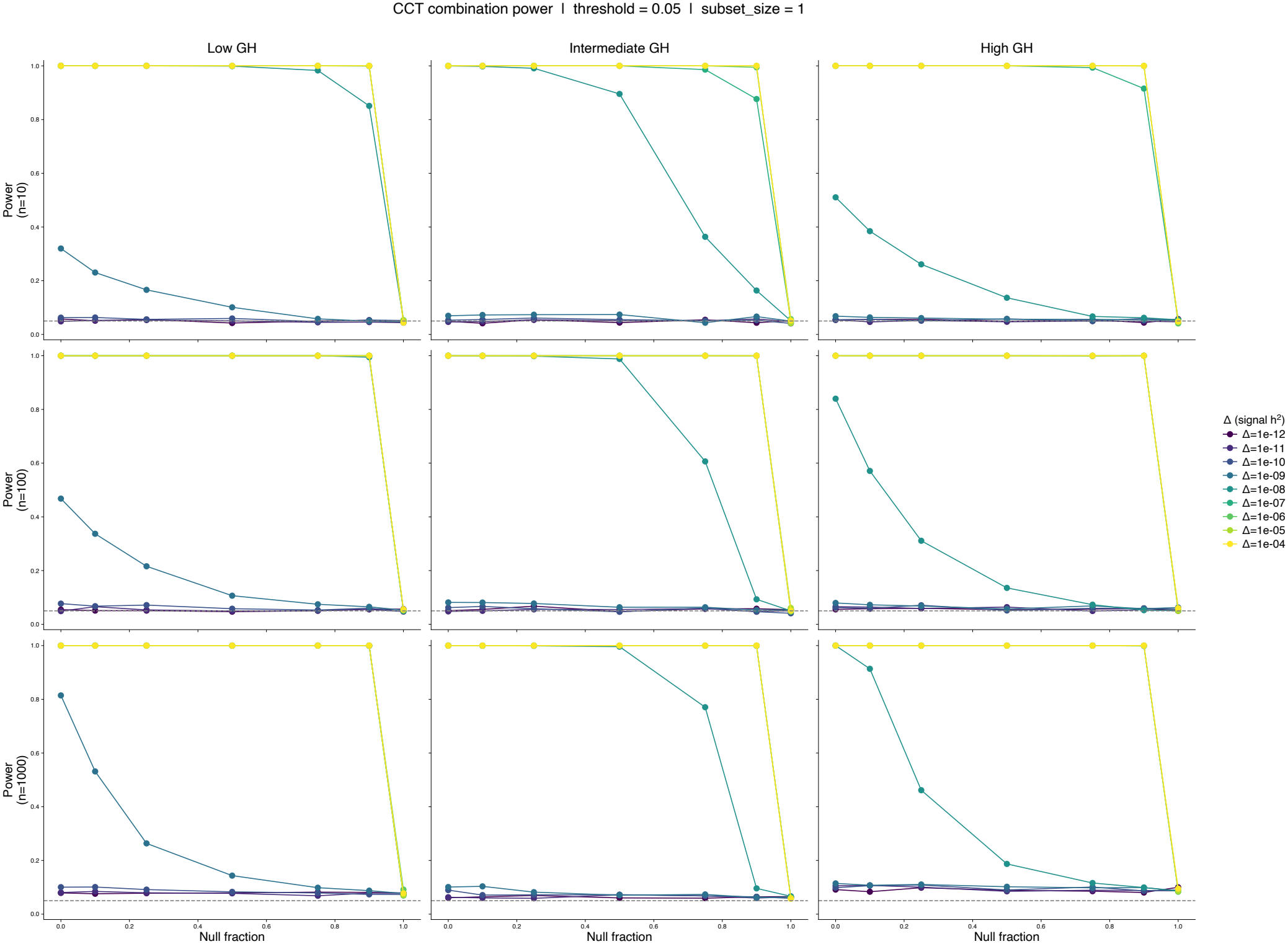
Power of the CCT combination in null–signal mixtures, all traits (*p <* 0.05). Each mixture comprises *n* distinct held-out null SNPs, a fraction of which keep their observed *h*^2^ while the rest gain *h*^2^ Δ (absolute effect; Methods); SNP-level *p*-values are combined with CCT. Power is the fraction of 2,000 mixtures per configuration (1,000 per model replicate) with combined *p* below the threshold. Rows: number of SNPs combined (*n* = 10, 100, 1,000). Columns: RA (Low GH), CAD (Intermediate GH), and LipoA (High GH). x-axis: fraction of the *n* SNPs that are null (0, 0.1, 0.25, 0.5, 0.75, 0.9, 1). y-axis: power. Colors: Δ, from 10^−12^ to 10^−4^. Dashed line: the nominal rate, 0.05, which an all-null mixture should reach.

**Table S1.**
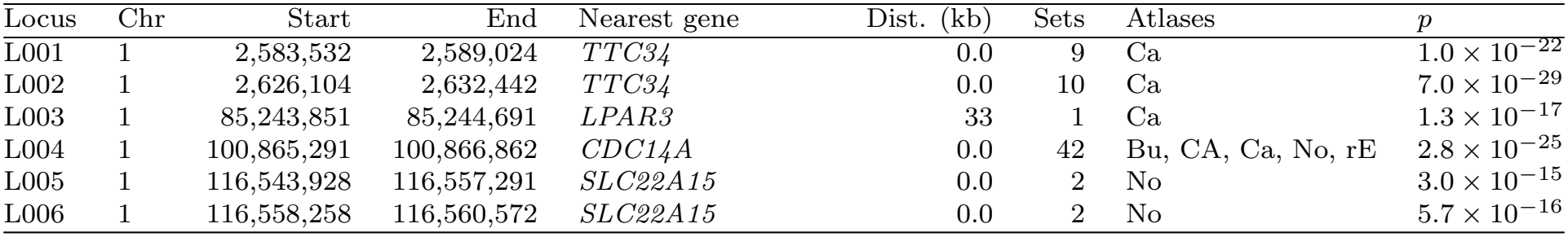
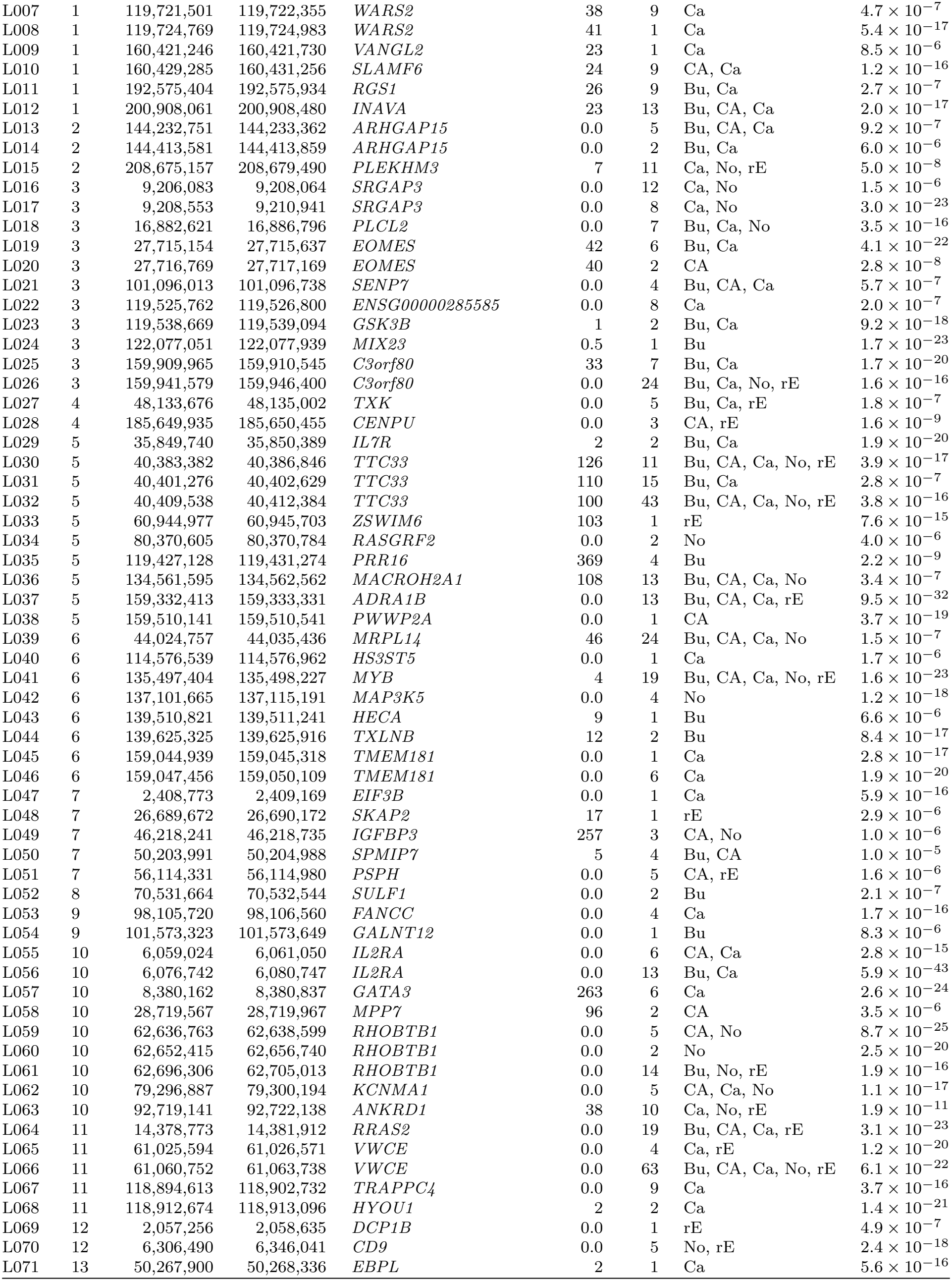
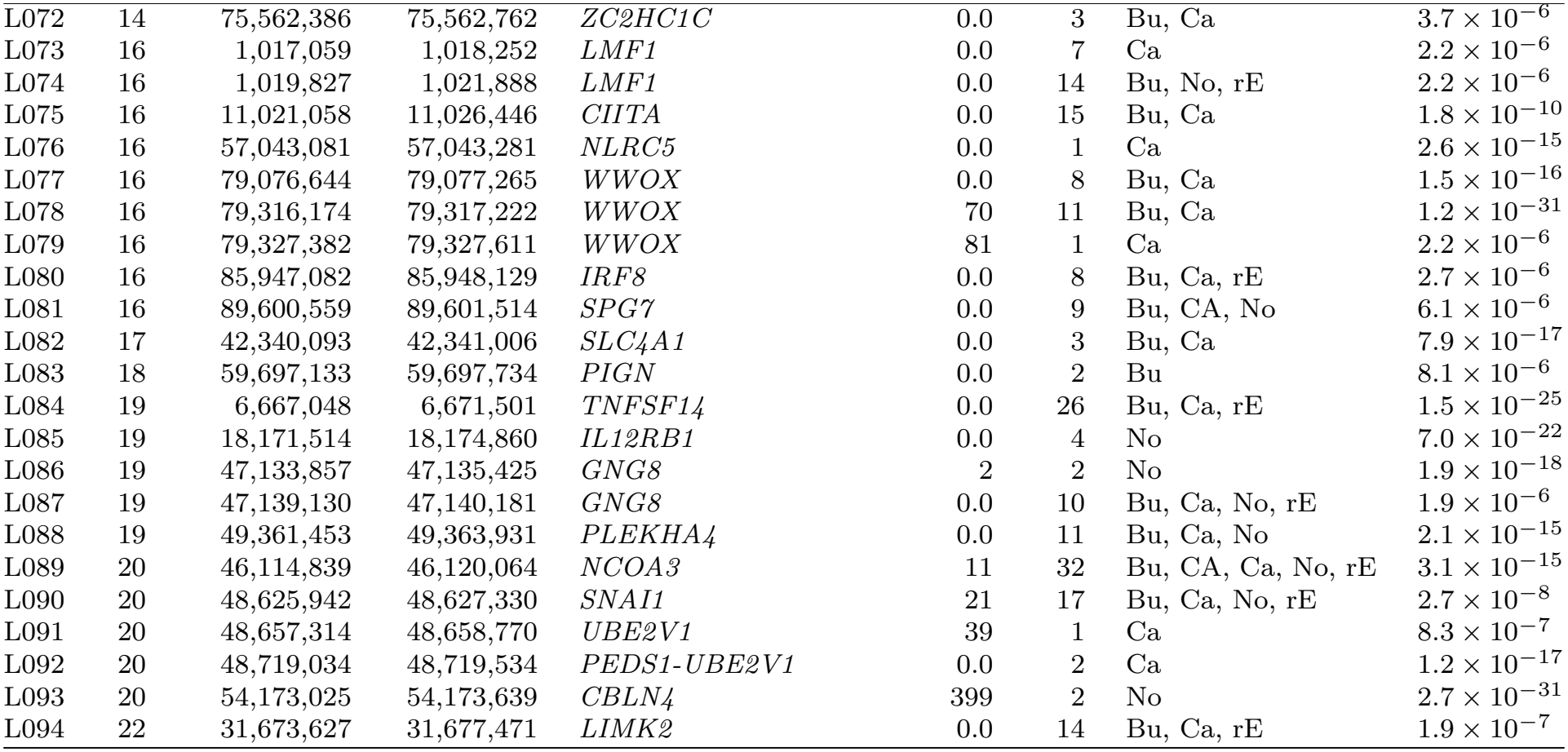
Genome-wide BH-significant THETA peaks in MS, merged into loci. Peaks passing BH correction at 5% FDR within their peak set (779 significant peak–set pairs in 89 of the 94 peak sets of Fig. 3) were merged by interval overlap into loci. Coordinates are GRCh37/hg19. Nearest gene: nearest GENCODE v47lift37 protein-coding gene (distance 0, within the gene body). Sets: number of peak sets calling the locus. Atlases: Bu, Buenrostro; Ca, Calderon; CA, CATLAS; No, Nott; rE, ENCODE rE2G. *p*: smallest MCM peak *p*-value at the locus. Every significant peak, with its peak set, cell type, and SNP-level combination *p*-values, is listed in Supplementary Data 1.

| Locus | Chr | Start | End | Nearest gene | Dist. (kb) | Sets | Atlases | *p* |
|---|---|---|---|---|---|---|---|---|
| L001 | 1 | 2,583,532 | 2,589,024 | *TTC34* | 0.0 | 9 | Ca | 1.0 × 10<sup>−22</sup> |
| L002 | 1 | 2,626,104 | 2,632,442 | *TTC34* | 0.0 | 10 | Ca | 7.0 × 10<sup>−29</sup> |
| L003 | 1 | 85,243,851 | 85,244,691 | *LPAR3* | 33 | 1 | Ca | 1.3 × 10<sup>−17</sup> |
| L004 | 1 | 100,865,291 | 100,866,862 | *CDC14A* | 0.0 | 42 | Bu, CA, Ca, No, rE | 2.8 × 10<sup>−25</sup> |
| L005 | 1 | 116,543,928 | 116,557,291 | *SLC22A15* | 0.0 | 2 | No | 3.0 × 10<sup>−15</sup> |
| L006 | 1 | 116,558,258 | 116,560,572 | *SLC22A15* | 0.0 | 2 | No | 5.7 × 10<sup>−16</sup> |
| L007 | 1 | 119,721,501 | 119,722,355 | *WARS2* | 38 | 9 | Ca | 4.7 × 10<sup>−7</sup> |
| L008 | 1 | 119,724,769 | 119,724,983 | *WARS2* | 41 | 1 | Ca | 5.4 × 10<sup>−17</sup> |
| L009 | 1 | 160,421,246 | 160,421,730 | *VANGL2* | 23 | 1 | Ca | 8.5 × 10<sup>−6</sup> |
| L010 | 1 | 160,429,285 | 160,431,256 | *SLAMF6* | 24 | 9 | CA, Ca | 1.2 × 10<sup>−16</sup> |
| L011 | 1 | 192,575,404 | 192,575,934 | *RGS1* | 26 | 9 | Bu, Ca | 2.7 × 10<sup>−7</sup> |
| L012 | 1 | 200,908,061 | 200,908,480 | *INAVA* | 23 | 13 | Bu, CA, Ca | 2.0 × 10<sup>−17</sup> |
| L013 | 2 | 144,232,751 | 144,233,362 | *ARHGAP15* | 0.0 | 5 | Bu, CA, Ca | 9.2 × 10<sup>−7</sup> |
| L014 | 2 | 144,413,581 | 144,413,859 | *ARHGAP15* | 0.0 | 2 | Bu, Ca | 6.0 × 10<sup>−6</sup> |
| L015 | 2 | 208,675,157 | 208,679,490 | *PLEKHM3* | 7 | 11 | Ca, No, rE | 5.0 × 10<sup>−8</sup> |
| L016 | 3 | 9,206,083 | 9,208,064 | *SRGAP3* | 0.0 | 12 | Ca, No | 1.5 × 10<sup>−6</sup> |
| L017 | 3 | 9,208,553 | 9,210,941 | *SRGAP3* | 0.0 | 8 | Ca, No | 3.0 × 10<sup>−23</sup> |
| L018 | 3 | 16,882,621 | 16,886,796 | *PLCL2* | 0.0 | 7 | Bu, Ca, No | 3.5 × 10<sup>−16</sup> |
| L019 | 3 | 27,715,154 | 27,715,637 | *EOMES* | 42 | 6 | Bu, Ca | 4.1 × 10<sup>−22</sup> |
| L020 | 3 | 27,716,769 | 27,717,169 | *EOMES* | 40 | 2 | CA | 2.8 × 10<sup>−8</sup> |
| L021 | 3 | 101,096,013 | 101,096,738 | *SENP7* | 0.0 | 4 | Bu, CA, Ca | 5.7 × 10<sup>−7</sup> |
| L022 | 3 | 119,525,762 | 119,526,800 | *ENSG00000285585* | 0.0 | 8 | Ca | 2.0 × 10<sup>−7</sup> |
| L023 | 3 | 119,538,669 | 119,539,094 | *GSK3B* | 1 | 2 | Bu, Ca | 9.2 × 10<sup>−18</sup> |
| L024 | 3 | 122,077,051 | 122,077,939 | *MIX23* | 0.5 | 1 | Bu | 1.7 × 10<sup>−23</sup> |
| L025 | 3 | 159,909,965 | 159,910,545 | *C3orf80* | 33 | 7 | Bu, Ca | 1.7 × 10<sup>−20</sup> |
| L026 | 3 | 159,941,579 | 159,946,400 | *C3orf80* | 0.0 | 24 | Bu, Ca, No, rE | 1.6 × 10<sup>−16</sup> |
| L027 | 4 | 48,133,676 | 48,135,002 | *TXK* | 0.0 | 5 | Bu, Ca, rE | 1.8 × 10<sup>−7</sup> |
| L028 | 4 | 185,649,935 | 185,650,455 | *CENPU* | 0.0 | 3 | CA, rE | 1.6 × 10<sup>−9</sup> |
| L029 | 5 | 35,849,740 | 35,850,389 | *IL7R* | 2 | 2 | Bu, Ca | 1.9 × 10<sup>−20</sup> |
| L030 | 5 | 40,383,382 | 40,386,846 | *TTC33* | 126 | 11 | Bu, CA, Ca, No, rE | 3.9 × 10<sup>−17</sup> |
| L031 | 5 | 40,401,276 | 40,402,629 | *TTC33* | 110 | 15 | Bu, Ca | 2.8 × 10<sup>−7</sup> |
| L032 | 5 | 40,409,538 | 40,412,384 | *TTC33* | 100 | 43 | Bu, CA, Ca, No, rE | 3.8 × 10<sup>−16</sup> |
| L033 | 5 | 60,944,977 | 60,945,703 | *ZSWIM6* | 103 | 1 | rE | 7.6 × 10<sup>−15</sup> |
| L034 | 5 | 80,370,605 | 80,370,784 | *RASGRF2* | 0.0 | 2 | No | 4.0 × 10<sup>−6</sup> |
| L035 | 5 | 119,427,128 | 119,431,274 | *PRR16* | 369 | 4 | Bu | 2.2 × 10<sup>−9</sup> |
| L036 | 5 | 134,561,595 | 134,562,562 | *MACROH2A1* | 108 | 13 | Bu, CA, Ca, No | 3.4 × 10<sup>−7</sup> |
| L037 | 5 | 159,332,413 | 159,333,331 | *ADRA1B* | 0.0 | 13 | Bu, CA, Ca, rE | 9.5 × 10<sup>−32</sup> |
| L038 | 5 | 159,510,141 | 159,510,541 | *PWWP2A* | 0.0 | 1 | CA | 3.7 × 10<sup>−19</sup> |
| L039 | 6 | 44,024,757 | 44,035,436 | *MRPL14* | 46 | 24 | Bu, CA, Ca, No | 1.5 × 10<sup>−7</sup> |
| L040 | 6 | 114,576,539 | 114,576,962 | *HS3ST5* | 0.0 | 1 | Ca | 1.7 × 10<sup>−6</sup> |
| L041 | 6 | 135,497,404 | 135,498,227 | *MYB* | 4 | 19 | Bu, CA, Ca, No, rE | 1.6 × 10<sup>−23</sup> |
| L042 | 6 | 137,101,665 | 137,115,191 | *MAP3K5* | 0.0 | 4 | No | 1.2 × 10<sup>−18</sup> |
| L043 | 6 | 139,510,821 | 139,511,241 | *HECA* | 9 | 1 | Bu | 6.6 × 10<sup>−6</sup> |
| L044 | 6 | 139,625,325 | 139,625,916 | *TXLNB* | 12 | 2 | Bu | 8.4 × 10<sup>−17</sup> |
| L045 | 6 | 159,044,939 | 159,045,318 | *TMEM181* | 0.0 | 1 | Ca | 2.8 × 10<sup>−17</sup> |
| L046 | 6 | 159,047,456 | 159,050,109 | *TMEM181* | 0.0 | 6 | Ca | 1.9 × 10<sup>−20</sup> |
| L047 | 7 | 2,408,773 | 2,409,169 | *EIF3B* | 0.0 | 1 | Ca | 5.9 × 10<sup>−16</sup> |
| L048 | 7 | 26,689,672 | 26,690,172 | *SKAP2* | 17 | 1 | rE | 2.9 × 10<sup>−6</sup> |
| L049 | 7 | 46,218,241 | 46,218,735 | *IGFBP3* | 257 | 3 | CA, No | 1.0 × 10<sup>−6</sup> |
| L050 | 7 | 50,203,991 | 50,204,988 | *SPMIP7* | 5 | 4 | Bu, CA | 1.0 × 10<sup>−5</sup> |
| L051 | 7 | 56,114,331 | 56,114,980 | *PSPH* | 0.0 | 5 | CA, rE | 1.6 × 10<sup>−6</sup> |
| L052 | 8 | 70,531,664 | 70,532,544 | *SULF1* | 0.0 | 2 | Bu | 2.1 × 10<sup>−7</sup> |
| L053 | 9 | 98,105,720 | 98,106,560 | *FANCC* | 0.0 | 4 | Ca | 1.7 × 10<sup>−16</sup> |
| L054 | 9 | 101,573,323 | 101,573,649 | *GALNT12* | 0.0 | 1 | Bu | 8.3 × 10<sup>−6</sup> |
| L055 | 10 | 6,059,024 | 6,061,050 | *IL2RA* | 0.0 | 6 | CA, Ca | 2.8 × 10<sup>−15</sup> |
| L056 | 10 | 6,076,742 | 6,080,747 | *IL2RA* | 0.0 | 13 | Bu, Ca | 5.9 × 10<sup>−43</sup> |
| L057 | 10 | 8,380,162 | 8,380,837 | *GATA3* | 263 | 6 | Ca | 2.6 × 10<sup>−24</sup> |
| L058 | 10 | 28,719,567 | 28,719,967 | *MPP7* | 96 | 2 | CA | 3.5 × 10<sup>−6</sup> |
| L059 | 10 | 62,636,763 | 62,638,599 | *RHOBTB1* | 0.0 | 5 | CA, No | 8.7 × 10<sup>−25</sup> |
| L060 | 10 | 62,652,415 | 62,656,740 | *RHOBTB1* | 0.0 | 2 | No | 2.5 × 10<sup>−20</sup> |
| L061 | 10 | 62,696,306 | 62,705,013 | *RHOBTB1* | 0.0 | 14 | Bu, No, rE | 1.9 × 10<sup>−16</sup> |
| L062 | 10 | 79,296,887 | 79,300,194 | *KCNMA1* | 0.0 | 5 | CA, Ca, No | 1.1 × 10<sup>−17</sup> |
| L063 | 10 | 92,719,141 | 92,722,138 | *ANKRD1* | 38 | 10 | Ca, No, rE | 1.9 × 10<sup>−11</sup> |
| L064 | 11 | 14,378,773 | 14,381,912 | *RRAS2* | 0.0 | 19 | Bu, CA, Ca, rE | 3.1 × 10<sup>−23</sup> |
| L065 | 11 | 61,025,594 | 61,026,571 | *VWCE* | 0.0 | 4 | Ca, rE | 1.2 × 10<sup>−20</sup> |
| L066 | 11 | 61,060,752 | 61,063,738 | *VWCE* | 0.0 | 63 | Bu, CA, Ca, No, rE | 6.1 × 10<sup>−22</sup> |
| L067 | 11 | 118,894,613 | 118,902,732 | *TRAPPC4* | 0.0 | 9 | Ca | 3.7 × 10<sup>−16</sup> |
| L068 | 11 | 118,912,674 | 118,913,096 | *HYOU1* | 2 | 2 | Ca | 1.4 × 10<sup>−21</sup> |
| L069 | 12 | 2,057,256 | 2,058,635 | *DCP1B* | 0.0 | 1 | rE | 4.9 × 10<sup>−7</sup> |
| L070 | 12 | 6,306,490 | 6,346,041 | *CD9* | 0.0 | 5 | No, rE | 2.4 × 10<sup>−18</sup> |
| L071 | 13 | 50,267,900 | 50,268,336 | *EBPL* | 2 | 1 | Ca | 5.6 × 10<sup>−16</sup> |
| L072 | 14 | 75,562,386 | 75,562,762 | *ZC2HC1C* | 0.0 | 3 | Bu, Ca | 3.7 × 10<sup>−6</sup> |
| L073 | 16 | 1,017,059 | 1,018,252 | *LMF1* | 0.0 | 7 | Ca | 2.2 × 10<sup>−6</sup> |
| L074 | 16 | 1,019,827 | 1,021,888 | *LMF1* | 0.0 | 14 | Bu, No, rE | 2.2 × 10<sup>−6</sup> |
| L075 | 16 | 11,021,058 | 11,026,446 | *CIITA* | 0.0 | 15 | Bu, Ca | 1.8 × 10<sup>−10</sup> |
| L076 | 16 | 57,043,081 | 57,043,281 | *NLRC5* | 0.0 | 1 | Ca | 2.6 × 10<sup>−15</sup> |
| L077 | 16 | 79,076,644 | 79,077,265 | *WWOX* | 0.0 | 8 | Bu, Ca | 1.5 × 10<sup>−16</sup> |
| L078 | 16 | 79,316,174 | 79,317,222 | *WWOX* | 70 | 11 | Bu, Ca | 1.2 × 10<sup>−31</sup> |
| L079 | 16 | 79,327,382 | 79,327,611 | *WWOX* | 81 | 1 | Ca | 2.2 × 10<sup>−6</sup> |
| L080 | 16 | 85,947,082 | 85,948,129 | *IRF8* | 0.0 | 8 | Bu, Ca, rE | 2.7 × 10<sup>−6</sup> |
| L081 | 16 | 89,600,559 | 89,601,514 | *SPG7* | 0.0 | 9 | Bu, CA, No | 6.1 × 10<sup>−6</sup> |
| L082 | 17 | 42,340,093 | 42,341,006 | *SLC4A1* | 0.0 | 3 | Bu, Ca | 7.9 × 10<sup>−17</sup> |
| L083 | 18 | 59,697,133 | 59,697,734 | *PIGN* | 0.0 | 2 | Bu | 8.1 × 10<sup>−6</sup> |
| L084 | 19 | 6,667,048 | 6,671,501 | *TNFSF14* | 0.0 | 26 | Bu, Ca, rE | 1.5 × 10<sup>−25</sup> |
| L085 | 19 | 18,171,514 | 18,174,860 | *IL12RB1* | 0.0 | 4 | No | 7.0 × 10<sup>−22</sup> |
| L086 | 19 | 47,133,857 | 47,135,425 | *GNG8* | 2 | 2 | No | 1.9 × 10<sup>−18</sup> |
| L087 | 19 | 47,139,130 | 47,140,181 | *GNG8* | 0.0 | 10 | Bu, Ca, No, rE | 1.9 × 10<sup>−6</sup> |
| L088 | 19 | 49,361,453 | 49,363,931 | *PLEKHA4* | 0.0 | 11 | Bu, Ca, No | 2.1 × 10<sup>−15</sup> |
| L089 | 20 | 46,114,839 | 46,120,064 | *NCOA3* | 11 | 32 | Bu, CA, Ca, No, rE | 3.1 × 10<sup>−15</sup> |
| L090 | 20 | 48,625,942 | 48,627,330 | *SNAI1* | 21 | 17 | Bu, Ca, No, rE | 2.7 × 10<sup>−8</sup> |
| L091 | 20 | 48,657,314 | 48,658,770 | *UBE2V1* | 39 | 1 | Ca | 8.3 × 10<sup>−7</sup> |
| L092 | 20 | 48,719,034 | 48,719,534 | *PEDS1-UBE2V1* | 0.0 | 2 | Ca | 1.2 × 10<sup>−17</sup> |
| L093 | 20 | 54,173,025 | 54,173,639 | *CBLN4* | 399 | 2 | No | 2.7 × 10<sup>−31</sup> |
| L094 | 22 | 31,673,627 | 31,677,471 | *LIMK2* | 0.0 | 14 | Bu, Ca, rE | 1.9 × 10<sup>−7</sup> |

**Fig S2.**
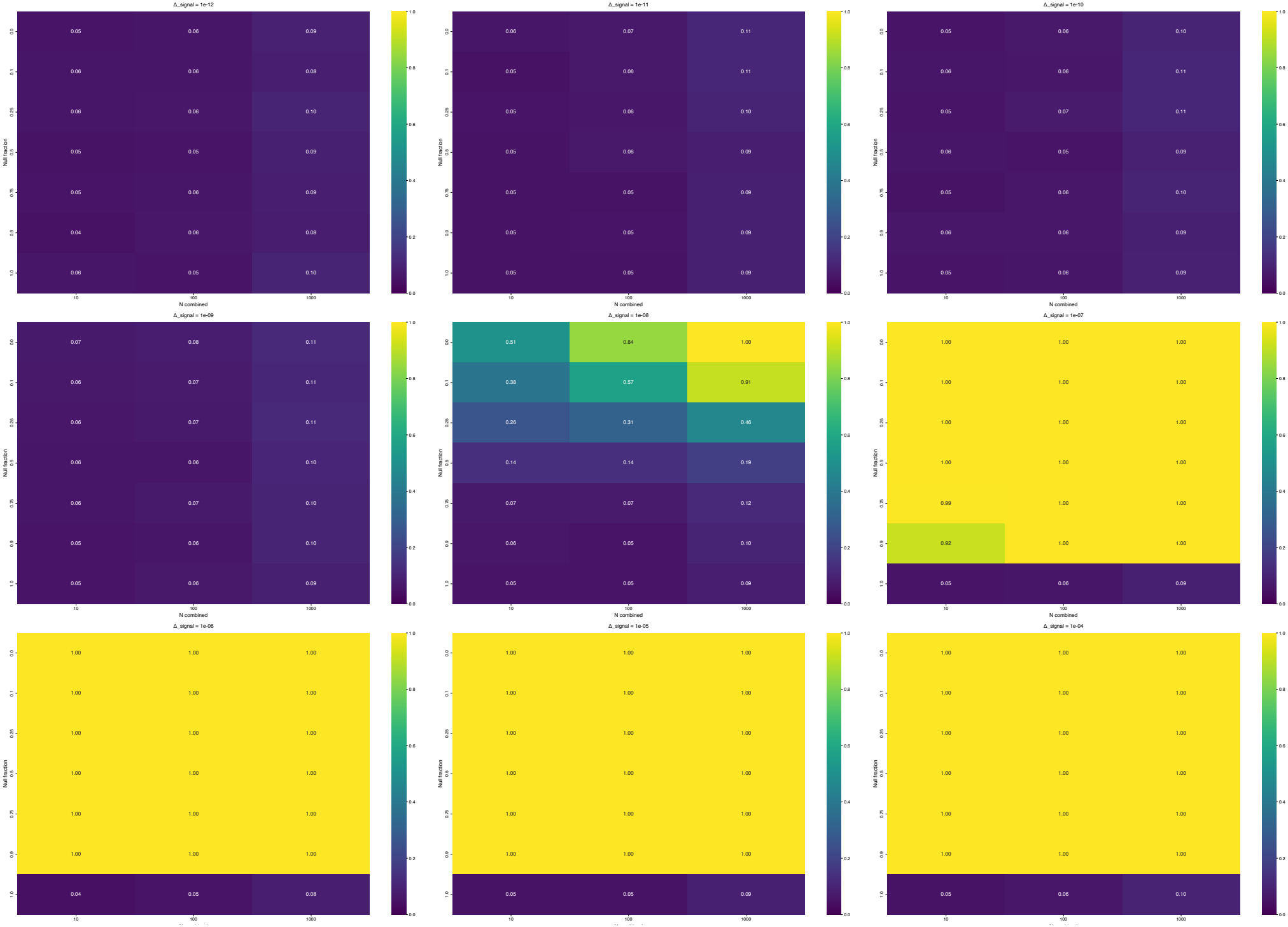
Power of the CCT combination in null–signal mixtures for LipoA (High GH) at. *p <* 0.05. Each mixture comprises *n* distinct held-out null SNPs, a fraction of which keep their observed *h*^2^ while the rest gain *h*^2^ Δ (absolute effect; Methods); SNP-level *p*-values are combined with CCT. Power is the fraction of 2,000 mixtures per configuration (1,000 per model replicate) with combined *p* below the threshold. Each heatmap is one value of Δ (10^−12^ to 10^−4^). Rows: fraction of the combined SNPs that are null (0 to 1). Columns: number of SNPs combined (*n* = 10, 100, 1,000). Color and annotation: power (0 to 1). The all-null row (null fraction 1) gives the type I error rate.

**Fig S3.**
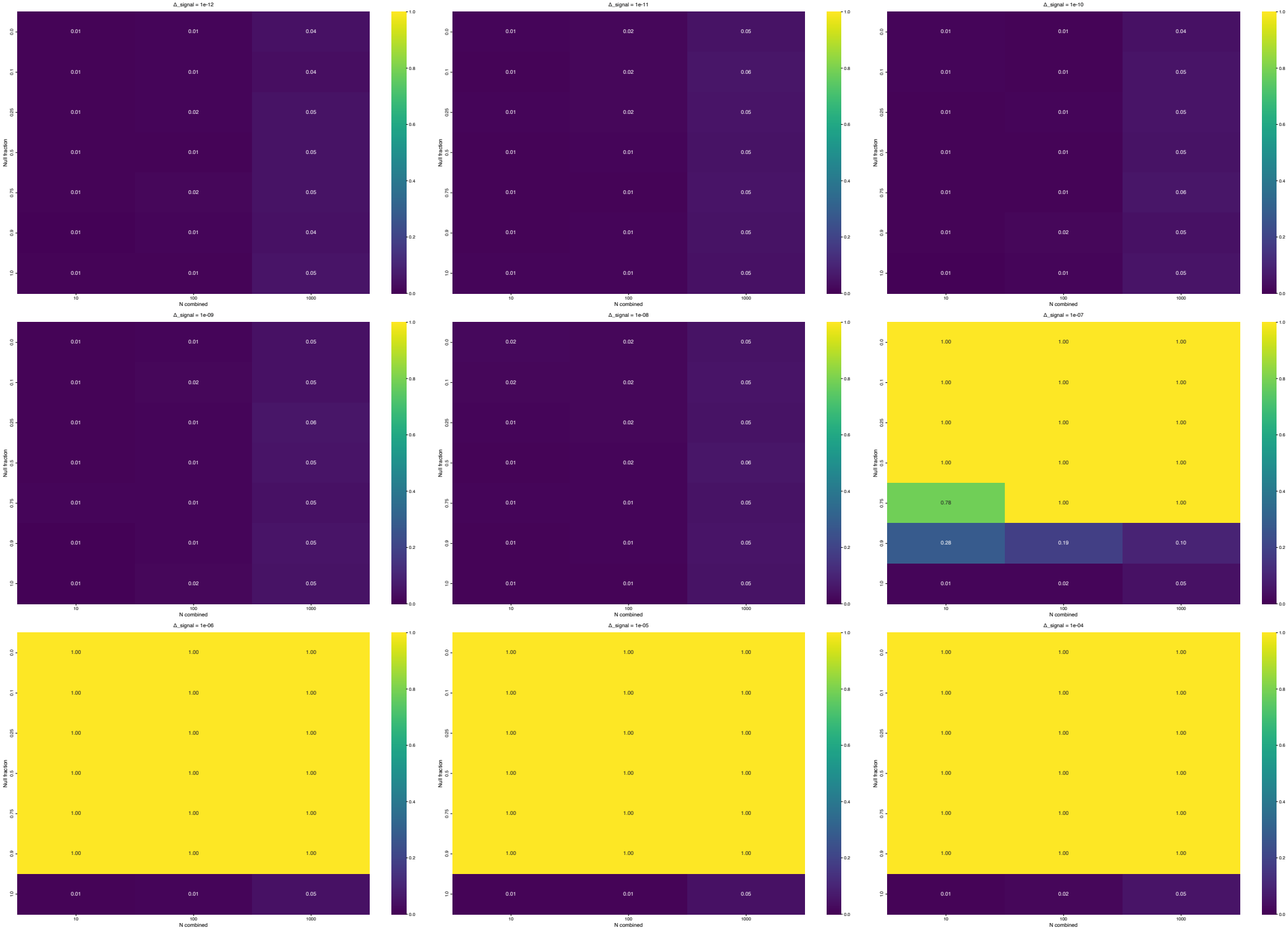
Power of the CCT combination in null–signal mixtures for LipoA (High GH) at *p <* 0.01. As in Supplementary Fig. S2, at a nominal threshold of *p <* 0.01.

**Fig S4.**
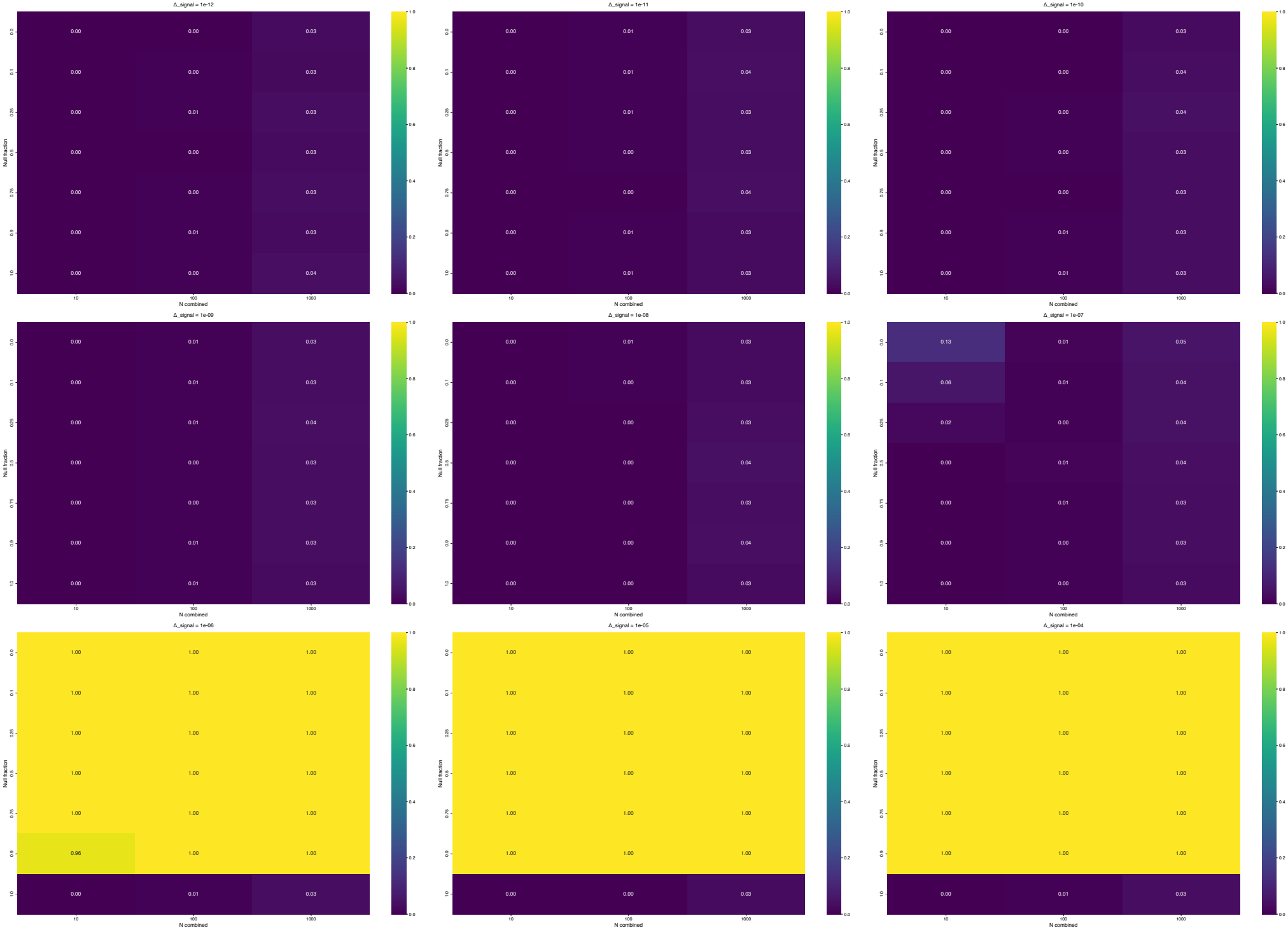
Power of the CCT combination in null–signal mixtures for LipoA (High GH) at *p <* 0.001. As in Supplementary Fig. S2, at a nominal threshold of *p <* 0.001.

**Fig S5.**
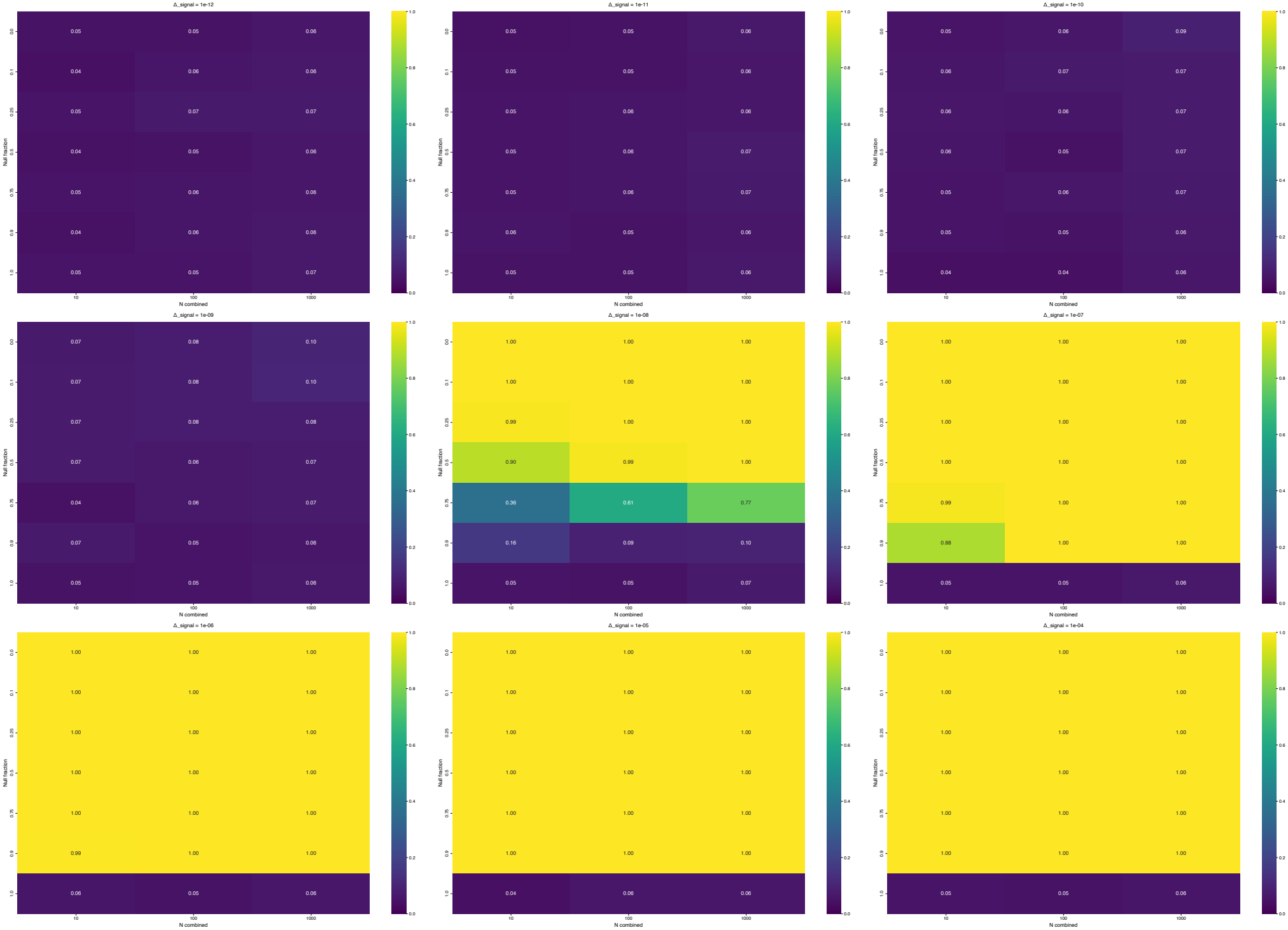
Power of the CCT combination in null–signal mixtures for CAD (Intermediate GH) at. *p <* 0.05. Each mixture comprises *n* distinct held-out null SNPs, a fraction of which keep their observed *h*^2^ while the rest gain *h*^2^ Δ (absolute effect; Methods); SNP-level *p*-values are combined with CCT. Power is the fraction of 2,000 mixtures per configuration (1,000 per model replicate) with combined *p* below the threshold. Each heatmap is one value of Δ (10^−12^ to 10^−4^). Rows: fraction of the combined SNPs that are null (0 to 1). Columns: number of SNPs combined (*n* = 10, 100, 1,000). Color and annotation: power (0 to 1). The all-null row (null fraction 1) gives the type I error rate.

**Fig S6.**
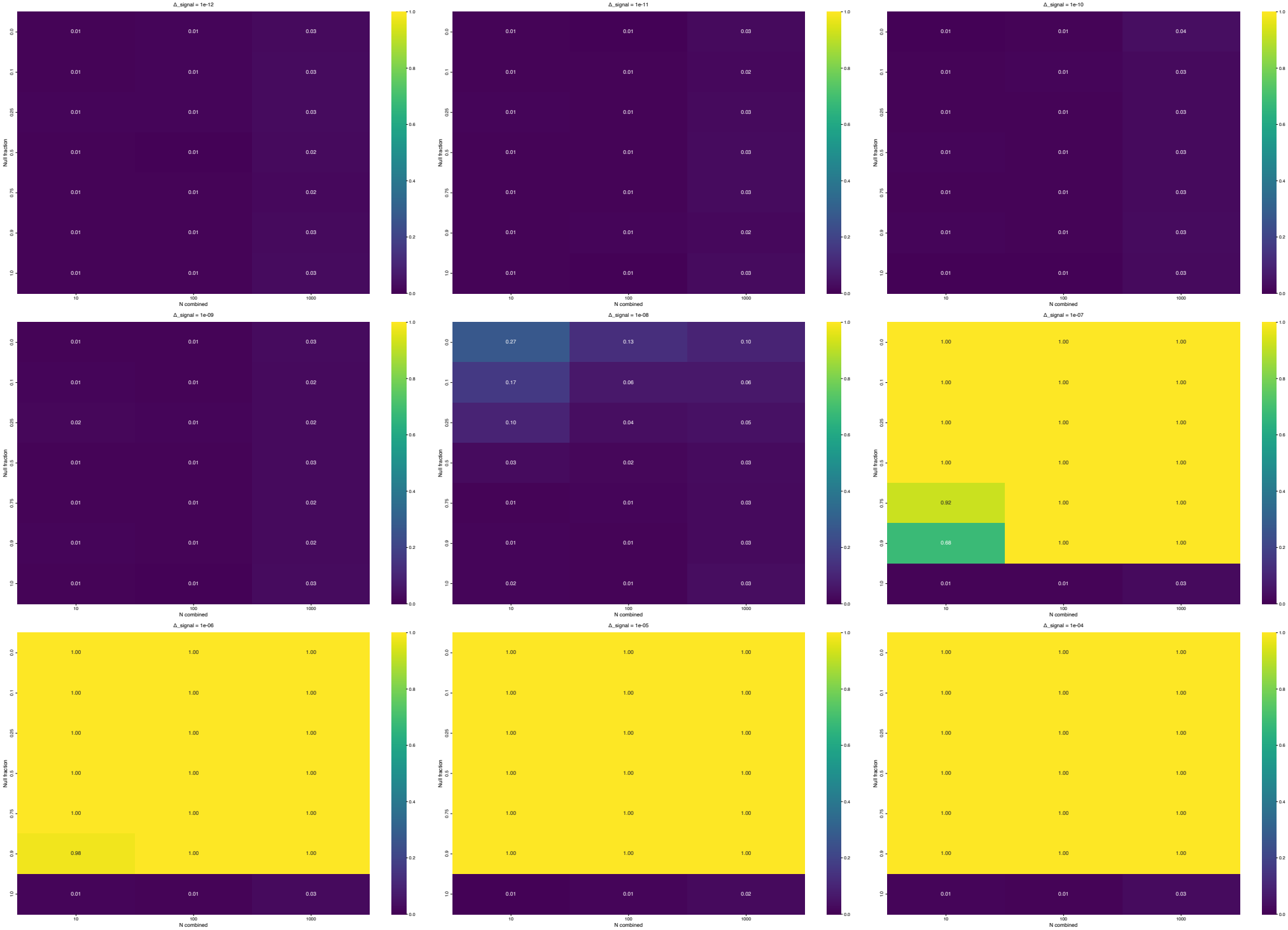
Power of the CCT combination in null–signal mixtures for CAD (Intermediate GH) at *p* < 0.01. As in Supplementary Fig. S5, at a nominal threshold of *p* < 0.01.

**Fig S7.**
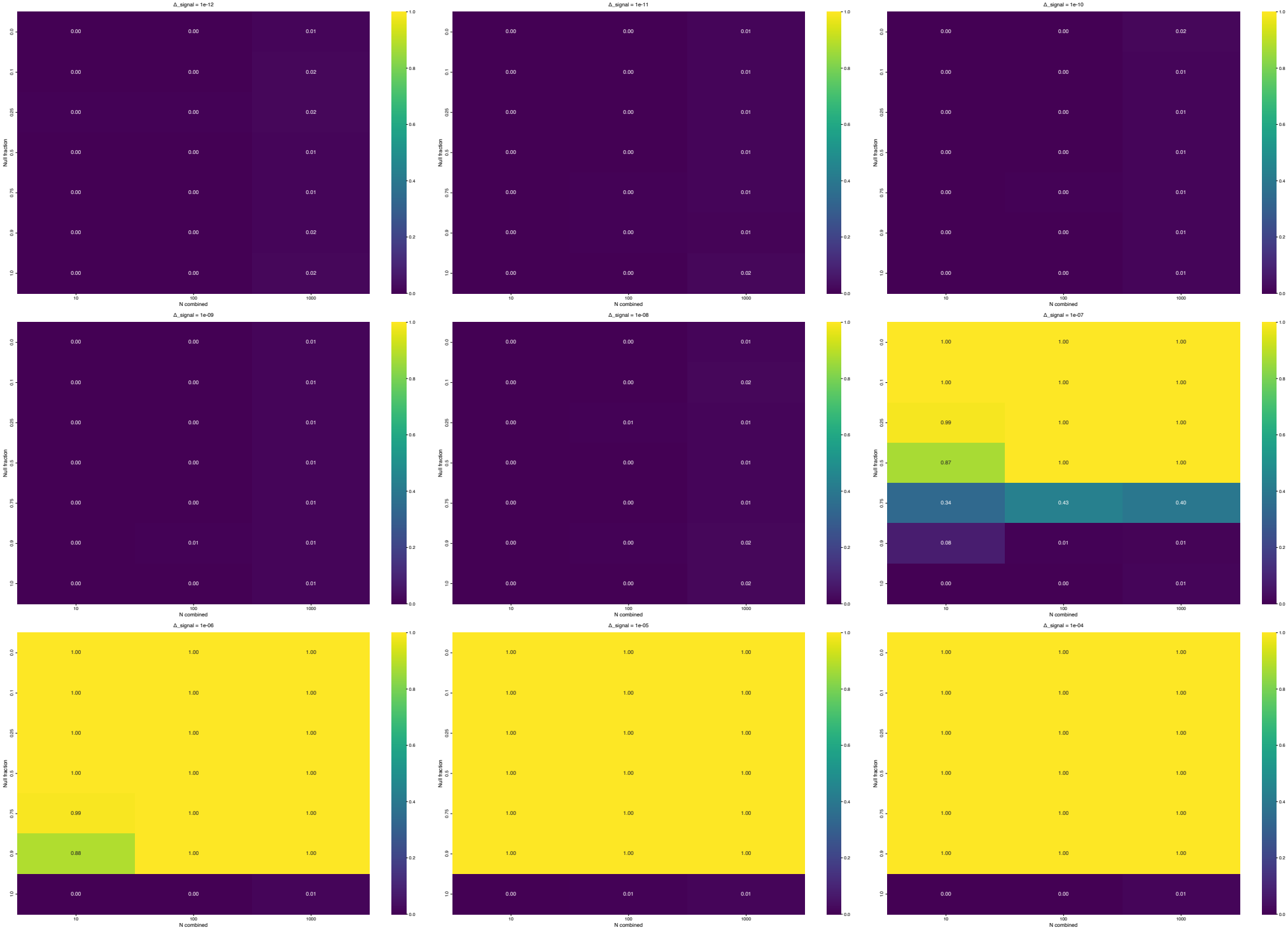
Power of the CCT combination in null–signal mixtures for CAD (Intermediate GH) at *p <* 0.001. As in Supplementary Fig. S5, at a nominal threshold of *p <* 0.001.

**Fig S8.**
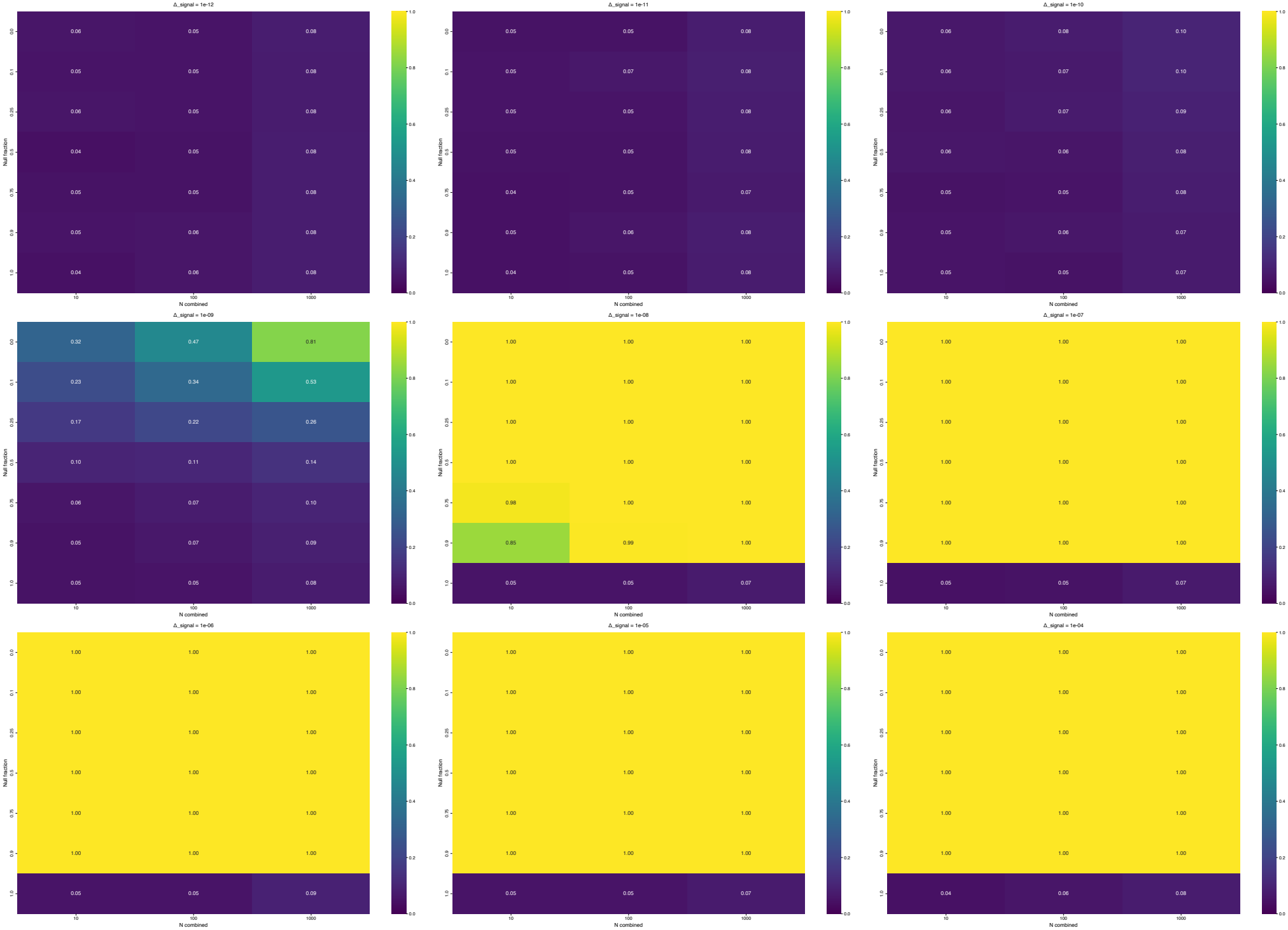
Power of the CCT combination in null–signal mixtures for RA (Low GH) at *p <* 0.05. Each mixture comprises *n* distinct held-out null SNPs, a fraction of which keep their observed *h*^2^ while the rest gain *h*^2^ Δ (absolute effect; Methods); SNP-level *p*-values are combined with CCT. Power is the fraction of 2,000 mixtures per configuration (1,000 per model replicate) with combined *p* below the threshold. Each heatmap is one value of Δ (10^−12^ to 10^−4^). Rows: fraction of the combined SNPs that are null (0 to 1). Columns: number of SNPs combined (*n* = 10, 100, 1,000). Color and annotation: power (0 to 1). The all-null row (null fraction 1) gives the type I error rate.

**Fig S9.**
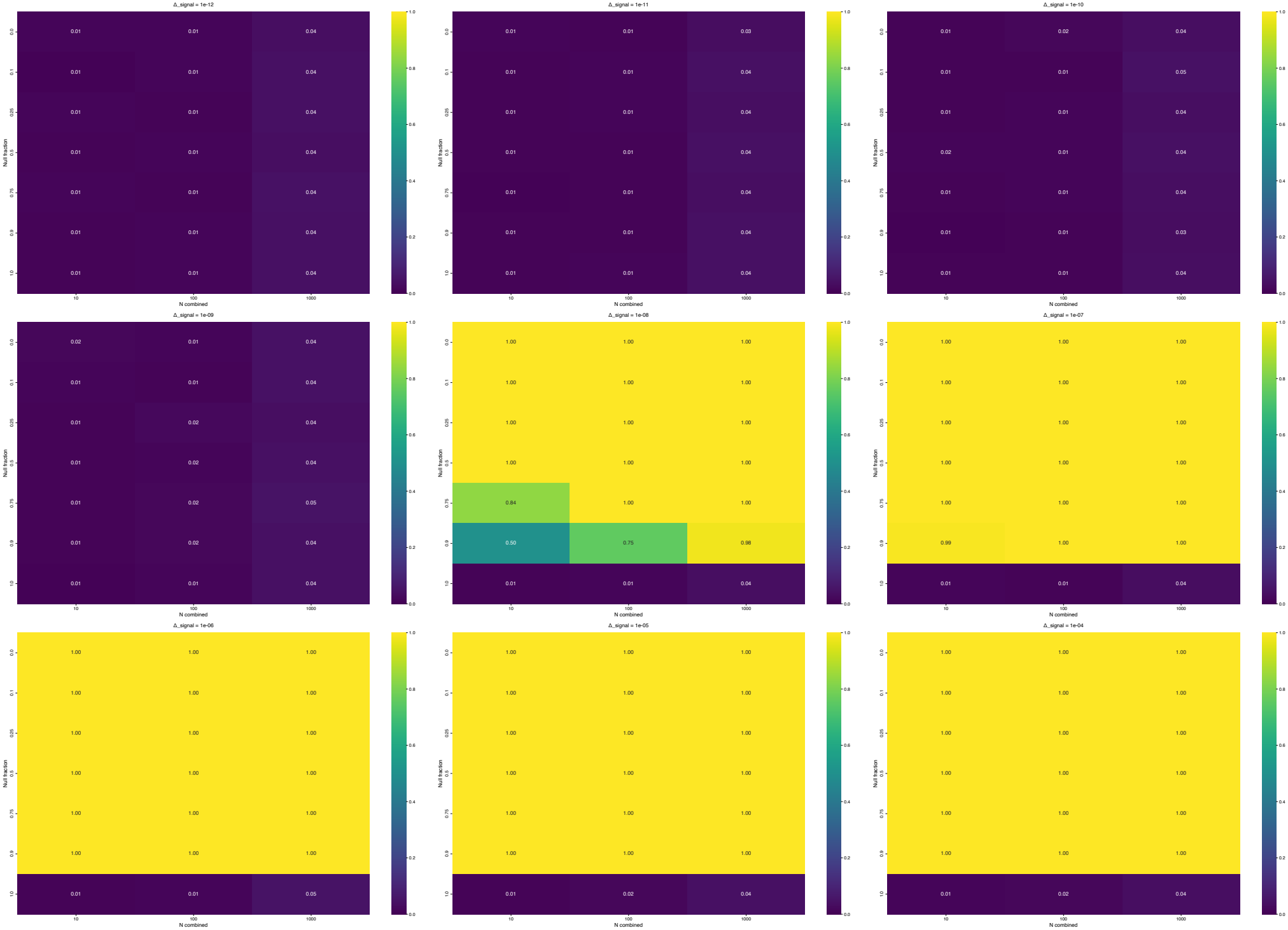
Power of the CCT combination in null–signal mixtures for RA (Low GH) at *p <* 0.01. As in Supplementary Fig. S8, at a nominal threshold of *p <* 0.01.

**Fig S10.**
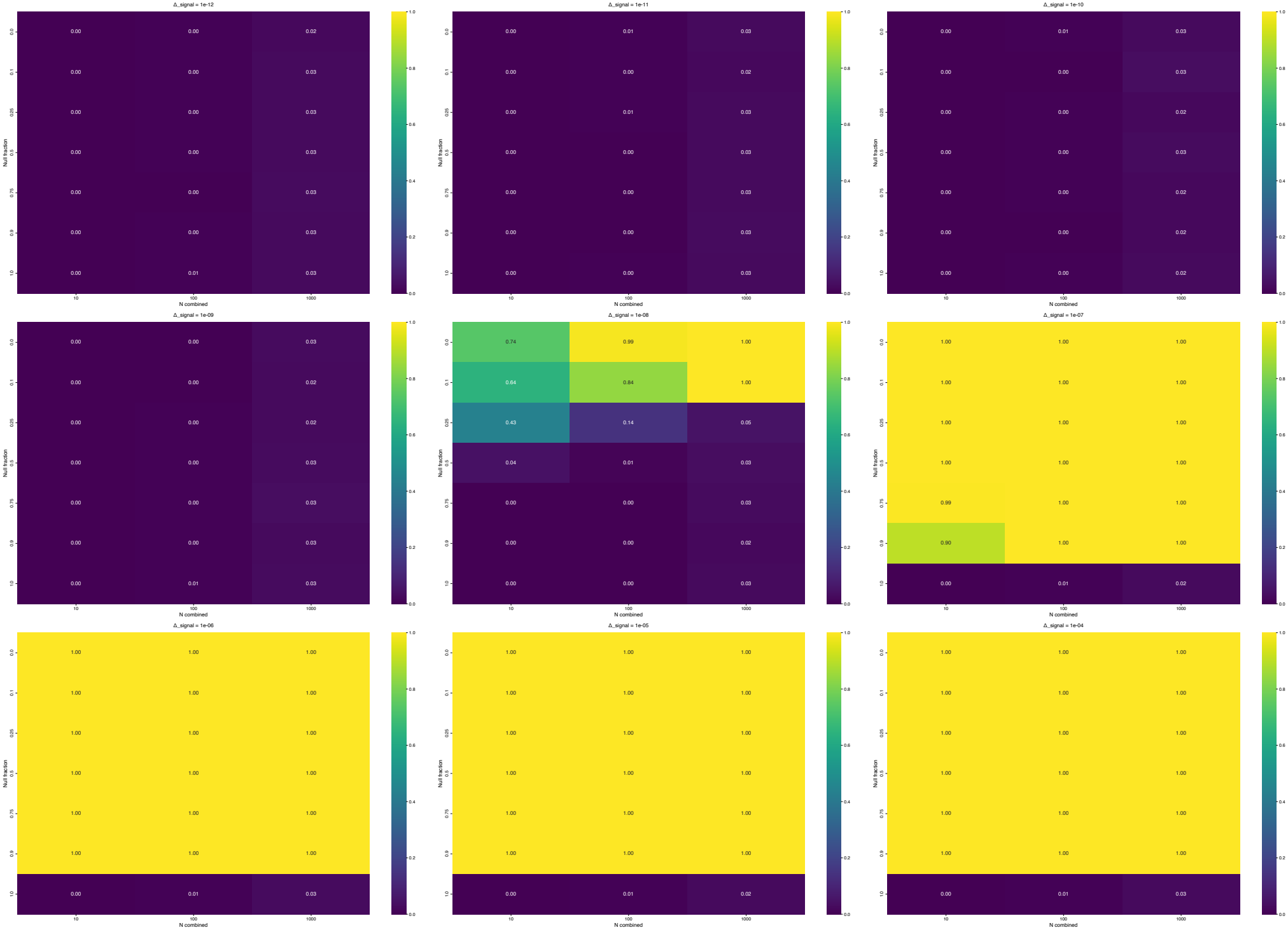
Power of the CCT combination in null–signal mixtures for RA (Low GH) at *p <* 0.001. As in Supplementary Fig. S8, at a nominal threshold of *p <* 0.001.

**Fig S11.**
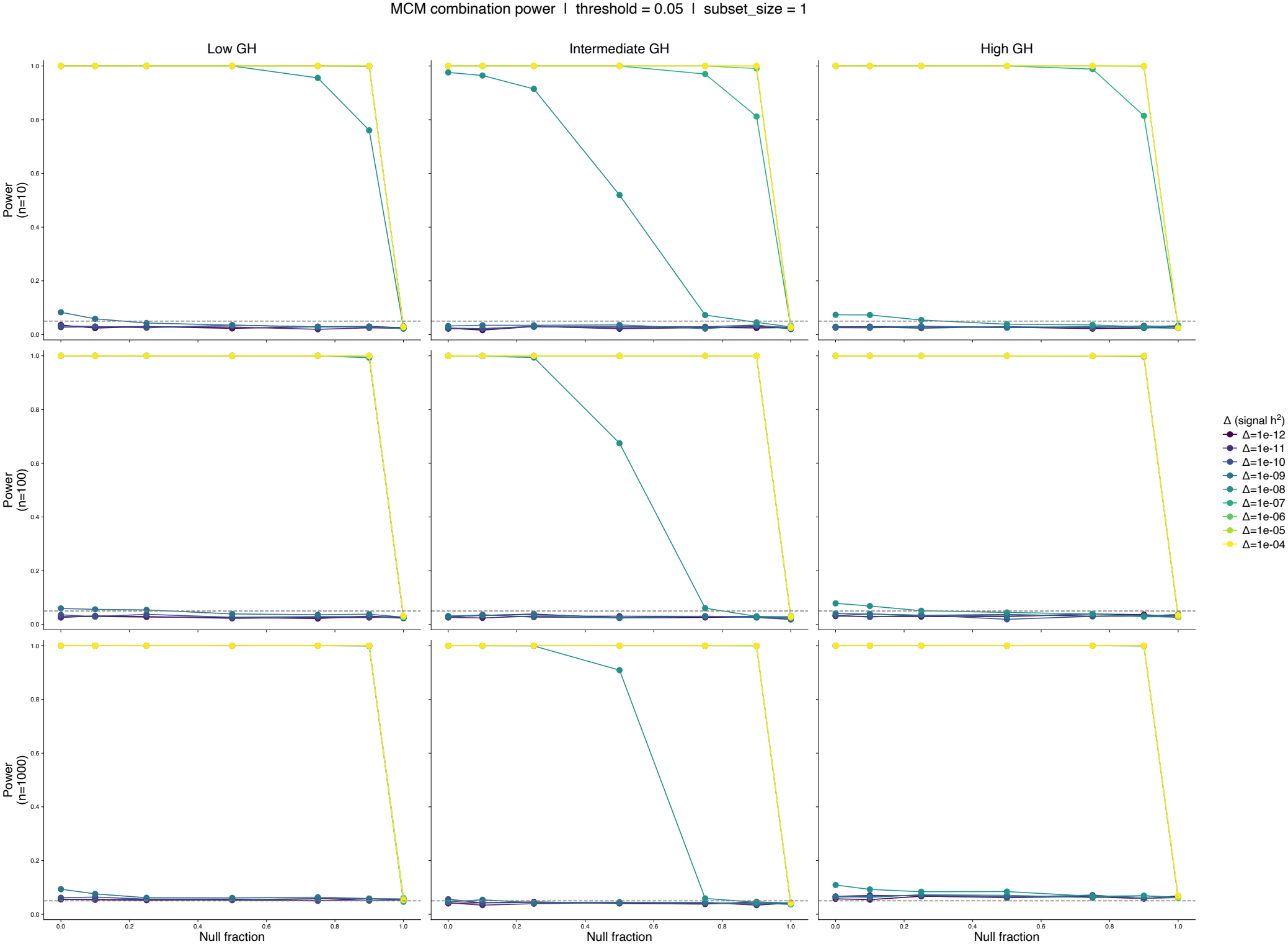
MCM power summary across phenotypes and combination sizes (annotation subset size = 1; *p <* 0.05). As in Supplementary Fig. S1, with SNP-level *p*-values combined by MCM instead of CCT; the same mixtures are used.

**Fig S12.**
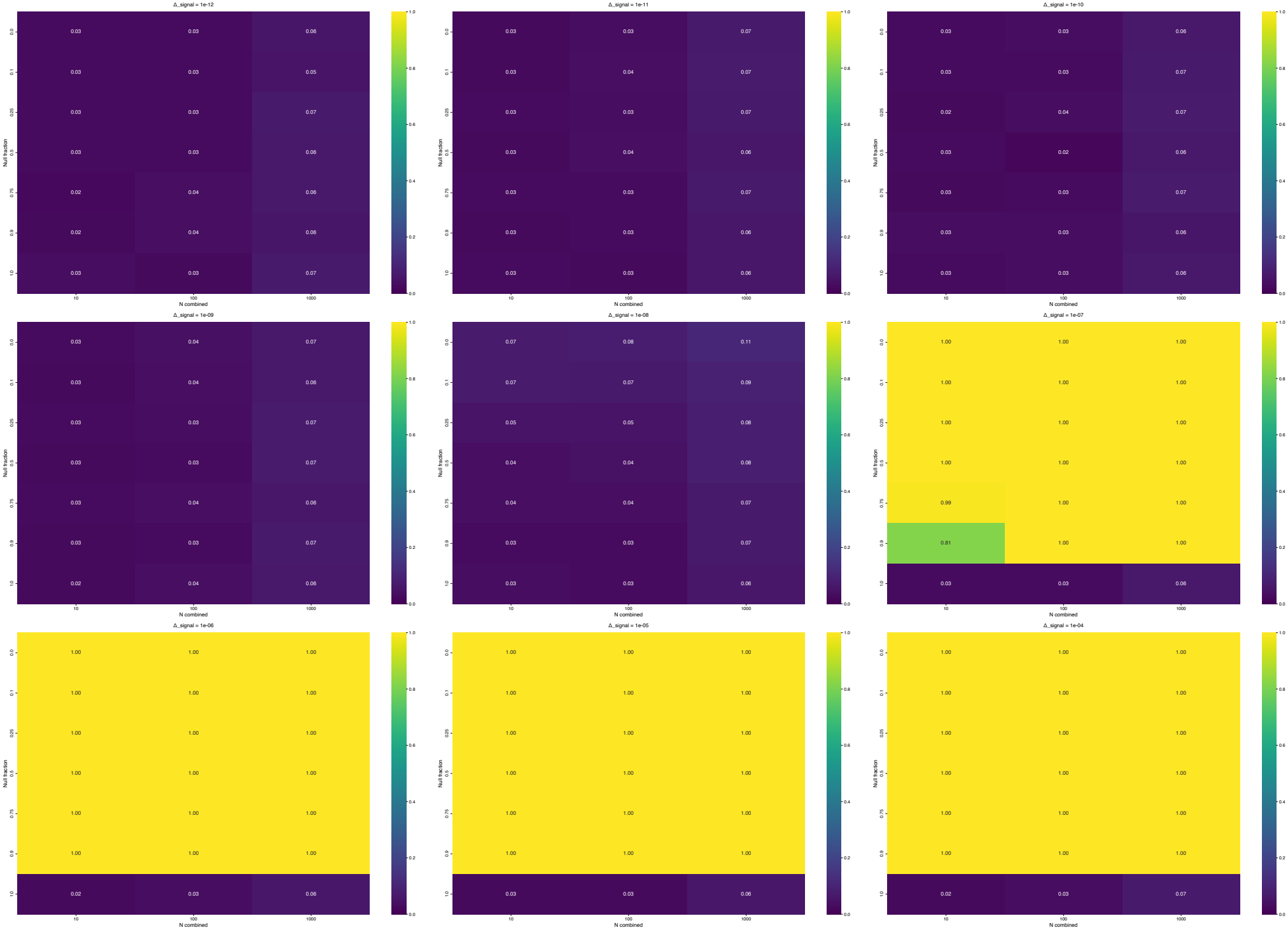
MCM power under null–signal mixtures for LipoA (High GH) at *p <* 0.05. As in Supplementary Fig. S2, with SNP-level *p*-values combined by MCM instead of CCT; the same mixtures are used.

**Fig S13.**
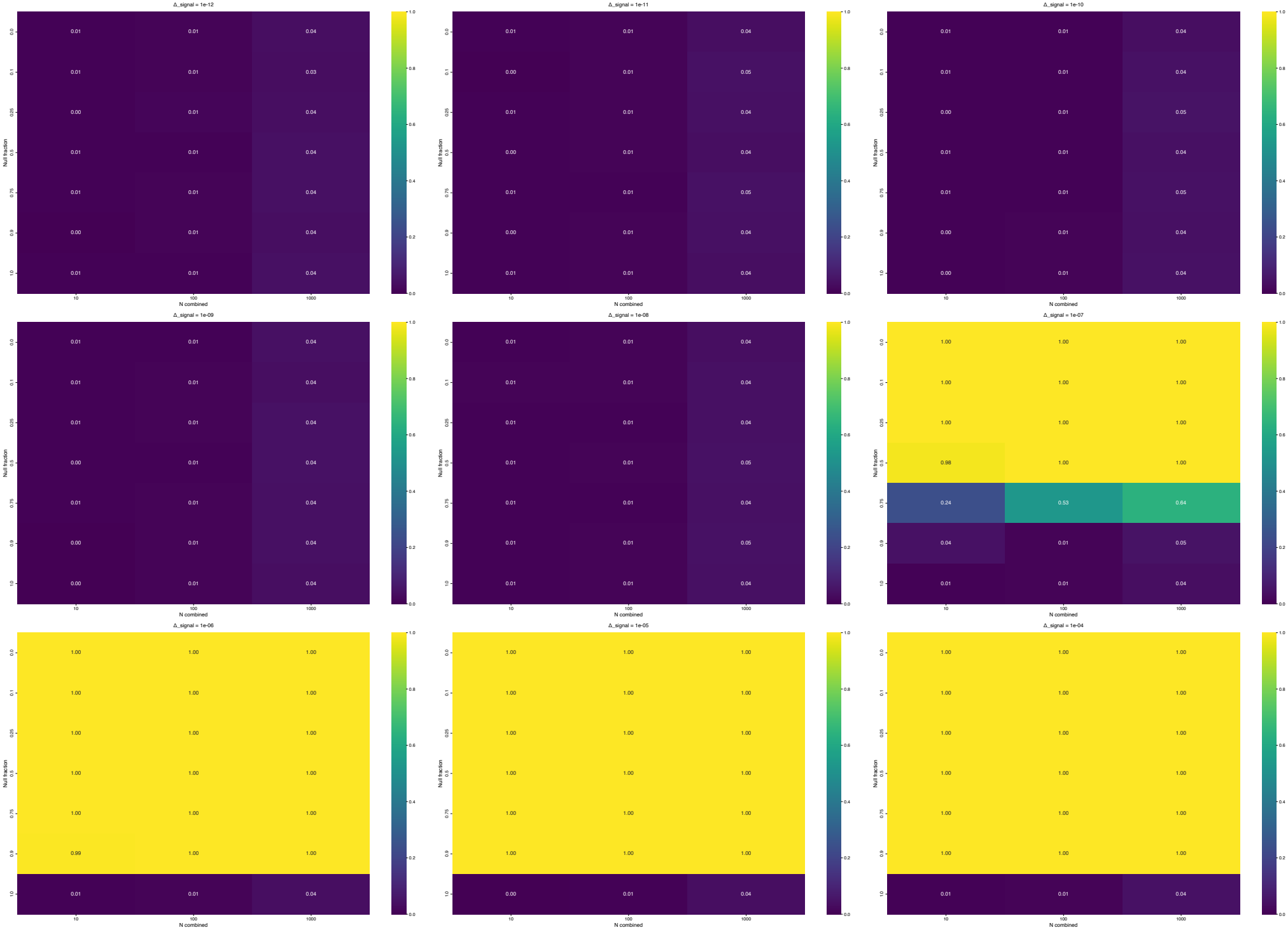
MCM power under null–signal mixtures for LipoA (High GH) at *p <* 0.01. As in Supplementary Fig. S3, with SNP-level *p*-values combined by MCM instead of CCT; the same mixtures are used.

**Fig S14.**
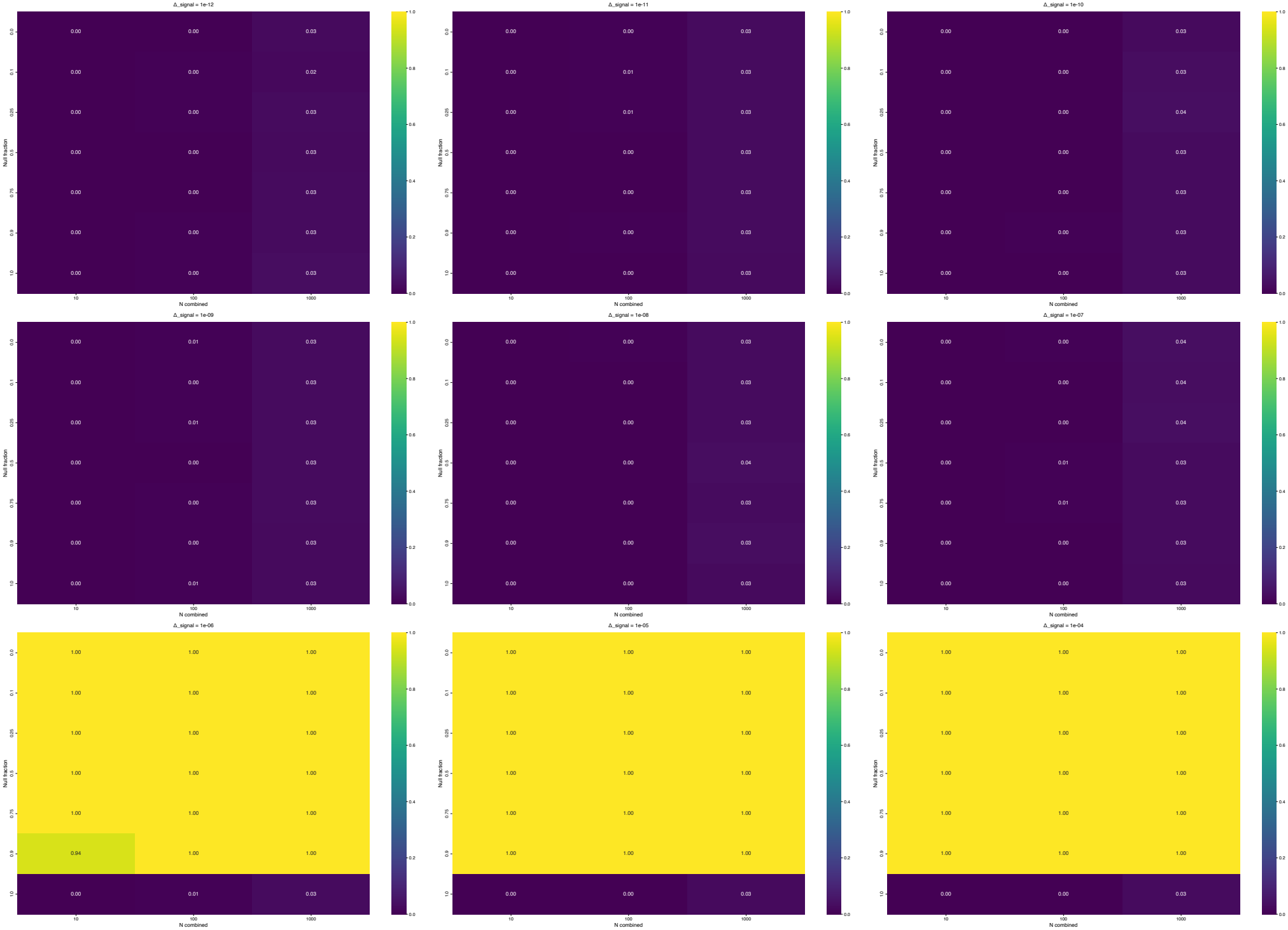
MCM power under null–signal mixtures for LipoA (High GH) at *p <* 0.001. As in Supplementary Fig. S4, with SNP-level *p*-values combined by MCM instead of CCT; the same mixtures are used.

**Fig S15.**
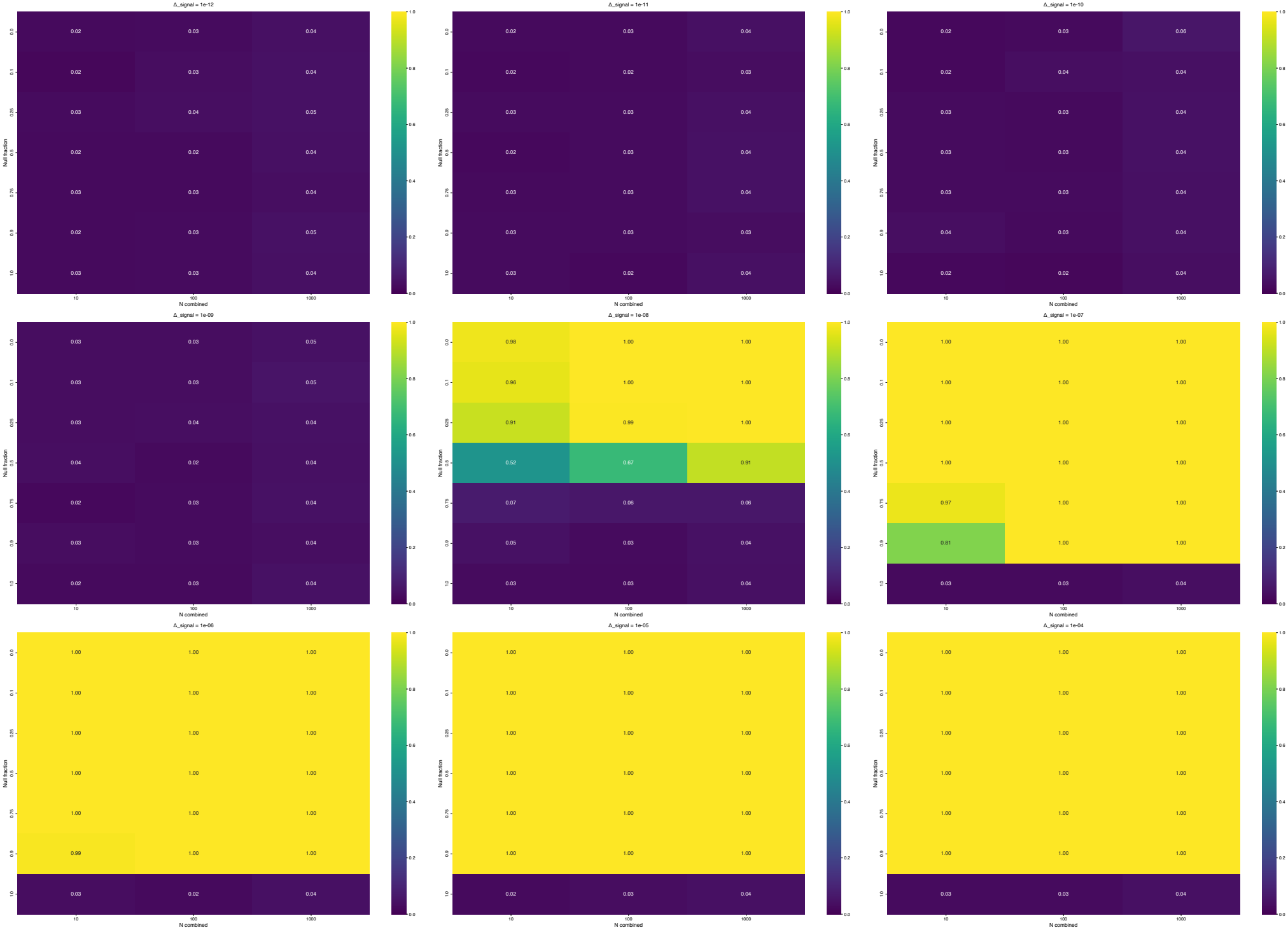
MCM power under null–signal mixtures for CAD (Intermediate GH) at *p <* 0.05. As in Supplementary Fig. S5, with SNP-level *p*-values combined by MCM instead of CCT; the same mixtures are used.

**Fig S16.**
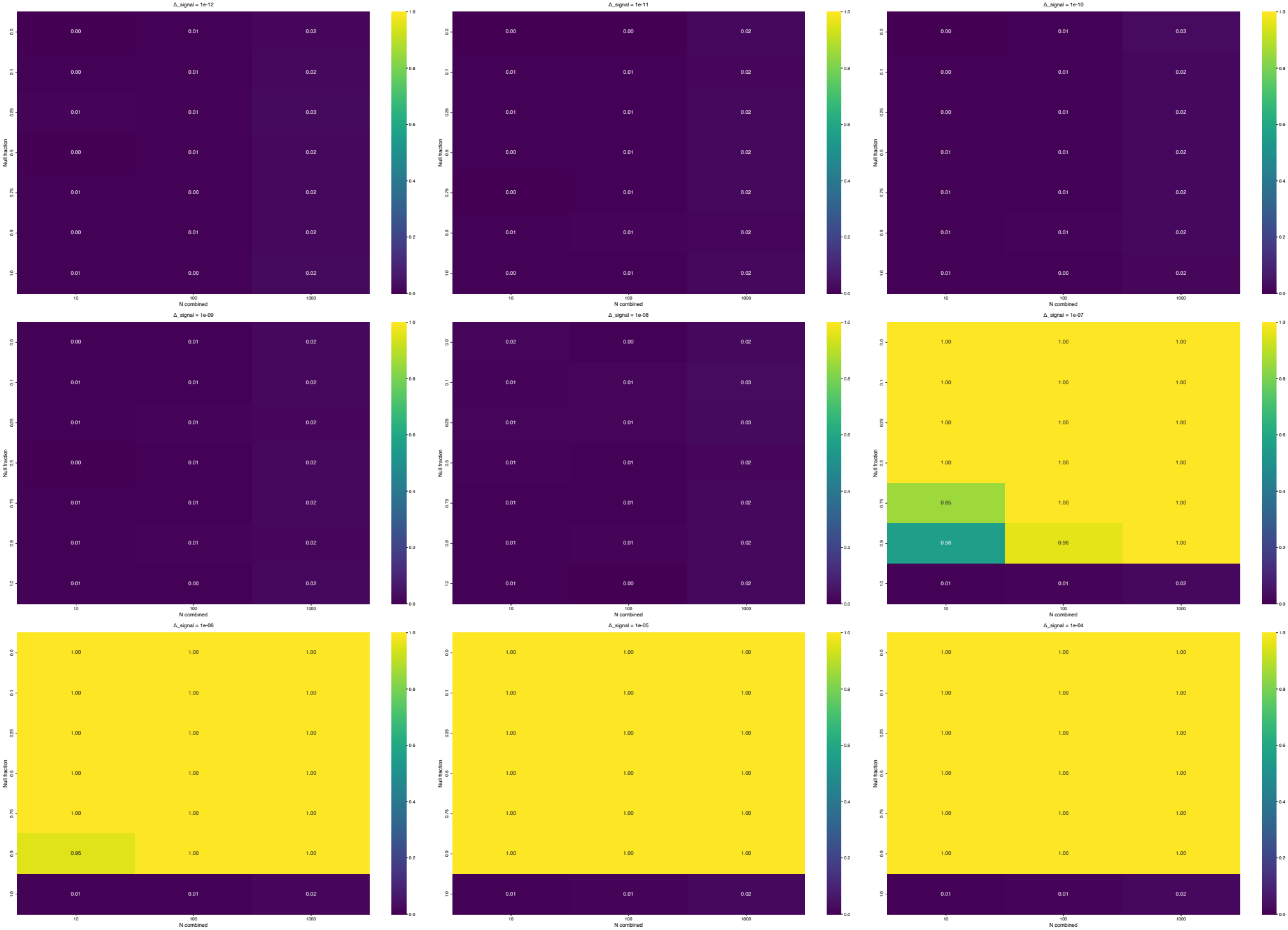
MCM power under null–signal mixtures for CAD (Intermediate GH) at *p <* 0.01. As in Supplementary Fig. S6, with SNP-level *p*-values combined by MCM instead of CCT; the same mixtures are used.

**Fig S17.**
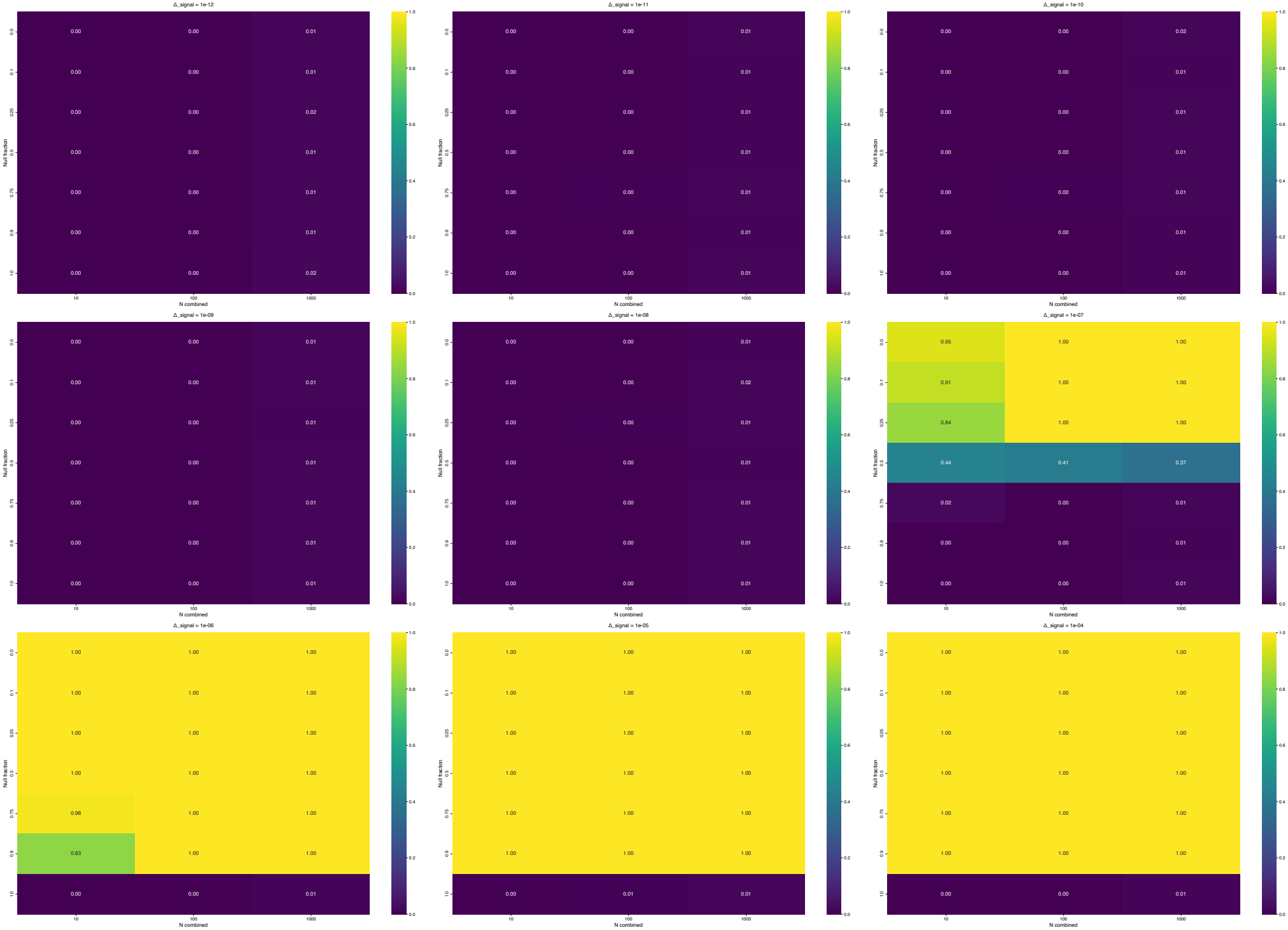
MCM power under null–signal mixtures for CAD (Intermediate GH) at *p <* 0.001. As in Supplementary Fig. S7, with SNP-level *p*-values combined by MCM instead of CCT; the same mixtures are used.

**Fig S18.**
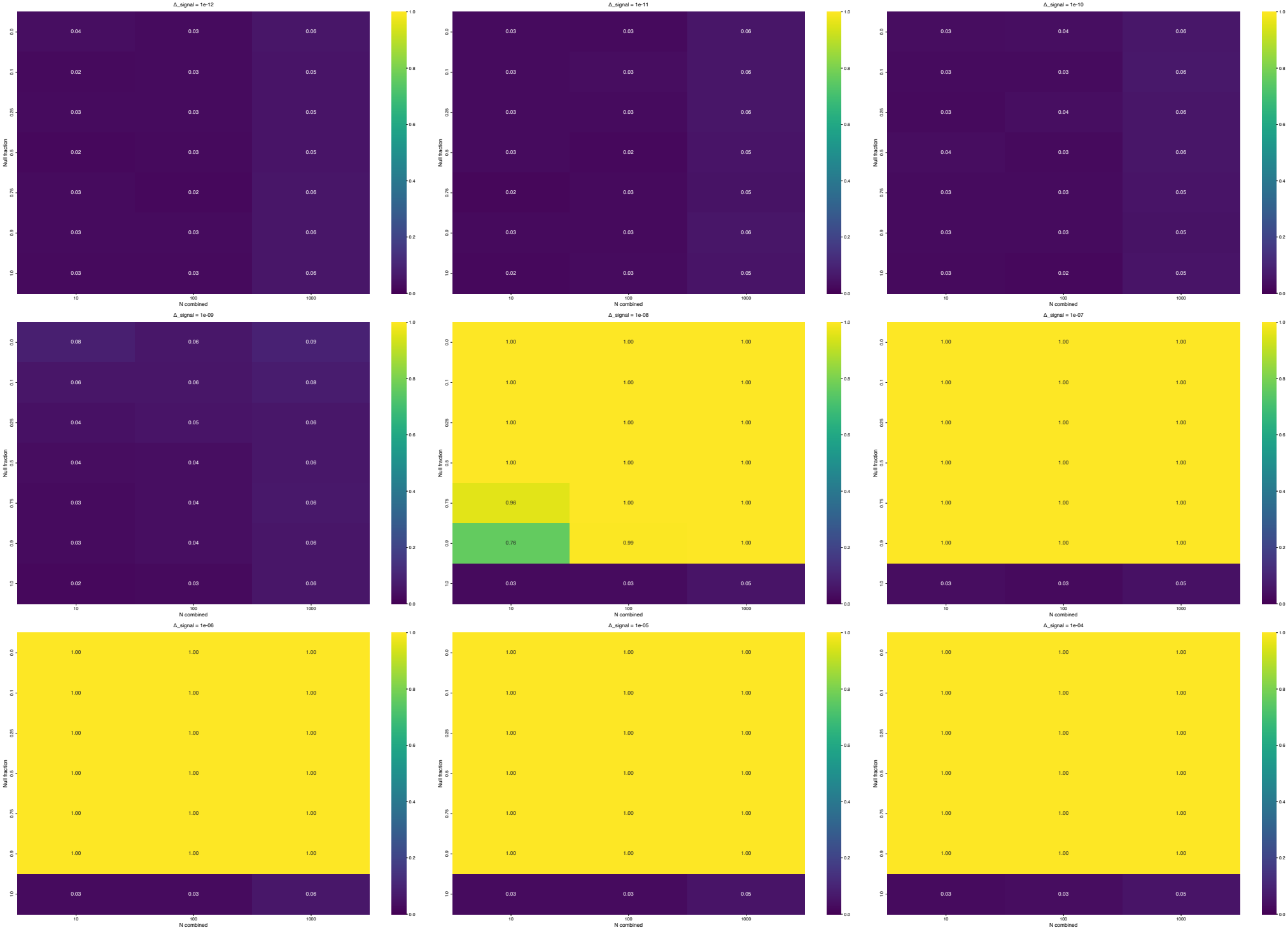
MCM power under null–signal mixtures for RA (Low GH) at *p <* 0.05. As in Supplementary Fig. S8, with SNP-level *p*-values combined by MCM instead of CCT; the same mixtures are used.

**Fig S19.**
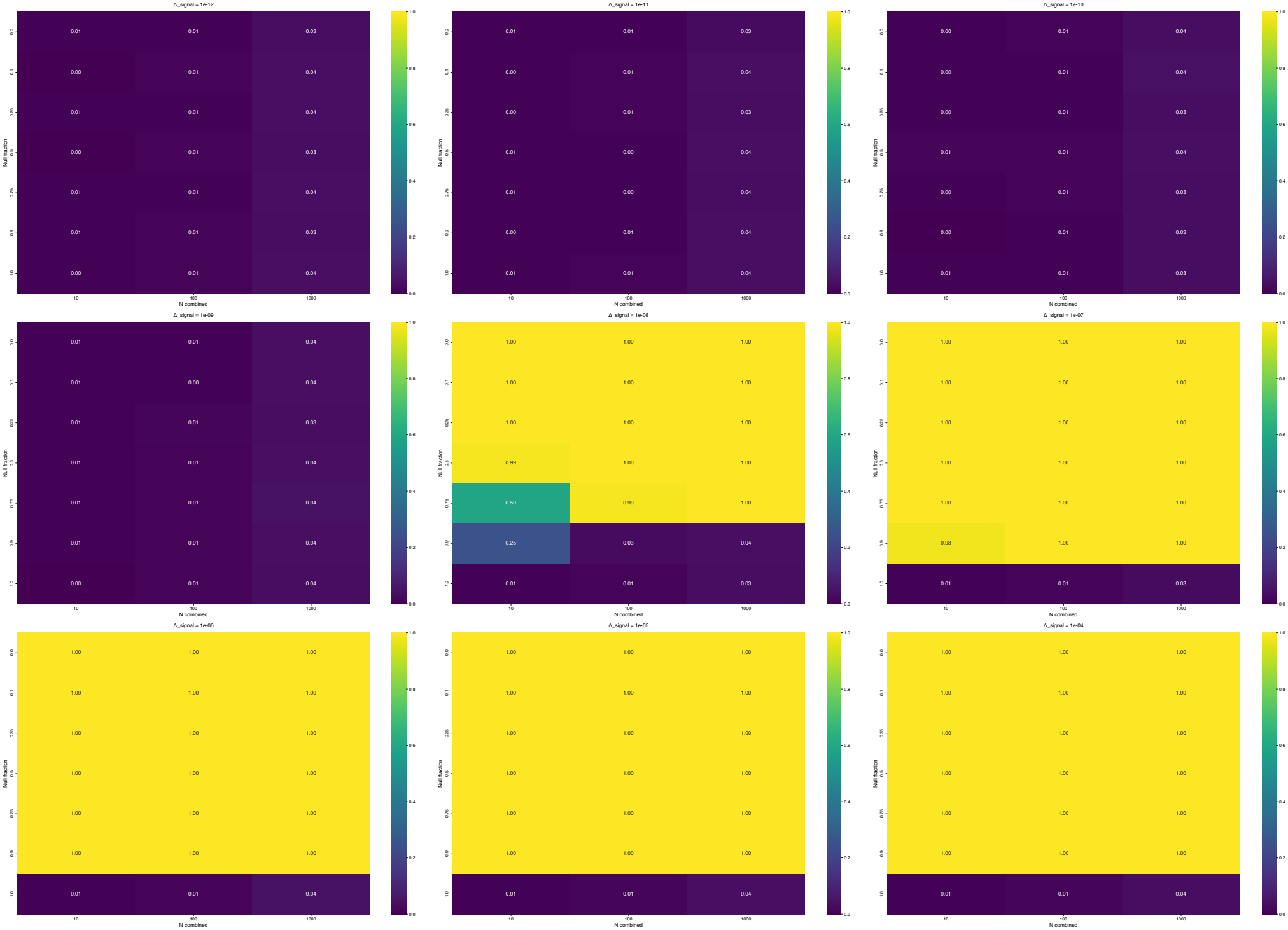
MCM power under null–signal mixtures for RA (Low GH) at *p <* 0.01. As in Supplementary Fig. S9, with SNP-level *p*-values combined by MCM instead of CCT; the same mixtures are used.

**Fig S20.**
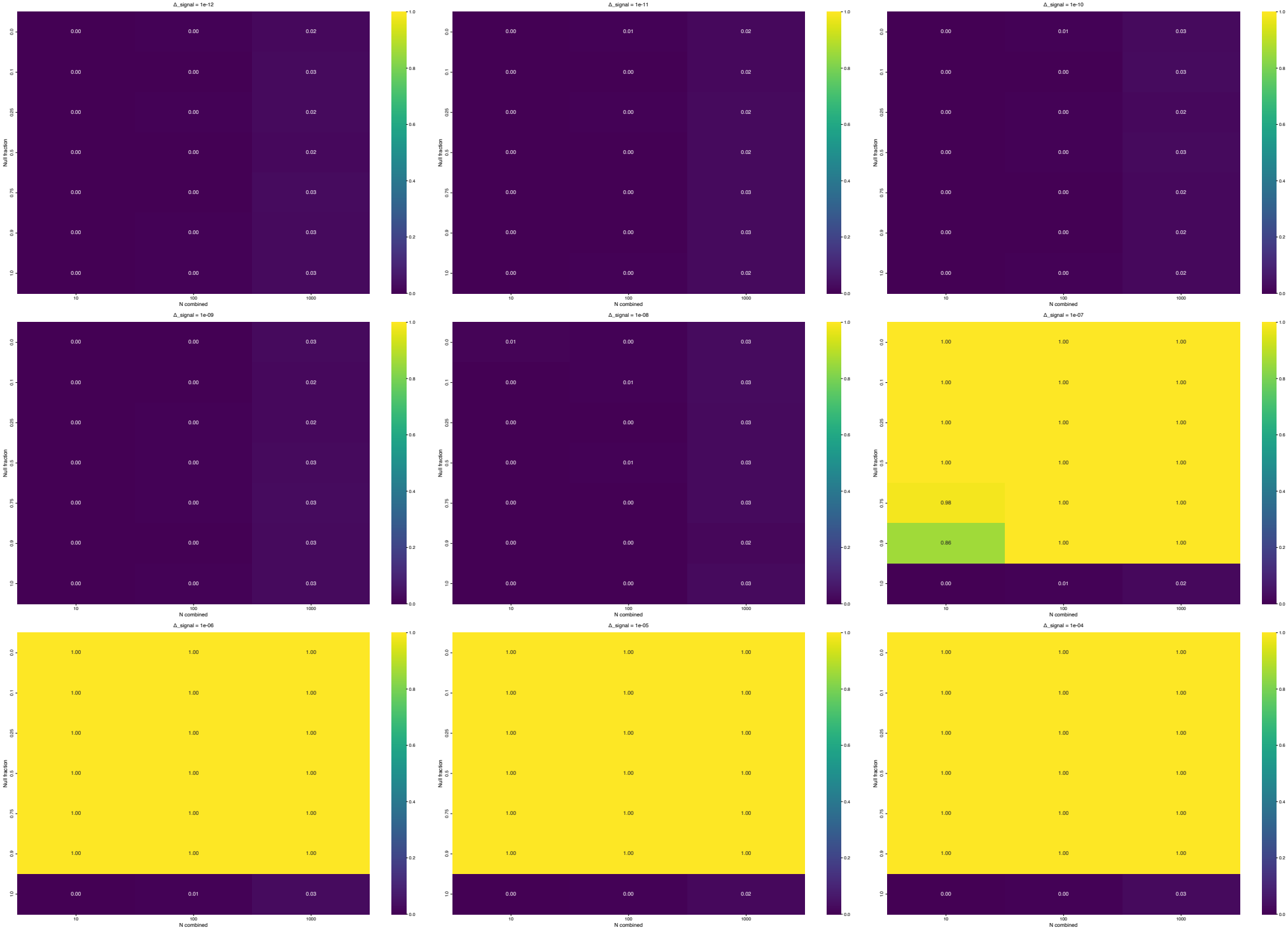
MCM power under null–signal mixtures for RA (Low GH) at *p <* 0.001. As in Supplementary Fig. S10, with SNP-level *p*-values combined by MCM instead of CCT; the same mixtures are used.

**Fig S21.**
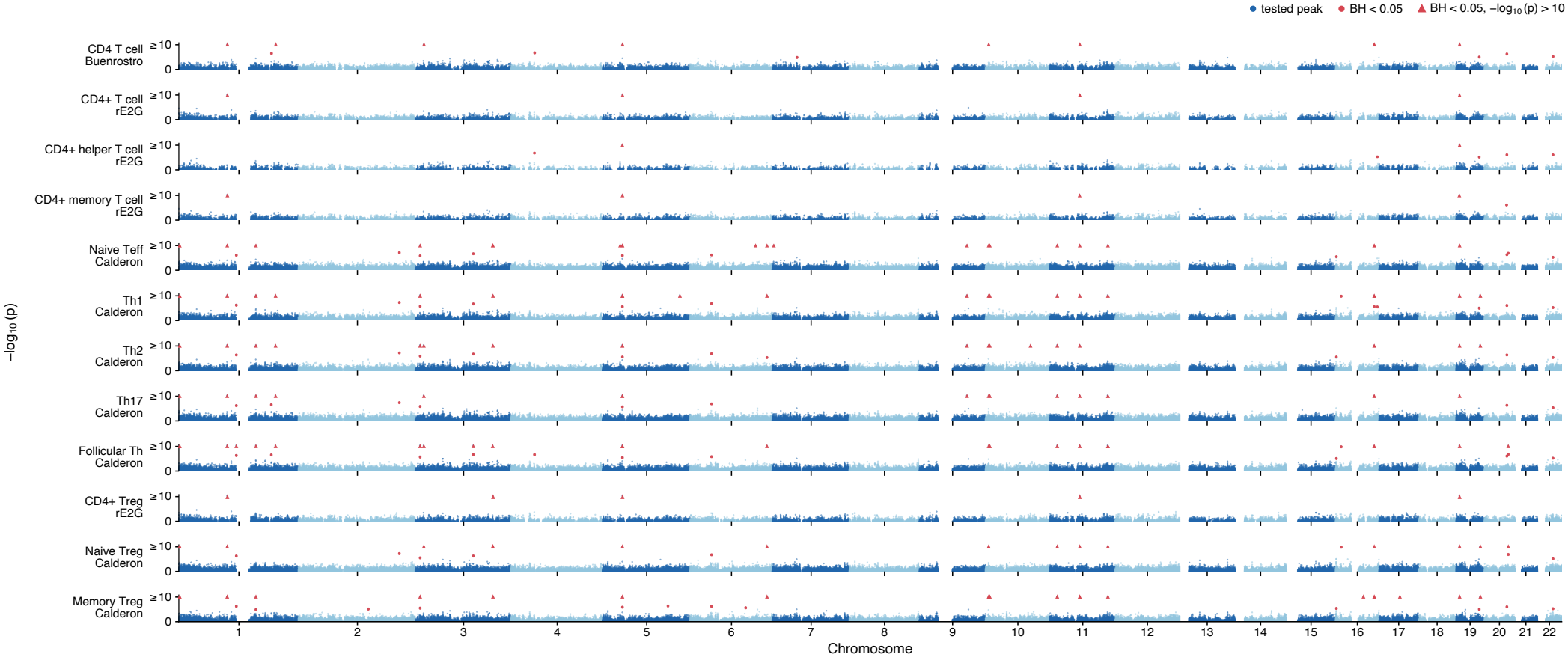
Genome-wide peak-level THETA significance for all 12 CD4 T-cell and Treg-related tracks. Each row is one CD4/Treg peak set from the Buenrostro, Calderon, and rE2G atlases; each point is a tested peak positioned by genomic coordinate, with *y* = − log_10_(*p*) capped at 10 (triangles mark peaks above the cap) and red points passing BH correction at 5% FDR within the peak set. This is the complete track set; the subset with significant signal at the *IL2RA* locus is shown in the main text (Fig. 3d).

**Fig S22.**
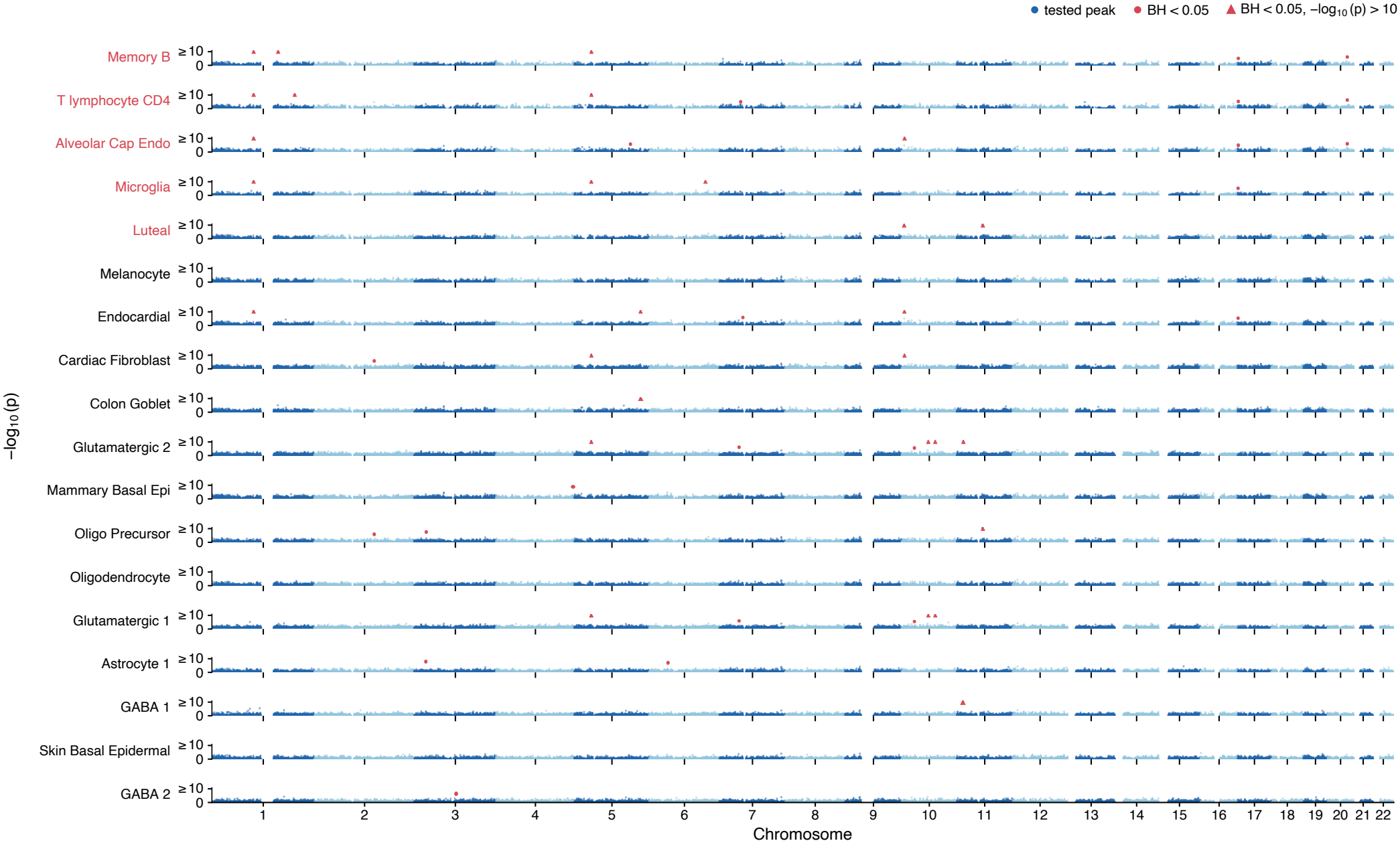
Genome-wide peak-level THETA significance for the 18 CATLAS cell types. Rows are the cell types of Fig. 3a–b, ordered by S-LDSC joint-model enrichment; red labels mark cell types with S-LDSC *p <* 0.05. Each point is a tested peak positioned by genomic coordinate, with *y* = − log_10_(*p*) capped at 10 (triangles mark peaks above the cap); red points pass BH correction at 5% FDR within the cell type.

**Fig S23.**
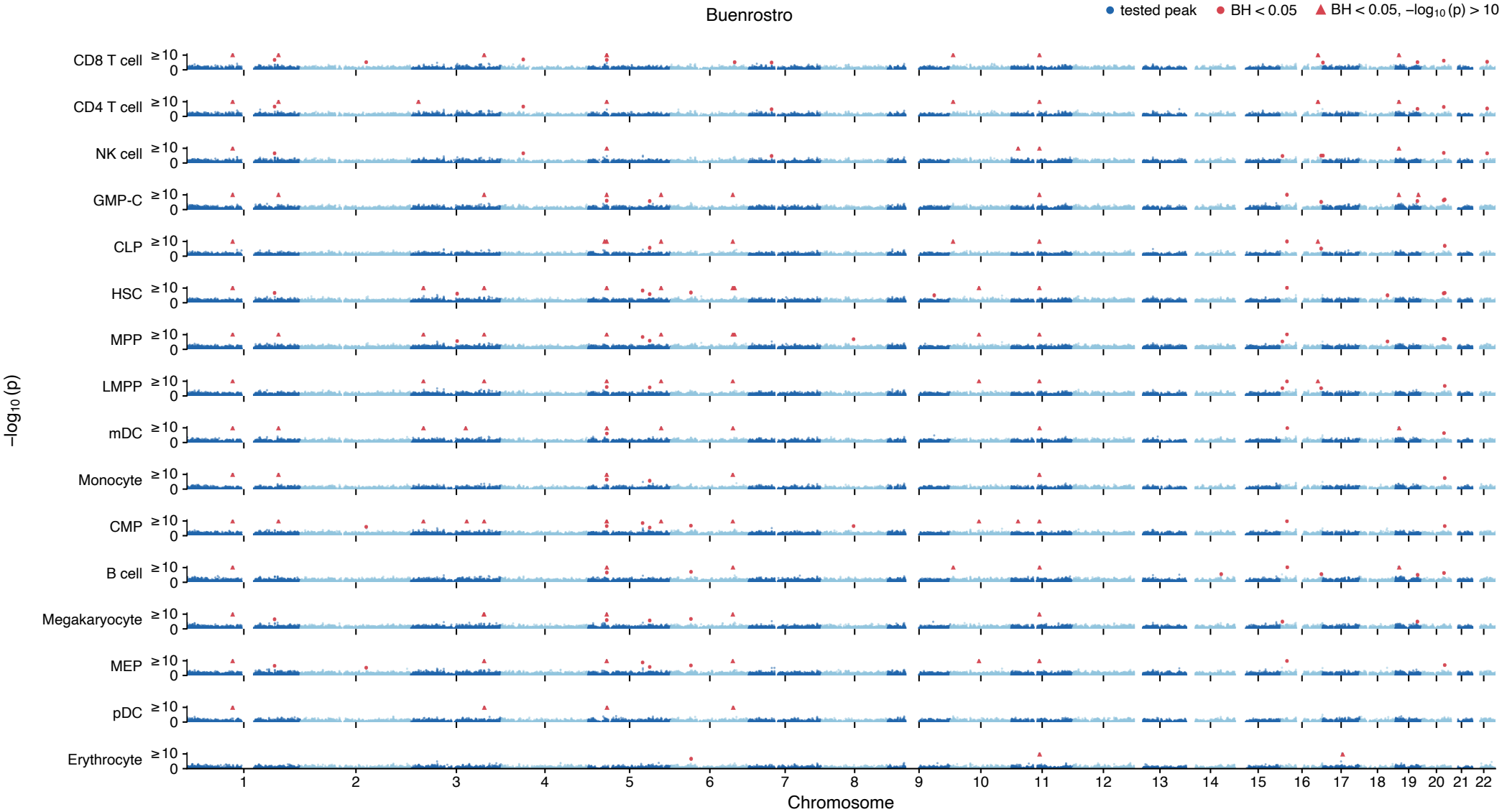
Genome-wide peak-level THETA significance for the 16 Buenrostro hematopoietic peak sets. Rows are ordered by BH pass rate (Fig. 3c); axes and colors as in Supplementary Fig. S22.

**Fig S24.**
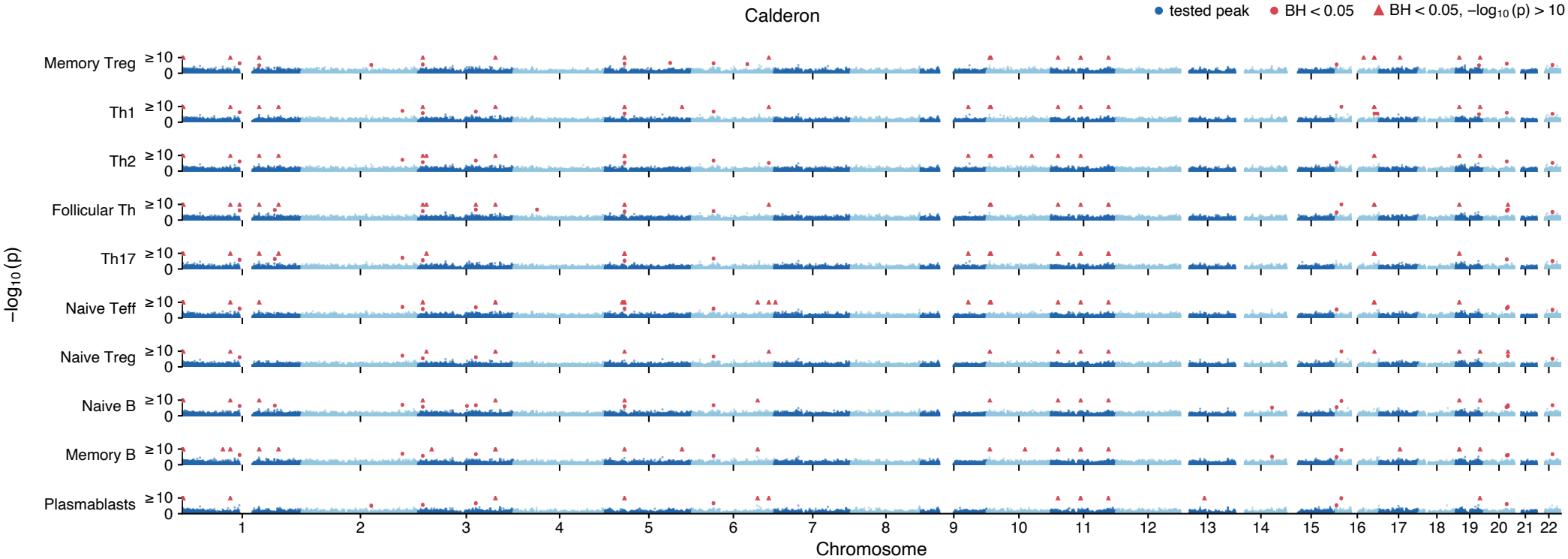
Genome-wide peak-level THETA significance for the 10 Calderon immune-cell peak sets. As in Supplementary Fig. S23.

**Fig S25.**
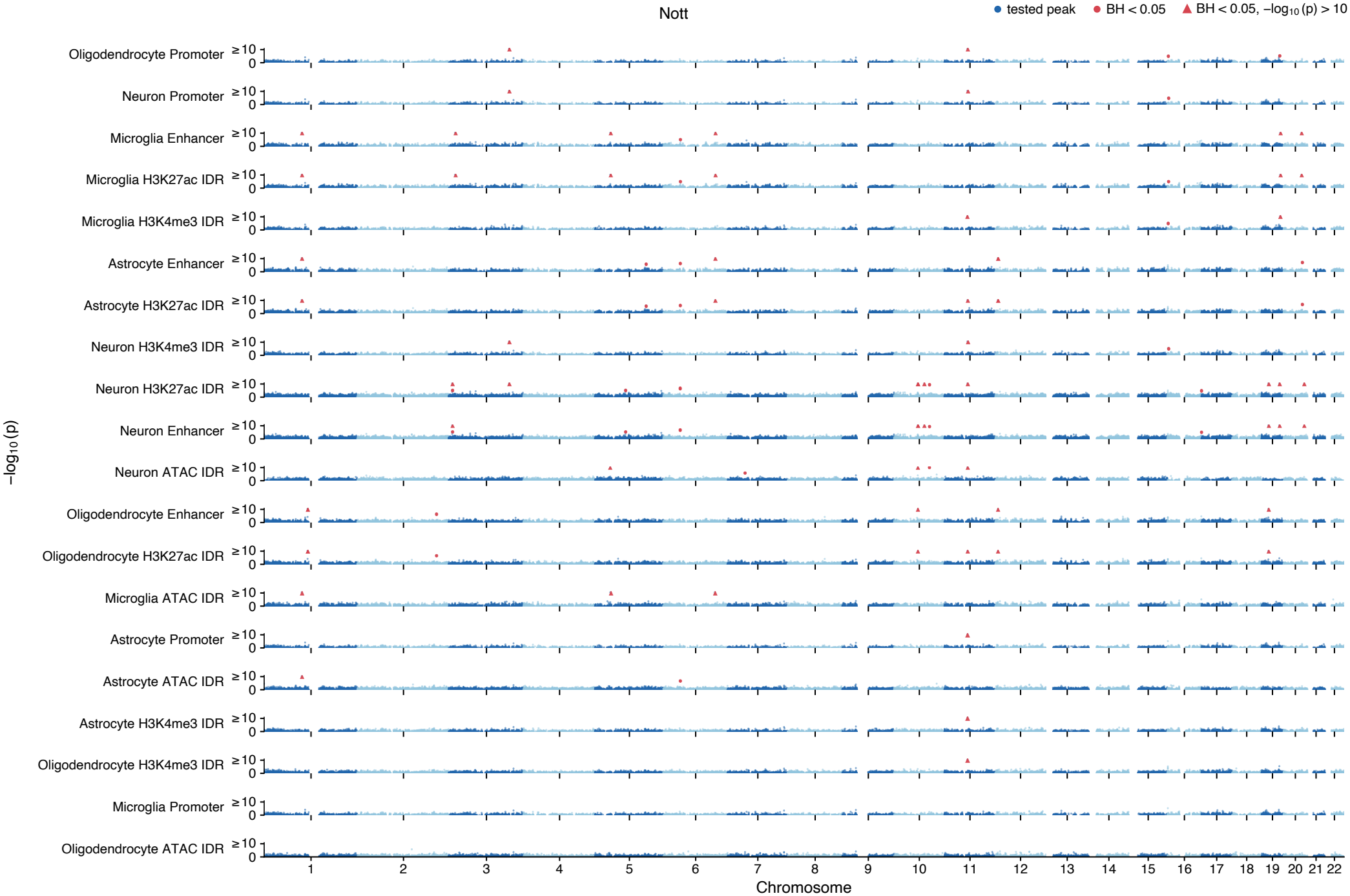
Genome-wide peak-level THETA significance for the 20 Nott brain-cell epigenomic peak sets. As in Supplementary Fig. S23.

**Fig S26.**
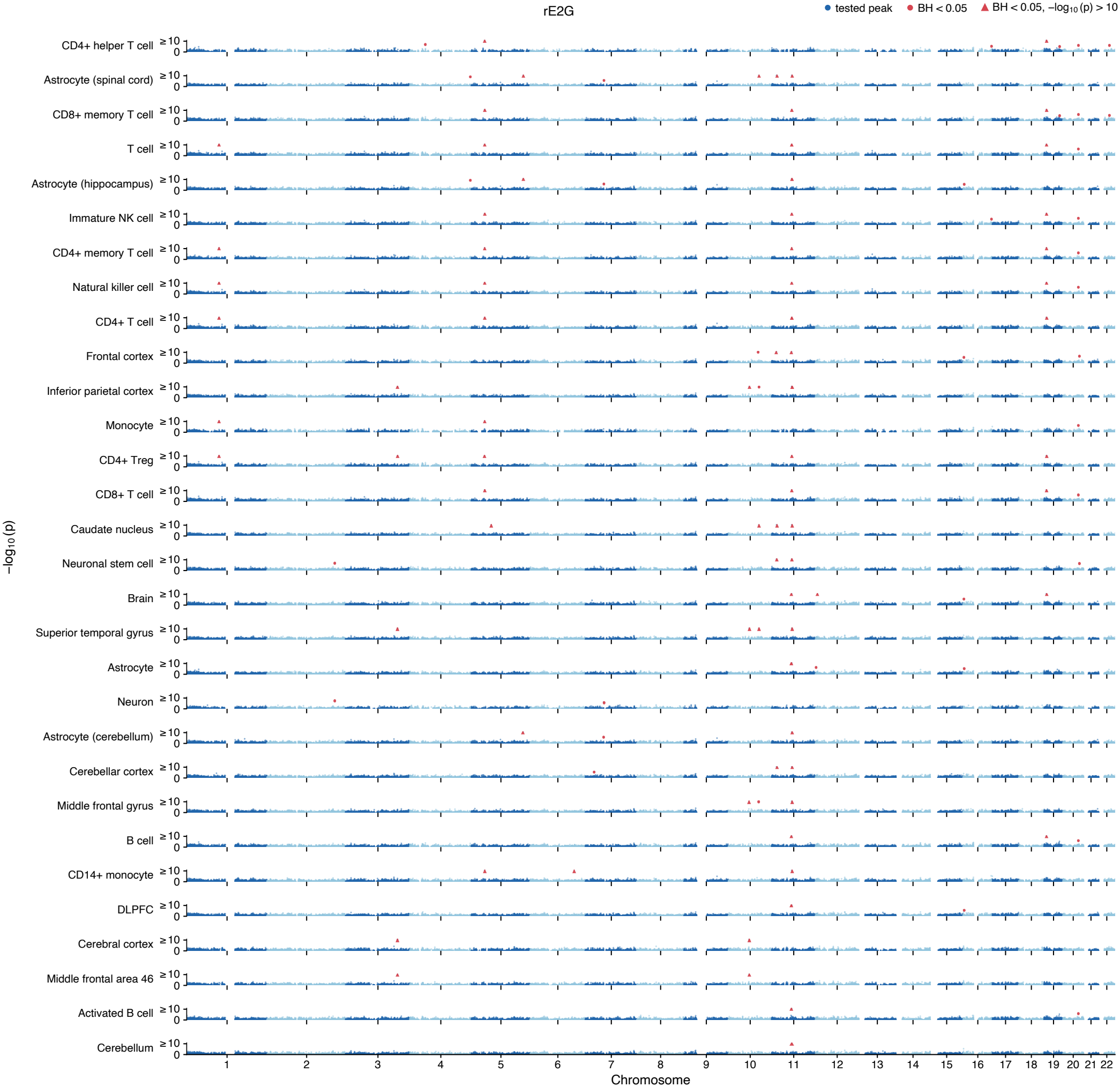
Genome-wide peak-level THETA significance for the 30 ENCODE rE2G enhancer sets. As in Supplementary Fig. S23.

**Fig S27.**
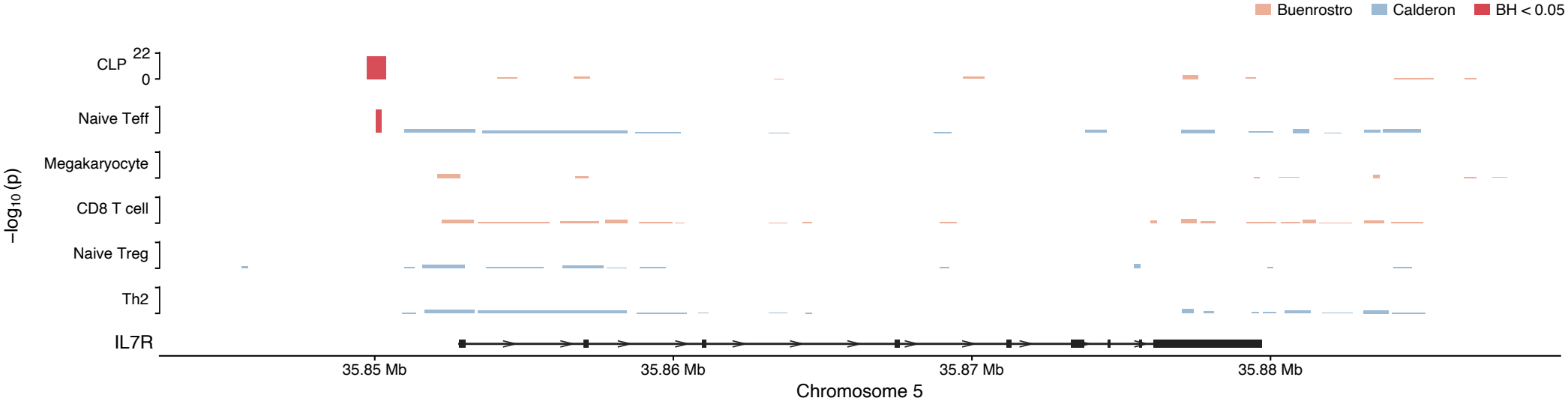
Locus-level THETA signal at *IL7R*. Browser view of peak-level THETA signal around *IL7R* (±10 kb) across the external peak sets. Tracks are the peak sets with a BH-significant peak in the window, filled up to six tracks with the peak sets that have the smallest *p*-value in the window, ordered by atlas; bar height is − log_10_(*p*), bars are colored by atlas, and red bars pass BH correction at 5% FDR within their peak set (genome-wide). The gene model (GENCODE v47lift37) is shown below.

**Fig S28.**
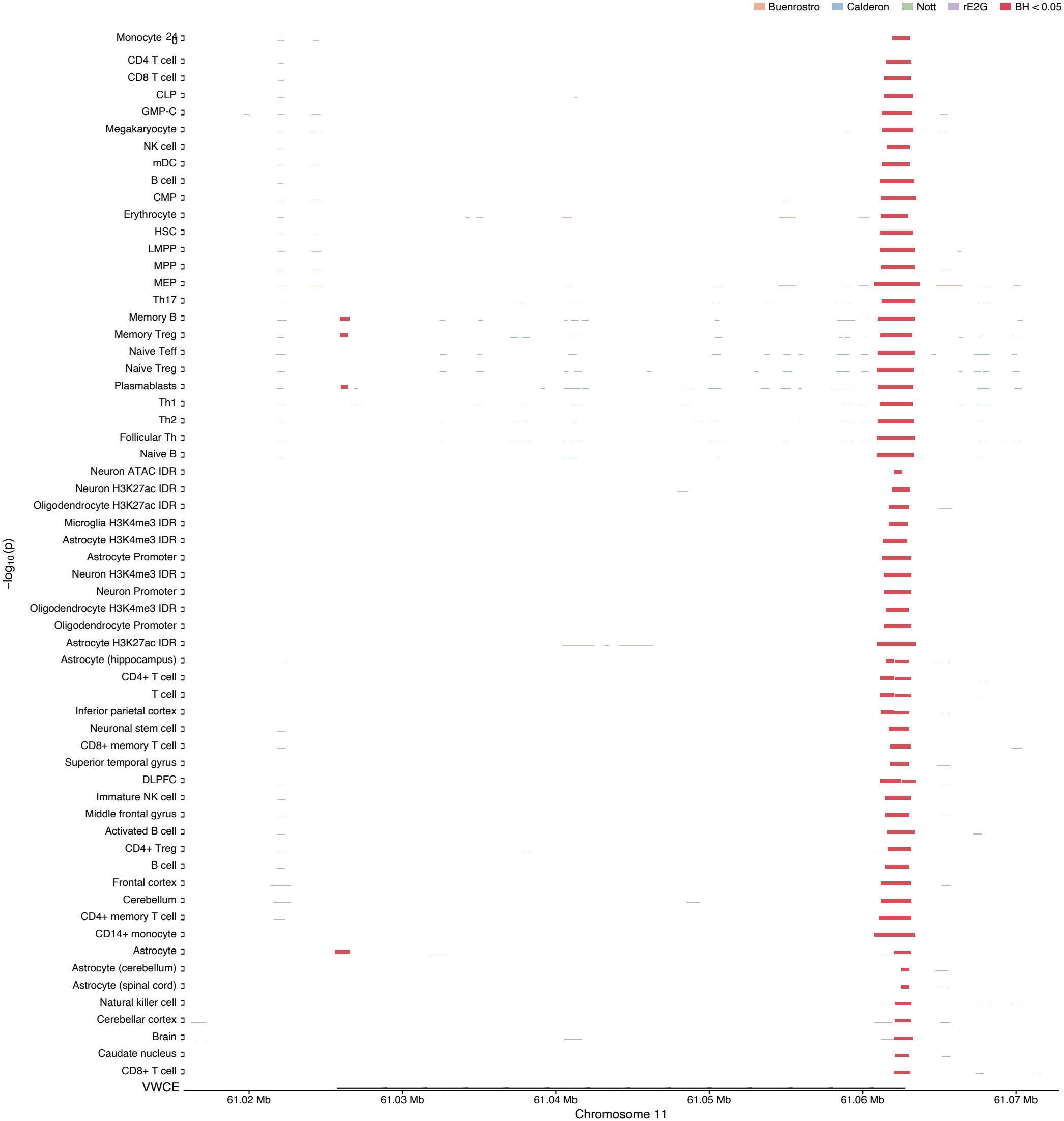
Locus-level THETA signal at *VWCE*. Browser view of peak-level THETA signal around *VWCE* (±10 kb) across the external peak sets. Tracks are the peak sets with a BH-significant peak in the window, ordered by atlas; bar height is − log_10_(*p*), bars are colored by atlas, and red bars pass BH correction at 5% FDR within their peak set (genome-wide). The gene model (GENCODE v47lift37) is shown below.

**Fig S29.**
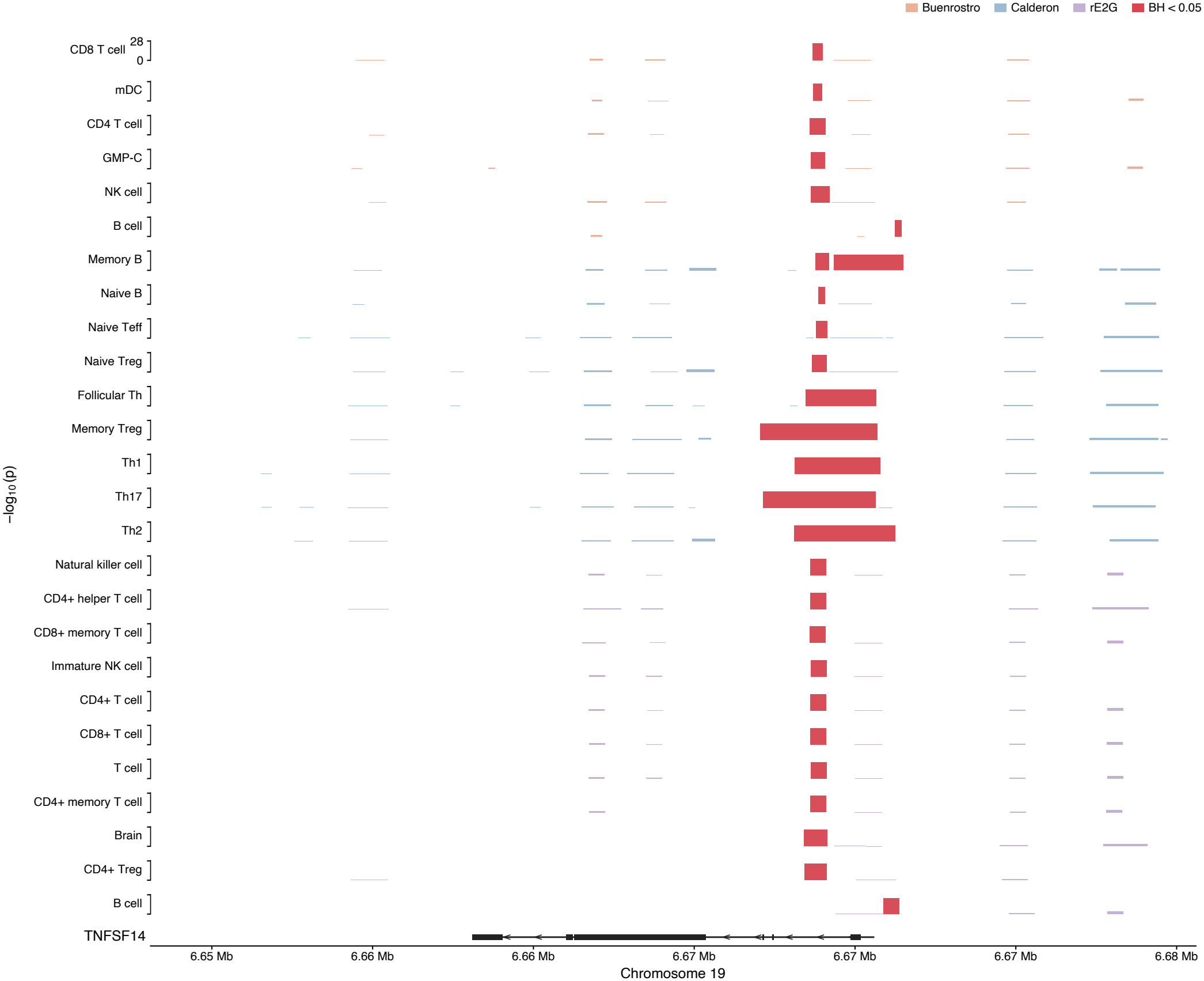
Locus-level THETA signal at *TNFSF14*. Browser view of peak-level THETA signal around *TNFSF14* (±10 kb) across the external peak sets. Tracks are the peak sets with a BH-significant peak in the window, ordered by atlas; bar height is − log_10_(*p*), bars are colored by atlas, and red bars pass BH correction at 5% FDR within their peak set (genome-wide). The gene model (GENCODE v47lift37) is shown below.

**Fig S30.**
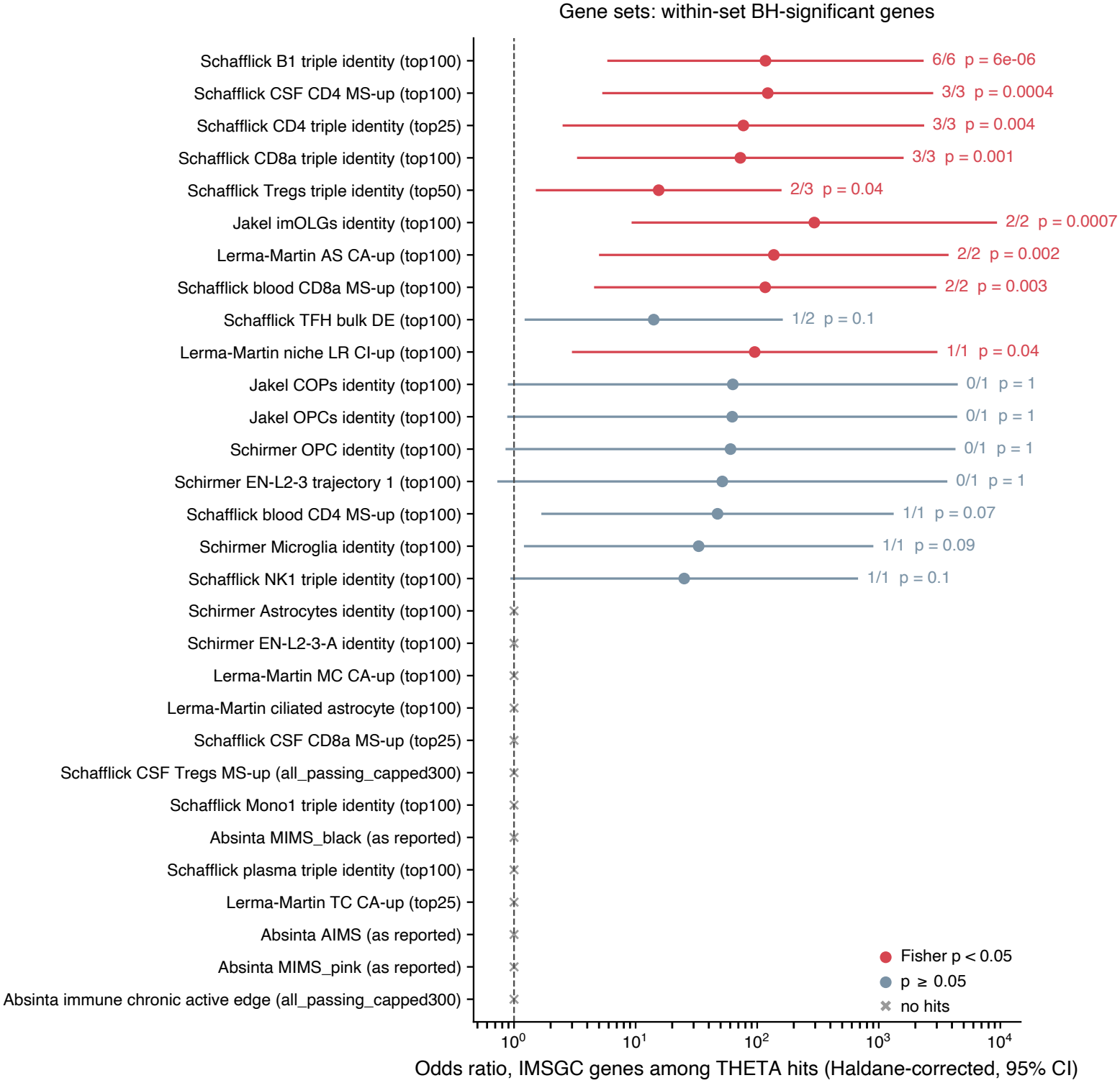
Enrichment of IMSGC-prioritized MS genes among THETA driver genes, by gene set. For each of the 30 gene sets of Fig. 4, within-set BH-significant genes are compared with the set’s other tested genes by one-sided Fisher exact test. Points are Haldane-corrected odds ratios (0.5 added to each cell) with Woolf 95% confidence intervals; labels give IMSGC genes among BH-significant genes and the Fisher *p*-value. Red: *p <* 0.05. Crosses: sets without BH-significant genes.

**Fig S31.**
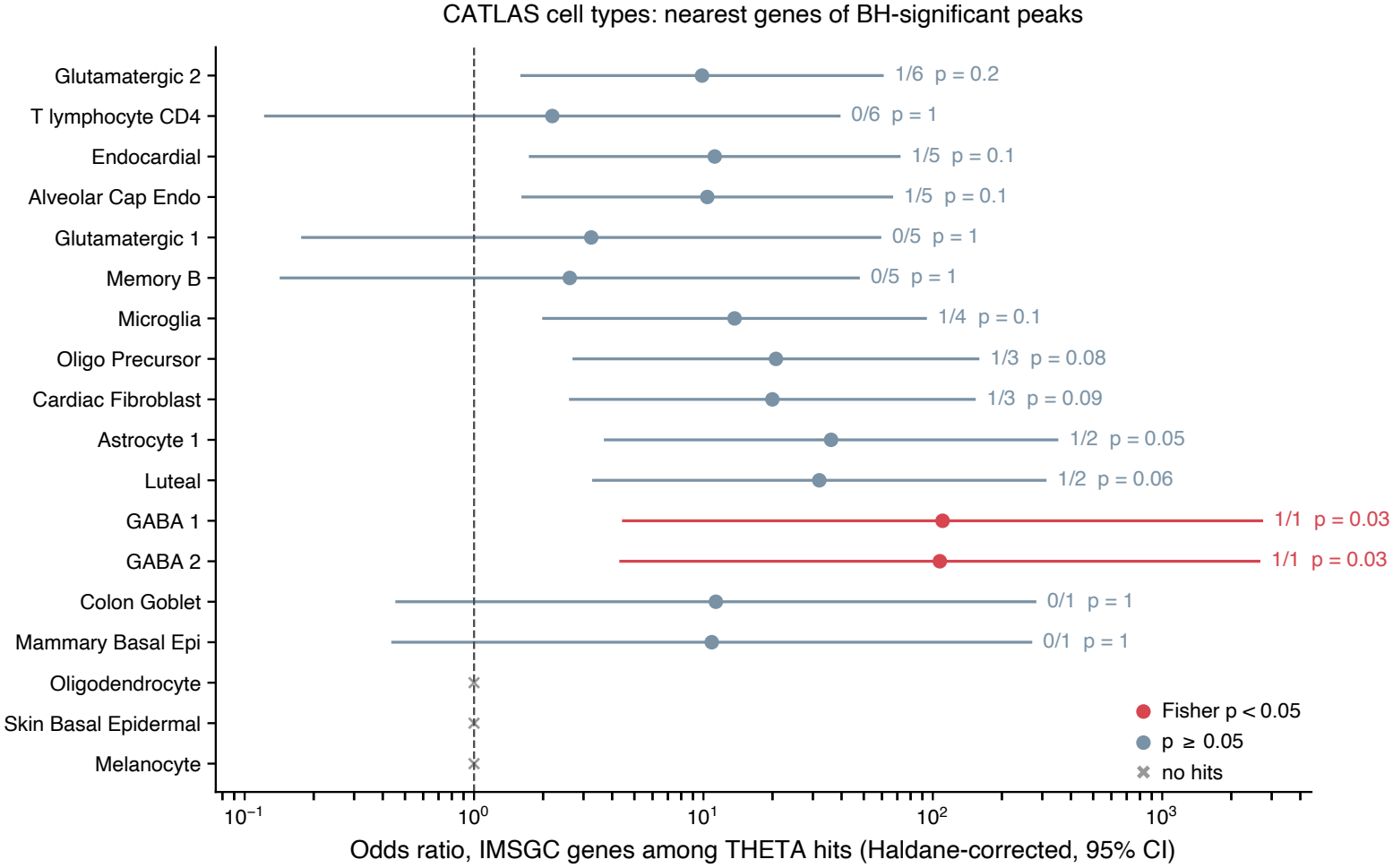
Enrichment of IMSGC-prioritized MS genes among nearest genes of BH-significant CATLAS peaks. For each of the 18 CATLAS cell types of Fig. 3a–b, the nearest protein-coding genes of BH-significant peaks are compared with those of the cell type’s other tested peaks; statistics and colors as in Supplementary Fig. S30. With 0–6 significant peaks per cell type, these tests have little power.

## References

1. Brendan K Bulik-Sullivan, et al. “LD Score regression distinguishes confounding from polygenicity in genome-wide association studies”. In: Nature genetics 47.3 (2015), pp. 291–295.

[2] Hilary K Finucane, et al. “Partitioning heritability by functional annotation using genome-wide association summary statistics”. In: Nature genetics 47.11 (2015), pp. 1228–1235.

[3] The Brainstorm Consortium et al. “Analysis of shared heritability in common disorders of the brain”. In: Science 360.6395 (2018), eaap8757. doi: 10.1126/science.aap8757. eprint: https://www.science.org/doi/pdf/10.1126/science.aap8757. url: https://www.science.org/doi/abs/10.1126/science.aap8757.

[4] James J. Lee, et al. “Gene discovery and polygenic prediction from a genome-wide association study of educational attainment in 1.1 million individuals”. In: Nature Genetics 50.8 (2018), pp. 1112–1121.

[5] Loic Yengo et al. “Meta-analysis of genome-wide association studies for height and body mass index in ∼700000 individuals of European ancestry”. In: Human Molecular Genetics 27.20 (Aug. 2018), pp. 3641–3649. issn: 0964-6906. doi: 10.1093/hmg/ddy271. eprint: https://academic.oup.com/hmg/article-pdf/27/20/3641/28540016/ddy271.pdf. url: https://doi.org/10.1093/hmg/ddy271.

[6] Anubha Mahajan, et al. “Fine-mapping type 2 diabetes loci to single-variant resolution using high-density imputation and islet-specific epigenome maps”. In: Nature Genetics 50.11 (2018), pp. 1505–1513.

[7] Krishna G. Aragam, et al. “Discovery and systematic characterization of risk variants and genes for coronary artery disease in over a million participants”. In: Nature Genetics 54.12 (2022), pp. 1803–1815.

[8] Katrina M de Lange, et al. “Genome-wide association study implicates immune activation of multiple integrin genes in inflammatory bowel disease”. In: Nature Genetics 49.2 (2017), pp. 256–261.

[9] Brian W. Kunkle, et al. “Genetic meta-analysis of diagnosed Alzheimer’s disease identifies new risk loci and implicates A*β*, tau, immunity and lipid processing”. In: Nature Genetics 51.3 (2019), pp. 414–430.

[10] Mengzhen Liu, et al. “Association studies of up to 1.2 million individuals yield new insights into the genetic etiology of tobacco and alcohol use”. In: Nature Genetics 51.2 (2019), pp. 237–244.

[11] Hilary K. Finucane et al. “Heritability enrichment of specifically expressed genes identifies disease-relevant tissues and cell types”. In: Nature Genetics 50.4 (2018), pp. 621–629. doi: 10.1038/s41588-018-0081-4. url: https://doi.org/10.1038/s41588-018-0081-4.

[12] Karthik A. Jagadeesh et al. “Identifying disease-critical cell types and cellular processes by integrating single-cell RNA-sequencing and human genetics”. In: Nature Genetics 54.10 (2022), pp. 1479–1492. doi: 10.1038/s41588-022-01187-9. url: https://doi.org/10.1038/s41588-022-01187-9.

[13] Katherine C Tashman, et al. “Significance testing for small annotations in stratified LD-Score regression”. In: medRxiv (2021), pp. 2021–03.

[14] Fei Xue and Bingxin Zhao. “High-dimensional statistical inference for linkage disequilibrium score regression and its cross-ancestry extensions”. In: The Annals of Statistics 53.5 (2025), pp. 1913–1937. doi: 10.1214/25-AOS2523. url: https://doi.org/10.1214/25-AOS2523.

[15] Jian Yang, et al. “Common SNPs explain a large proportion of the heritability for human height”. In: Nature Genetics 42.7 (2010), pp. 565–569.

[16] Jian Yang et al. “GCTA: A Tool for Genome-wide Complex Trait Analysis”. In: The American Journal of Human Genetics 88.1 (2011), pp. 76–82. issn: 0002-9297. doi: 10.1016/j.ajhg.2010.11.011. url: https://www.sciencedirect.com/science/article/pii/S0002929710005987.

[17] S.H. Lee et al. “Estimation of pleiotropy between complex diseases using single-nucleotide polymorphism-derived genomic relationships and restricted maximum likelihood”. In: Bioinformatics 28.19 (July 2012), pp. 2540–2542. issn: 1367-4803. doi: 10.1093/bioinformatics/bts474. eprint: https://academic.oup.com/bioinformatics/article-pdf/28/19/2540/48879715/bioinformatics_28_19_2540.pdf. url: https://doi.org/10.1093/bioinformatics/bts474.

[18] Huwenbo Shi, Gleb Kichaev, and Bogdan Pasaniuc. “Contrasting the genetic architecture of 30 complex traits from summary association data”. In: The American Journal of Human Genetics 99.1 (2016), pp. 139–153.

[19] Hui Li, Rahul Mazumder, and Xihong Lin. “Accurate and efficient estimation of local heritability using summary statistics and the linkage disequilibrium matrix”. In: Nature Communications 14.1 (2023), p. 7954.

[20] Valentina Iotchkova, et al. “GARFIELD classifies disease-relevant genomic features through integration of functional annotations with association signals”. In: Nature Genetics 51.2 (2019), pp. 343–353.

[21] Ellen M. Schmidt et al. “GREGOR: evaluating global enrichment of trait-associated variants in epigenomic features using a systematic, data-driven approach”. In: Bioinformatics 31.16 (Apr. 2015), pp. 2601–2606. issn: 1367-4803. doi: 10.1093/bioinformatics/btv201. eprint: https://academic.oup.com/bioinformatics/article-pdf/31/16/2601/49035173/bioinformatics_31_16_2601.pdf. url: https://doi.org/10.1093/bioinformatics/btv201.

[22] Joseph K. Pickrell. “Joint Analysis of Functional Genomic Data and Genome-wide Association Studies of 18 Human Traits”. In: The American Journal of Human Genetics 94.4 (2014), pp. 559–573.

[23] Gleb Kichaev et al. “Integrating Functional Data to Prioritize Causal Variants in Statistical Fine-Mapping Studies”. In: PLOS Genetics 10.10 (Oct. 2014), e1004722–.

[24] Xiaoquan Wen. “MOLECULAR QTL DISCOVERY INCORPORATING GENOMIC ANNOTATIONS USING BAYESIAN FALSE DISCOVERY RATE CONTROL”. In: The Annals of Applied Statistics 10.3 (2016), pp. 1619–1638. issn: 19326157. url: http://www.jstor.org/stable/43956895 (visited on 12/19/2025).

[25] Christiaan A. de Leeuw et al. “MAGMA: Generalized Gene-Set Analysis of GWAS Data”. In: PLOS Computational Biology 11.4 (Apr. 2015), pp. 1–19. doi: 10.1371/journal.pcbi.1004219. url: https://doi.org/10.1371/journal.pcbi.1004219.

[26] Zhongxue Chen. “Robust tests for combining p-values under arbitrary dependency structures”. In: Scientific Reports 12.1 (2022), p. 3158. doi: 10.1038/s41598-022-07094-7.

[27] Kai Zhang et al. “A single-cell atlas of chromatin accessibility in the human genome”. In: Cell 184.24 (2021), 5985–6001.e19. issn: 0092-8674. doi: 10.1016/j.cell.2021.10.024. url: https://www.sciencedirect.com/science/article/pii/S0092867421012794.

[28] International Multiple Sclerosis Genetics Consortium. “Multiple sclerosis genomic map implicates peripheral immune cells and microglia in susceptibility”. In: Science 365.6460 (2019), eaav7188.

[29] Krista D. DiSano, Francesca Gilli, and Andrew R. Pachner. “Memory B Cells in Multiple Sclerosis: Emerging Players in Disease Pathogenesis”. In: Frontiers in Immunology Volume 12–2021 (2021). issn: 1664-3224. doi: 10.3389/fimmu.2021.676686. url: https://www.frontiersin.org/journals/immunology/articles/10.3389/fimmu.2021.676686.

[30] Imane Boutitah-Benyaich et al. “Multiple sclerosis: molecular pathogenesis and therapeutic intervention”. In: Signal Transduction and Targeted Therapy 10.1 (2025), p. 324. doi: 10.1038/s41392-025-02415-4. url: https://doi.org/10.1038/s41392-025-02415-4.

[31] Félix Distéfano-Gagné, et al. “Roles and regulation of microglia activity in multiple sclerosis: insights from animal models”. In: Nature Reviews Neuroscience 24.7 (2023), pp. 397–415. doi: 10.1038/s41583-023-00709-6. url: https://doi.org/10.1038/s41583-023-00709-6.

[32] Zhili Zheng, et al. “Leveraging functional genomic annotations and genome coverage to improve polygenic prediction of complex traits within and between ancestries”. In: Nature Genetics 56.5 (2024), pp. 767–777.

[33] Diego Calderon, et al. “Landscape of stimulation-responsive chromatin across diverse human immune cells”. In: Nature Genetics 51.10 (2019), pp. 1494–1505.

[34] Jason D Buenrostro, et al. “Integrated single-cell analysis maps the continuous regulatory landscape of human hematopoietic differentiation”. In: Cell 173.6 (2018), pp. 1535–1548.

[35] Alexi Nott, et al. “Brain cell type–specific enhancer–promoter interactome maps and disease-risk association”. In: Science 366.6469 (2019), pp. 1134–1139.

[36] Andreas R. Gschwind, et al. “An encyclopedia of enhancer-gene regulatory interactions in the human genome”. In: bioRxiv (2023). doi: 10.1101/2023.11.09.563812. eprint: https://www.biorxiv.org/content/early/2023/11/13/2023.11.09.563812.full.pdf. url: https://www.biorxiv.org/content/early/2023/11/13/2023.11.09.563812.

[37] Steven Gazal, et al. “Combining SNP-to-gene linking strategies to identify disease genes and assess disease omnigenicity”. In: Nature Genetics 54.6 (2022), pp. 827–836.

[38] Masahiro Kanai et al. Insights from complex trait fine-mapping across diverse populations. Sept. 5, 2021. doi: 10.1101/2021.09.03.21262975. Pre-published.

[39] Carla Márquez-Luna, et al. “Incorporating functional priors improves polygenic prediction accuracy in UK Biobank and 23andMe data sets”. In: Nature Communications 12.1 (2021), p. 6052.

[40] George EP Box and David R Cox. “An analysis of transformations”. In: Journal of the Royal Statistical Society Series B: Statistical Methodology 26.2 (1964), pp. 211–243.

[41] Abien Fred Agarap. “Deep Learning using Rectified Linear Units (ReLU)”. In: CoRR abs/1803.08375 (2018). arXiv: 1803.08375. url: http://arxiv.org/abs/1803.08375.

[42] Conor Durkan, et al. “Neural spline flows”. In: Advances in neural information processing systems 32 (2019).

[43] George Papamakarios et al. “Normalizing flows for probabilistic modeling and inference”. In: Journal of Machine Learning Research 22.57 (2021), pp. 1–64.

[44] Yaowu Liu and Jun Xie. “Cauchy combination test: a powerful test with analytic *p*-value calculation under arbitrary dependency structures”. In: Journal of the American Statistical Association 115.529 (2020), pp. 393–402.

[45] David Schafflick, et al. “Integrated single cell analysis of blood and cerebrospinal fluid leukocytes in multiple sclerosis”. In: Nature Communications 11.1 (2020), p. 247.

[46] Sarah Jakel, et al. “Altered human oligodendrocyte heterogeneity in multiple sclerosis”. In: Nature 566.7745 (2019), pp. 543–547.

